# The architecture of plasma proteomic information about future disease

**DOI:** 10.64898/2026.12.10.26370161

**Authors:** Gaspard Kerner, Kangcheng Hou, Chaimaa Fadil, Reza Jabal, Patrick M. Gibbs, Xilin Jiang, Mark Daly, Alkes L. Price

## Abstract

Plasma proteins can predict disease years before diagnosis, improving clinical risk prediction. However, it remains unclear how much information about future disease the proteome carries, how many proteins carry it, to what extent other measurements capture the same information, and how far into the future the information persists. Here, we applied a variance-component framework to baseline plasma proteomic measurements from 31,082 UK Biobank participants to characterize proteomic information across 125 incident diseases over 10 years. First, proteomic variation explained 22±0.7% of the variance of incident disease liability (incident-case-weighted mean proteomic disease variance [PDV] ± s.e.) after adjusting for clinical covariates, including targeted medication use at baseline—larger than the variance explained by common SNPs. Second, disease-associated proteomic information was broadly distributed across proteins (mean 220±132 proteins required to recover half of PDV), such that adding full-proteome predictors to clinical predictors increased mean liability-scale prediction *r*² from 24±0.5% to 37±0.7%, an absolute increase of 13±0.4% (vs. 9.4±0.3% for published sparse predictors, restricting to 26 matched diseases); unlike polygenic risk scores, proteomic risk scores retained predictive information across diverse ancestries. Third, roughly half of mean PDV was explained by accounting for baseline disease history, metabolites, and treatment with any medication (whereas accounting for common SNPs had little effect). Fourth, mean PDV was similar for diseases diagnosed in 0-5 vs. 5-10 year intervals after baseline (23.6±1.1% vs. 22.2±1.1%), and cross-interval proteomic architectures were highly correlated (*r_P_*=0.93±0.04). Thus, baseline plasma proteomes capture substantial, broadly distributed, and unique information about future disease that persists over a decade, underscoring their potential for predicting future health.

## Introduction

Proteins are proximal effectors of human physiology, and their circulating levels reflect genetic regulation, environmental exposures and ongoing biological processes. Large-scale studies have shown that plasma proteins capture multiple dimensions of health and predict future diseases and mortality^1–9^. These findings raise fundamental questions about the architecture of disease-associated information in the circulating proteome: how much variation is captured; how broadly it is distributed across proteins; how much remains after accounting for genetics, disease history, metabolomics, and medication use; and how its magnitude and underlying effects vary across time to diagnosis.

First, how much disease-relevant information is captured by the circulating proteome? Published sparse proteomic predictors^7^ achieved an incident-case-weighted mean liability-scale prediction *r²* of 9.4% above that attained by clinical predictors (when evaluated across 26 matched diseases from this study), an important advance. However, although prediction metrics can be related to liability variance under specified assumptions, a fitted predictor’s performance does not by itself quantify the full disease-liability component associated with the measured proteome^10^. Variance-component methods provide an approach to estimating this component^11,12^. A related question is whether this disease information lies along the dominant axes of proteomic variation. Protein concentrations are highly correlated, with coordinated modules reflecting shared regulation and physiological processes^13^, and previous studies have characterized biological and technical determinants of this variation^14–18^. Yet, the axes explaining the most proteomic variation need not carry the most disease information. Estimating both the total disease-associated component and its distribution across proteomic axes distinguishes how much information the proteome contains from where that information lies.

Second, how broadly is this information distributed across proteins? Prospective studies have demonstrated the predictive value of compact protein signatures^9,19,20^, including signatures of as few as 5–20 proteins that improved prediction for subsets of incident diseases beyond clinical risk factors or polygenic scores^7^. Other studies have compared comprehensive proteomic profiles with selected subsets, showing that compact panels retain much of the predictive gain for some outcomes whereas additional proteins improve performance in others^4,21–23^, while pan-disease atlases have mapped shared and distinct associations across prevalent and incident diseases^9,24^. However, neither establish how concentrated the underlying disease-liability component is, because correlated proteins can recapitulate information distributed across broader processes. Answering this question could inform both biological interpretation and the value of full-proteome prediction.

Third, how distinct is proteomic disease information from what is captured by genetics, disease history, metabolomics, and medication use? Protein concentrations integrate genetic regulation, lifestyle and environmental exposures, whose contributions can interact^25–28,3,29,30^, and studies linking genetic risk to measured proteins have identified shared disease biology, trans-regulated networks and inherited influences extending beyond individual cis-pQTLs^31–37^; medication use represents another potentially important source of proteomic variation, as commonly prescribed drugs can alter circulating protein concentrations^38,23^. At the same time, substantial proteomic predictive information is not captured by the genetic predictors examined^39–41^, while direct prediction studies have demonstrated both overlapping and complementary contributions from proteins, polygenic scores, metabolites and clinical risk factors^16,23,42–44^. However, previous work has not established how much proteomic disease-liability information remains distinct from genetics, disease history, metabolomics and medication use when these sources are represented jointly on a common scale. Answering this question could clarify the added value and interpretation of proteomic information beyond established risk factors.

Fourth, does proteomic disease information persist across time to diagnosis? Proteins associated with disease many years before diagnosis may reflect different processes from those associated shortly before diagnosis, when changes caused by disease already underway may contribute to the associations through reverse causality. Existing studies have demonstrated long-range prediction and examined changes in protein associations and risk-score performance across diagnostic horizons^4,7,42,45–47^. A recent prospective cancer study additionally identified time-window-specific associations absent from analyses combining follow-up periods^48^. However, changes in predictive performance do not establish whether the total protein-associated disease-liability component declines with time to diagnosis or whether the same protein associations persist. Quantifying both could clarify whether proteomic disease information is concentrated near diagnosis, consistent with reverse causality from disease already underway, or remains detectable years earlier.

Here, we use baseline plasma proteomic measurements from 31,082 UK Biobank participants to answer these questions across 125 incident diseases. We quantify the proteomic disease variance, estimate its localization and recovery by sparse and full-proteome predictors, assess its attenuation after joint modeling with other modalities (genetics, baseline disease history, metabolites and medication use), and examine its magnitude and fitted effect architecture across time to diagnosis.

## Results

### Overview of methods: Defining proteomic components of incident disease liability

We sought to quantify two features of the relationship between baseline circulating protein levels and incident (future) disease. First, we asked how much variation in incident disease liability is associated with the baseline proteome, which we quantify using the liability-scale *proteomic disease variance* (PDV). Second, we asked how stable this protein-associated component is across different intervals of time to diagnosis, which we quantify using the *cross-interval proteomic correlation* (*r_P_*). We emphasize that these quantities describe disease information associated with measured protein levels of a specific set of proteins under the best fit to our model, and are not interpreted as causal effects. Complete details are provided in the **Methods** section.

For a given interval of time to diagnosis, we model the disease liability *L_n_* of individual *n* using the liability-threshold model^49^

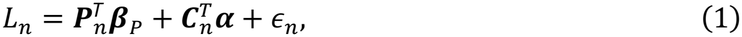

where ***P****_n_* denotes the vector of standardized baseline protein levels for individual *n* (residualized for fixed-effect covariates ***C****_n_*), ***β****_P_* denotes their best-fit effects on disease liability, ***C****_n_* is the covariate vector, ***α*** denotes the corresponding fixed effects^50–52^, and *ε_n_* is the residual liability. ***C****_n_* includes age, age², BMI, sex, smoking and alcohol status, blood-cell principal components and disease-specific indicators of treatment with targeted medications at baseline. Targeted-medication covariates represent selected treatment classes commonly prescribed for the disease under study. Incident disease occurs when the disease liability exceeds a disease-specific threshold *T* (**Fig. 1a**). Let ***Σ****_P_* denote the covariance matrix of these covariate-residualized protein levels. We define the liability-scale *proteomic disease variance* (PDV) as

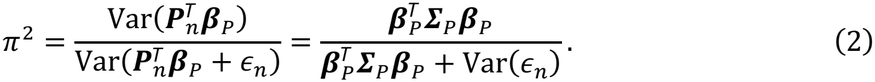

**Figure 1.**
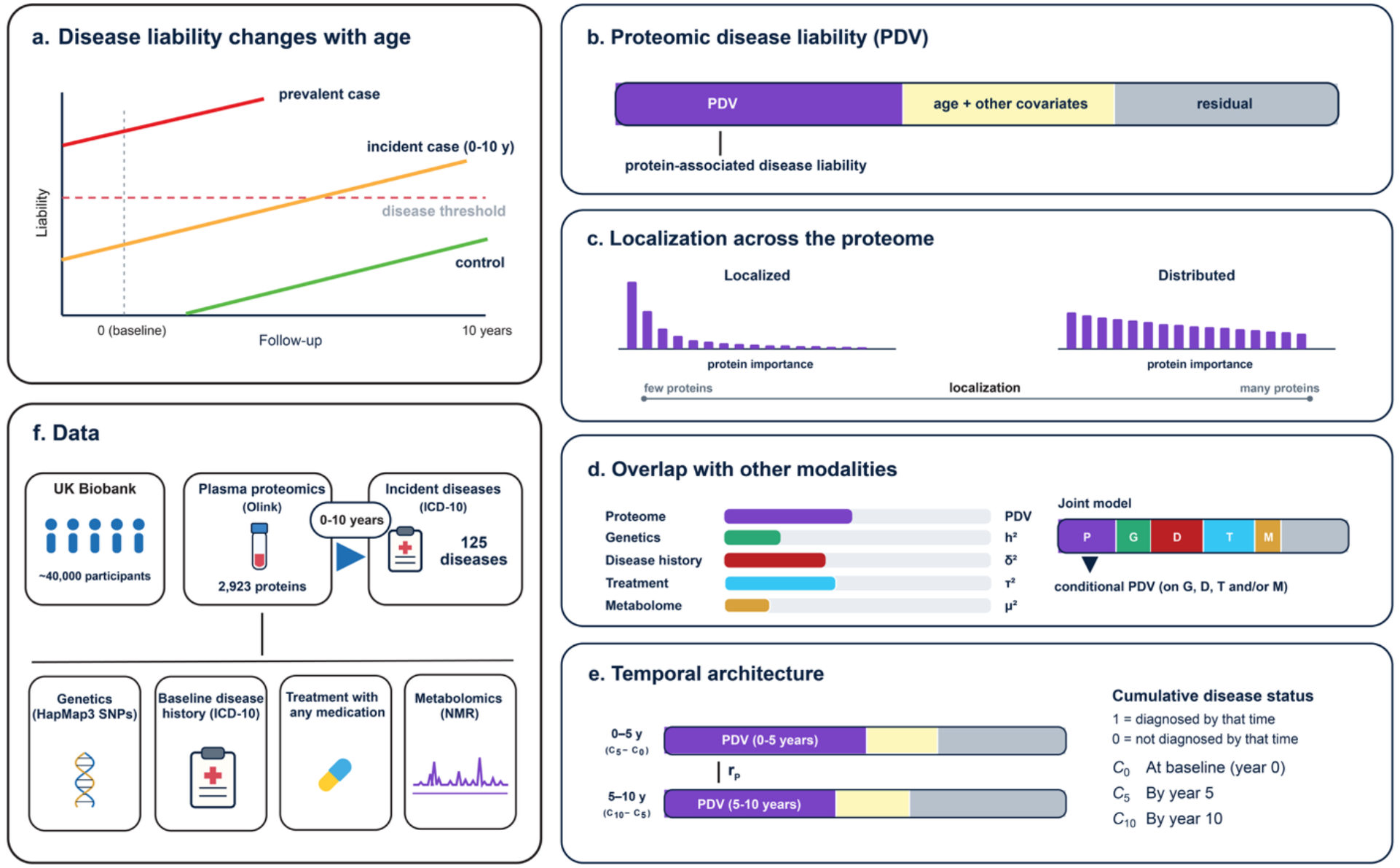
Study design and analytical framework. **a,** Conceptual representation of disease liability changing with age, distinguishing prevalent disease, incident disease during follow-up and controls. **b,** Protein-associated disease liability is quantified as the proteomic disease variance (PDV), alongside other measured factors including age, and residual liability. **c,** Proteomic disease information can be localized to a small number of proteins or distributed more broadly across the proteome. **d,** PDV is compared with disease variance associated with genetics (ℎ^2^), baseline disease history (*δ*^2^), treatment with any non-targeted medication (*τ*^2^) and metabolomics (*μ*^2^), and estimated jointly to quantify conditional PDV after accounting for overlap between modalities. **e,** Temporal analyses compare PDV across the 0–5- and 5–10-year intervals, estimate the correlation of proteomic components between intervals (*r_P_*), and characterize continuous changes in PDV with time to diagnosis. **f,** Analyses use baseline plasma proteomics from 31,082 unrelated UK Biobank participants, linked to genetic data, baseline ICD-10 disease history, medication use data and Nightingale NMR metabolomics, with incident ICD-10 diseases as prospective outcomes over up to 10 years of follow-up.

We distinguish total disease liability, which includes the fixed-effect covariate contribution, from residual liability, after accounting for those covariates. Here, PDV is defined on the residual liability scale since its denominator includes the protein-associated and remaining residual components, but excludes the fixed-effect covariate contribution. Thus, *π*^2^ (PDV) quantifies the proportion of residual liability variance associated with baseline proteomic variation after accounting for fixed-effect covariates. Although we define PDV using the variance of proteomic values (across individuals), an alternate definition using the variance of protein-disease effects (across proteins) is equivalent under strong assumptions^53–55^.

We use the same framework to define analogous liability-scale components for other modalities, i.e. distinct sources of participant-level information, including genetic variation^56^, baseline disease history^57^, baseline metabolomic variation^58^ and treatment with any additional medication at baseline^59^. The medication component excludes indicators already represented by the disease-specific targeted-medication covariates and therefore captures medication-associated information beyond those treatments; this information may reflect treatment for other conditions, incompletely recorded disease or overall morbidity, and may overlap with the baseline disease-history component. In single-modality models, we denote the corresponding liability-scale disease variance proportions by ℎ^2^, *δ*^2^, *μ*^2^ and *τ*^2^, respectively.

To examine how the proteomic component changes with time to diagnosis, we allow the best-fit protein effects to differ between different intervals of time to diagnosis. For interval *I*, we denote the protein-disease effect vector by ***β****_P_*_,*I*_ and the corresponding PDV by *π_I_*^2^. For two intervals *I* and *J*, the covariance across individuals between their protein-associated liability components is *Ω_P_*_,*IJ*_ = *Cov(P^T^_n_β_P,I_, P^T^_n_β_P,J_)* = *β^T^_P,I_∑_P_β_P,J_*. We define the *cross-interval proteomic correlation*, *r_P_*_,*IJ*_, by standardizing this covariance by the protein-associated variance in each interval:

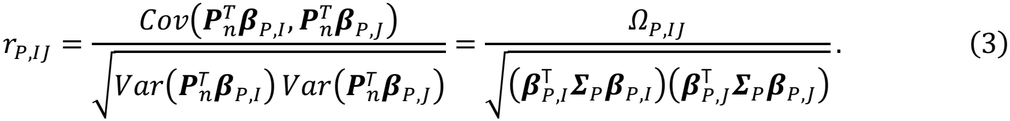

Thus, *π*^2^_I_ quantifies the proportion of residual liability variance associated with proteins within an interval, whereas *r_P_*_,*IJ*_ quantifies the correlation between protein-associated residual liability components across intervals. Although we define *r_P_*_,*IJ*_ using the correlation of proteomic values (across individuals), an alternate definition using the correlation of protein-disease effects (across proteins) is equivalent under strong assumptions^53–55^.

### Overview of methods: Estimating proteomic components of prospective disease liability

We estimated the quantities defined above using restricted maximum likelihood (REML)^56^. Variance components were estimated without constraining to the biologically plausible range (to enable unbiased estimates), while requiring the total covariance to remain positive definite^56^. For joint cross-modality analyses, we used a computationally efficient method-of-moments approach^60^, rather than multicomponent REML, to speed up computations. Protein, SNP and disease-history modalities were represented by similarity matrices; treatment with any additional medication and metabolites were represented by fixed-effect blocks. The resulting components were transformed to the liability scale. We used this framework to estimate the PDV, its distribution across proteins, its overlap with other data modalities, and its correlation across windows of time to diagnosis. As noted above, the quantities estimated pertain to measured protein levels of a specific set of proteins under the best fit to our model, and are not interpreted as causal effects. Complete details are provided in the **Methods** section. We have publicly released open-source software implementing these methods (**Code Availability**).

Let ***P*** denote the (standardized) *N* x *M* proteomic data matrix and ***K****_P_* = *PP^T^/M* denote the *N* x *N* proteomic similarity matrix, where *N* is the number of individuals and *M* is the number of measured proteins. We modeled the measured proteome as a single random component. For the 0-10-year analysis, disease status at baseline (*C*_0_) and incident disease status during follow-up (*C*_10_ − *C*_0_) were modeled jointly as two correlated phenotypes. For the incident disease phenotype, the model estimated observed-scale protein-associated and residual variances, denoted by *σ^2^_P,0−10_* and *σ^2^_ε,0−10_*, respectively. We estimated observed-scale PDV as

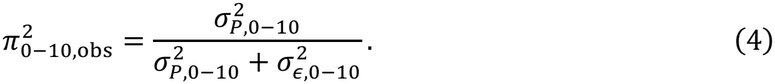

and transformed this quantity to its residual liability-scale counterpart using an incident disease-specific covariate-aware extension of the standard liability transformation^61^ (**Fig. 1b**). Our extension accounts for all fixed-effect covariates through their effects on disease thresholds and on the observed-scale variance remaining after covariate adjustment. Because ***K****_P_* has rank at most *M* (which is substantially smaller than *N* in our analyses), we fitted these models in the low-rank proteomic eigenspace^62^. This approach retains prevalent case, incident case and control individuals; we refer to this estimator of *π*^2^_0−10_ as *Bivariate REML*. We note that an analysis excluding individuals with prevalent disease (*Univariate REML excluding prevalent cases*) yields severely biased estimates (see below).

We quantified how broadly PDV was distributed across proteins (analogous to polygenicity of SNP-heritability^63–66^) and how much of PDV could be captured via proteomic prediction (analogous to how much of SNP-heritability can be captured by polygenic risk scores^67^) (**Fig. 1c**). Proteins were ranked by protein-disease effects estimated in training data using BLUP^56^, and proteomic localization was summarized by the statistic *P*_50_, the number of prioritized proteins required to capture 50% of full-proteome PDV in held-out test samples^66^. Separately, we performed proteomic prediction, constructing five-fold cross-validation predictors combining large-effect proteins as fixed effects with the remaining proteome as a random effect. The ratio of liability-scale prediction *r*^2^ (ref. ^68^) to PDV quantifies the proportion of the estimated proteomic component that can be captured by prediction. For protein-only prediction, we adjusted both scores and observed phenotypes for the primary covariates and expressed prediction *r*^2^ on the residual liability scale. Separately, we compared clinical predictors (the baseline covariates described above, excluding blood-cell PCs) alone with clinical predictors plus either protein score, reporting prediction *r*^2^ on the total liability scale to include the clinical contribution and enable comparisons with the baseline predictor.

We used the same variance-component framework to compare proteomic disease variance with the variance captured by other data modalities (**Fig. 1d**). We constructed analogous *N* x *N* similarity matrices using common genetic variation (1,189,522 common SNPs; ***K****_G_*) and baseline disease history (253–289 comorbid diseases, varying with target disease-specific exclusions of related diagnoses; ***K****_D_*), yielding liability-scale components ℎ^2^ and *δ*^2^, respectively. We additionally considered baseline metabolomic measurements (168 metabolites, represented by 27 principal components capturing 99% of metabolomic variation) and treatment with any additional medication at baseline (342-385 baseline medication indicators, excluding indicators corresponding to treatments already included in the disease-specific targeted-medication covariates), both modeled as blocks of fixed effects, yielding liability-scale components *μ*^2^ and *τ*^2^, respectively. For each modality, we first fitted a single-component model to estimate its marginal disease-associated variance and compared protein- and SNP-associated variance across 125 diseases. In the 14,833 participants with metabolomic measurements, we additionally fitted pairwise joint models combining proteins with each of the other four modalities, as well as a full model including all five modalities. These cross-modality analyses used a computationally efficient method-of-moments approach^60^, which closely agreed with REML estimates in single-modality models (see below).

Finally, for analyses across intervals of time to diagnosis we extended the bivariate model to jointly model disease status at baseline (*C*_0_), incident disease status during years 0-5 (*C*_5_ − *C*_0_), and incident disease status during years 5-10 (*C*_10_ − *C*_5_) as three correlated phenotypes (**Fig. 1e**). We refer to this three-phenotype model as *Trivariate REML*. These quantities were used to estimate the corresponding interval-specific PDVs (π^2^_0−5_ and π^2^_5−10_). The joint model also estimates the covariances between protein-associated components of disease statuses at baseline, 5 years and 10 years. From these, we obtain the covariance between the protein-associated components of the incident disease statuses of the two intervals (*Ω̂_P_*_,0–5,5–10_), allowing us to estimate

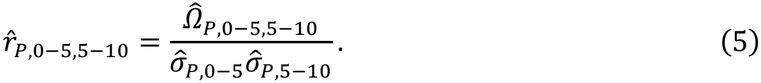

Liability-scale rescaling cancels in the correlation, but late cases are ascertained only among individuals who remain disease-free through the early interval. This ascertainment can distort the estimated correlation between the underlying proteomic liability components. We therefore applied an ascertainment-based correction to the fitted quantities to estimate *r_P_*, leaving the model fit and interval-specific PDVs unchanged. We call this correlation estimator *Trivariate REML with ascertainment bias correction*. Correlation estimates were not restricted to [−1,1], to avoid bias from imposing these bounds. We estimated the 0-10 year PDV (π^2^_5−10_) via the difference between disease status at year 10 vs. baseline; we refer to this estimator of π^2^_5−10_ as Trivariate REML.

We aggregated estimates across diseases by computing averages weighted by the number of incident cases. We computed standard errors by jackknifing across individuals, except as otherwise indicated (we did not consider a genomic block-jackknife^54^, as correlations between protein levels span the entire genome).

We analyzed 31,082 unrelated UK Biobank individuals with membership in the White British genetic cluster (field 22006) passing QC (**Fig. 1f**; **Supplementary Table 1**; **Data Availability**). Plasma protein levels were measured using the Olink platform^3^, yielding 2,923 proteins passing QC. Prevalent or incident disease status was assessed using three-character ICD-10 First Occurrence records. We analyzed 125 diseases with at least 82 incident cases during 0–10 years of follow-up (average of 685 incident cases), using a 183-day washout period, as in ref. ^7^, to reassign incident cases during the washout period as prevalent cases. We additionally analyzed common genetic variation from 1,189,522 HapMap3 SNPs^69^, baseline ICD-10 disease history for 253–289 comorbid diseases (varying with target disease-specific exclusions of related diagnoses, defined as those sharing a parent Phecode group^57,70^), Nightingale NMR metabolomic measurements for 168 metabolites^58^ (available for *N*=14,833 individuals) and 342–385 indicators of treatment with any additional medication (varying with disease-specific exclusions of treatments already represented by the targeted-medication covariates).

### Simulations validate estimation of proteomic disease variance and cross-interval correlation

We evaluated three estimators of PDV (Equation 2) (Univariate REML without prevalent cases, Bivariate REML, and Trivariate REML) and two estimators of cross-interval proteomic correlation *r_P_* (Equation 5) (Trivariate REML, Trivariate REML with ascertainment bias correction) in simulations with known PDV and *r_P_*. We used two steps to simulate protein levels, fixed-effect covariates for each individual (without loss of generality, we used age as the only covariate), and prevalent and incident disease phenotypes. First, we generated 30,000 individuals with simulated levels of 1,000 proteins (organized into 25 correlated modules) and baseline ages resembling those in UK Biobank. Second, we generated protein-associated and residual liabilities with prespecified variances and covariance structure, added a linear age effect, and applied a liability threshold to obtain disease status at baseline, 5 years and 10 years. PDV simulations used PDV values of 0, 0.05, 0.2, and 0.5, and baseline disease prevalences of 2%, 5%, or 10% (**Fig. 2a**). We additionally simulated a PDV value of 0.2 and a baseline disease prevalence of 5%, and varied the proportion of total liability explained by age from 1% to 40% (**Fig. 2b**). Cross-interval proteomic correlation simulations used a PDV value of 0.2 in each interval, baseline disease prevalence of 5%, incident disease probability of 5% in each interval among individuals who were disease-free at the beginning of the interval, and *r_P_* values of 0, 0.5, 0.8, 0.95, 0.99, or 1 (**Fig. 2c**). Additional parameter settings were also explored. Complete details of the simulation framework are provided in the **Methods** section.

**Fig. 2.**
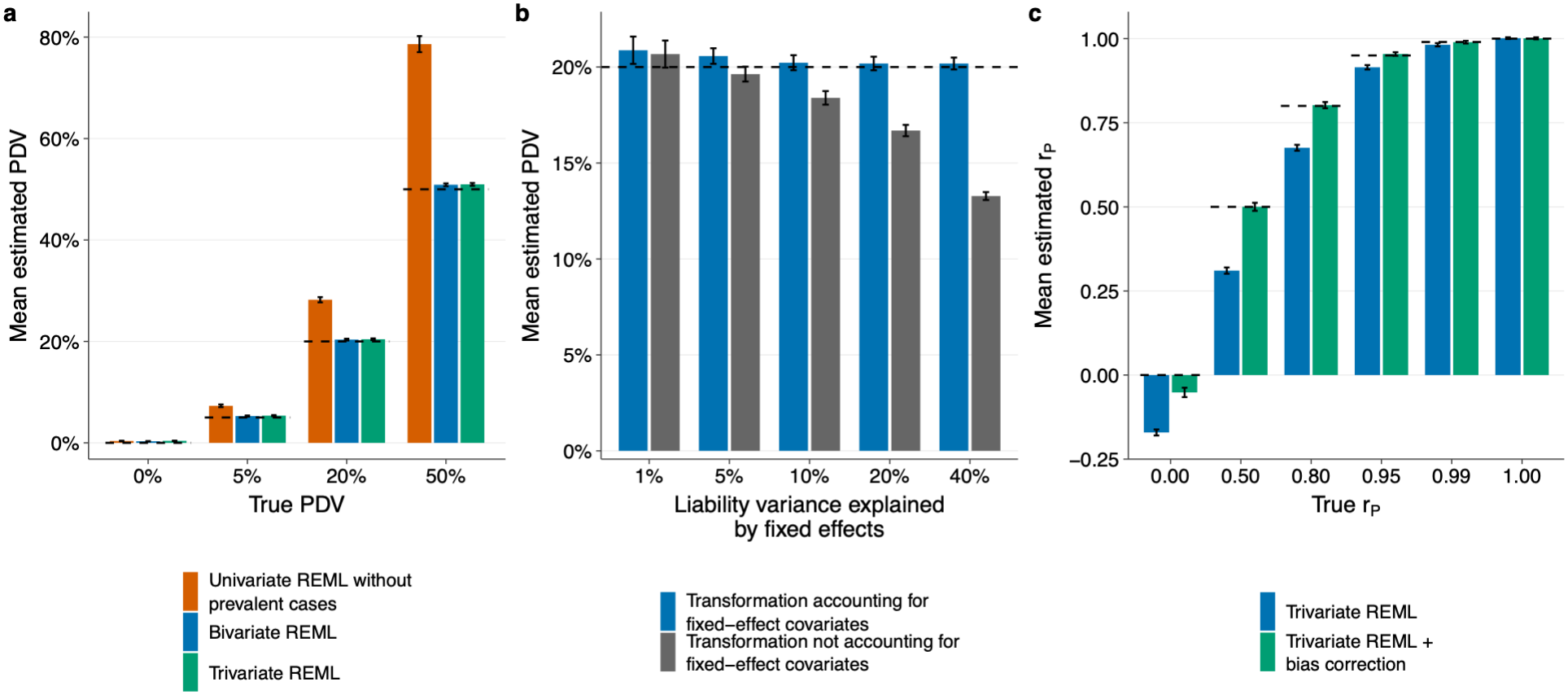
Simulation validation of proteomic disease variance and temporal proteomic correlation estimation. **a,** Recovery of known generating PDV under the age-linear disease-liability simulation. Bars show mean estimated 0–10-year liability-scale PDV for Univariate REML without prevalent cases (orange), Bivariate REML (blue), and Trivariate REML (green), pooling six simulation settings per generating PDV. Each setting contains 100 replicates. Dashed horizontal segments indicate generating PDV. **b,** Mean PDV estimates from the same Bivariate REML fits using the corrected age-aware (blue) or conventional age-unaware (gray) liability transformation. Generating PDV was 20%, and age explained 1%, 5%, 10%, 20%, or 40% of liability variance, with 100 replicates per setting. **c,** Recovery of generating cross-interval proteomic correlation, *r_P_*, between the 0–5- and 5–10-year protein-associated liability components, with generating PDV of 20% in both intervals. Bars show mean estimates from Trivariate REML (blue) and Trivariate REML with bias correction (green). In all panels, error bars show 95% Monte Carlo confidence intervals for the mean estimate. Numerical results are reported in **Supplementary Table 2**.

Results of estimating PDV are reported in **Fig. 2a** and **Supplementary Table 2**. Univariate REML without prevalent cases yielded upward biased estimates, because removing prevalent cases induces dependence between protein-associated and residual liabilities^50,52^ (which are independent in the complete set of individuals; **Supplementary Fig. 1**). On the other hand, Bivariate and Trivariate REML produced approximately unbiased estimates. We assessed analytical REML standard errors rather than participant-jackknife standard errors due to the high computational cost of performing many simulation iterates, and determined that they were approximately well-calibrated for Bivariate and Trivariate REML (**Supplementary Fig. 1**). An empirical comparison of analytical REML and participant-jackknife standard errors in real data is provided below. Results at other parameter settings produced similar findings (**Supplementary Fig. 1**).

We additionally compared transformations from the observed scale to the liability scale that either accounted or did not account for fixed-effect covariates. Liability-scale estimates based on a transformation that did not account for fixed-effect covariates became increasingly downward biased as the variance explained by fixed effects increased, whereas estimates based on a transformation that accounted for fixed-effect covariates remained close to the true PDV (**Fig. 2b** and **Supplementary Table 2**).

Results of estimating *r_P_* are reported in **Fig. 2c** and **Supplementary Table 2**. Uncorrected Trivariate REML underestimated the true *r_P_* because late cases were ascertained only among individuals who remained disease-free through the early interval. We therefore applied an ascertainment bias correction that uses fitted disease probabilities to account for how early liability affects who can become a late case (**Methods**). Corrected estimates closely recovered true *r_P_* between 0.5 and 1, although some bias remained at *r_P_* = 0. Analytical REML standard errors were approximately well-calibrated (**Supplementary Figure 1**). Results at other parameter settings produced similar findings (**Supplementary Figure 1**).

We conclude that, unlike Univariate REML after exclusion of prevalent cases, Bivariate REML and Trivariate REML provide approximately unbiased estimates of PDV, and Trivariate REML with ascertainment bias correction provides approximately unbiased estimates of cross-interval proteomic correlation for values greater than 0.

### Proteomic variation explains a substantial proportion of incident disease liability

We sought to assess the magnitude of PDV and its distribution across proteomic axes using baseline measurements of 2,923 circulating proteins in 31,082 participants. We analyzed 125 three-character ICD-10 diseases (**Methods** and **Supplementary Table 1**). Running times of all primary analyses are reported in **Supplementary Table 3**.

We first assessed how much of prospective disease liability was explained by baseline variation in the circulating proteome, using the full measured proteome as a single variance component (**Fig. 3a** and **Supplementary Table 2**). Across 125 diseases, the incident-case-weighted mean PDV was 22±0.7% (± s.e.). PDV estimates varied widely across diseases, from 0.1% to 119%, with the largest estimates for hypothyroidism (119±24%; estimates were unconstrained to avoid boundary-induced bias and can thus exceed 100%) and type 2 diabetes (88±7.4%). The exceptionally high PDV for hypothyroidism was consistent with its clinical definition, which relies directly on circulating TSH levels^71^. The high PDV for type 2 diabetes was also consistent with previous evidence that circulating protein profiles strongly capture future diabetes risk, with proteomic predictors outperforming HbA1c and polygenic risk scores^42^. Other diseases illustrated a different architecture. For example, PDV was only 1.8±3.8% for glaucoma and 9.2±7.9% for Parkinson’s disease, despite substantially higher liability-scale SNP-heritability estimates of 26±1% and 22%±2%, respectively, reported in previous studies^72,73^. Thus, a single baseline measurement of the circulating proteome captured a substantial component of incident disease liability that varied widely across diseases. The incident-case-weighted standard deviation of disease-level PDV estimates was 19.8%, decreasing to 18.8% after correcting for noise in estimates based on jackknife s.e.

**Fig. 3.**
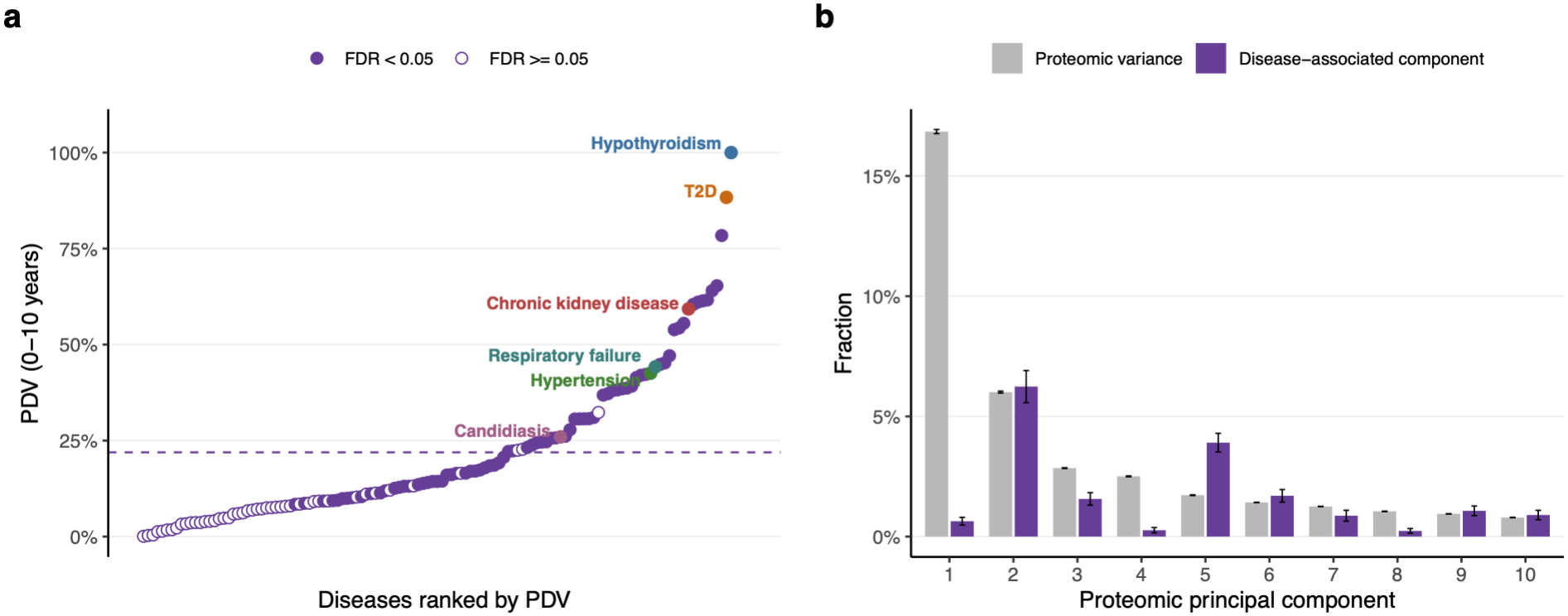
Proteomic disease liability is substantial but poorly aligned with dominant axes of proteomic variation. **a,** Liability-scale proteomic disease variance (PDV) over 0–10 years across 125 diseases, ranked by estimated PDV. The dashed line indicates the incident-case-weighted mean. Filled points indicate PDV significantly greater than zero after FDR correction. Six reference diseases are labeled directly. Estimates are clipped to 0-100% for visualization purposes. 0 diseases had estimates significantly outside the plausible 0-100% range. **b,** Fraction of total proteomic variance (gray) and of the protein-associated disease component (purple) attributable to each of PPC1–PPC10. Error bars show ±1 participant-jackknife s.e.. Numerical results are reported in **Supplementary Table 2**.

We next assessed whether disease-associated information was concentrated along the major axes of proteomic variation. The top 10 PPCs explained 35±0.1% of total proteomic variance but only 17±0.9% of PDV, with PPC1 alone explaining 17±0.1% and 0.6±0.2%, respectively (**Fig. 3b**, **Supplementary Fig. 2-3** and **Supplementary Table 2**). PPC1 correlated most strongly with platelet count, and its high-loading proteins were predominantly cytoplasmic and predicted to be non-secreted. Analysis of published UKB-PPP pQTL credible sets^3^ identified 25 hubs associated with more than 100 proteins each; 11 overlapped 98–332 of the 343 highest-loading PPC1 proteins (accounting for half its squared loading), with over 98% of effects aligned within each hub. However, their effects on proteins were weakly correlated after removing the PPC1 component (median pairwise Spearman *ρ*=0.11). These findings suggest that PPC1 combines several influences on blood-cell protein abundance or release into plasma, potentially reflecting circulating biology, sample processing, or both, although measured laboratory factors—including shipment plate, well position, processing dates and collection-to-assay interval—uniquely explained only 4.2% of PPC1 variation.

We performed 4 secondary analyses to assess the sensitivity of PDV estimates to statistical modeling and inference choices (**Supplementary Fig. 4** and **Supplementary Table 2**). First, we repeated our analyses while excluding prevalent cases. We determined that the incident-case-weighted mean PDV estimate increased from 22% to 30% (*p*<10⁻^12^ for difference), consistent with simulations (**Fig. 2a**) and emphasizing the importance of retaining prevalent cases. Second, we replaced our transformations from the observed scale to the liability scale with transformations that did not account for fixed-effect covariates (or accounted for age alone), while retaining the same fixed-effect covariates in the REML model. We determined that the incident-case-weighted mean PDV estimate decreased from 22% to 17% when not accounting for fixed-effect covariates (or 22% to 18% when accounting for age alone) (jackknife *p*<10⁻^12^ for both differences), consistent with simulation results (**Fig. 2b**) and emphasizing the importance of transformations accounting for fixed-effect covariates. Third, we assessed the effect of constraining the fitted covariance components to be positive semidefinite, in addition to requiring the total fitted covariance matrix to remain positive definite, and observed essentially no change in mean PDV (21.937% vs. 21.935%, *p*=0.9 for difference). Fourth, we compared analytical REML vs. participant-jackknife standard errors. Across diseases, the median ratio of jackknife to analytical REML s.e. was 1.37; for the incident-case-weighted mean PDV, the analytical REML s.e. (computed assuming independence across diseases) was 0.5%, compared with 0.7% using the participant jackknife. These results indicate that analytical REML standard errors can be anti-conservative, supporting our primary use of participant-jackknife standard errors.

We performed 4 secondary analyses to investigate how covariate adjustment and additional clinical and environmental measurements impact proteomic information about disease (**Supplementary Fig. 5** and **Supplementary Table 2**). First, we varied the set of covariates used to adjust both protein levels and observed phenotypes (and used the corresponding liability transformation). Mean PDV was 27.24% without covariate adjustment, 22.05% using non-medication covariates, and 21.94% using the default set of covariates (including both medication and non-medication covariates). For obesity, PDV decreased from 41% to 14% after adjustment for the non-medication covariates, a pattern consistent with the inclusion of BMI. For type 2 diabetes, PDV decreased from 93% using non-medication covariates to 88% after targeted-medication adjustment, consistent with baseline metformin use among some participants whose diabetes was first recorded during follow-up. Adjustment for targeted medication use had little effect on mean PDV but substantially altered some leading protein associations (e.g. GDF15 and metformin use in type 2 diabetes; see below). Second, we quantified the contribution of the primary fixed-effect covariates to total disease liability, and estimated that these covariates accounted for an incident-case-weighted mean of 15% of total liability variance across 122 diseases (excluding three diseases for which covariates perfectly separated diagnostic categories, preventing reliable estimation of their liability contribution). Third, we assessed overlap with measured environmental and lifestyle factors by adding nine covariates covering physical activity, deprivation, television viewing, napping, sleeplessness, wheat avoidance, dietary patterns, alcohol consumption frequency and air pollution^74^. Across the same 122 diseases, expanding the covariate set increased their estimated contribution to total liability from 15.0% to 15.9%, while the protein-associated component decreased from 16.6% to 15.6% of total liability. Fourth, we assessed whether proteomic disease information extended beyond established baseline clinical biomarkers. Among participants with measured biomarkers, adding HbA1c to the primary covariates reduced the protein-associated component for type 2 diabetes from 55±4.2% to 26±2.7% of total liability (*N*=29,729). For chronic kidney disease, adding creatinine-based eGFR reduced the corresponding component from 48±5.4% to 38±6.0% (*N*=29,645). Thus, established clinical biomarkers captured part, but not all, of the proteomic information associated with these diseases.

Finally, we performed 2 secondary analyses to assess the sensitivity of PDV estimates to cohort selection and the number of measured proteins (**Supplementary Fig. 6** and **Supplementary Table 2**). First, we assessed sensitivity to the ten-year survival requirement by including 1,278 participants who survived five years but died during years 5–10. Mean 0–5-year PDV increased from 23.3±1.0% to 25.2±1.0% (paired difference *p*=3.8×10^-4^), possibly reflecting greater baseline morbidity captured by proteins among participants who subsequently died; we restricted to ten-year survivors in the primary analyses to compare follow-up intervals within the same cohort. Second, we evaluated five random panels each containing 1,500, 2,000 or 2,500 proteins and determined that PDV estimates increased with panel size, suggesting that measuring additional proteins beyond the 2,923 included in our study could further increase the proportion of disease liability captured by the circulating proteome.

We conclude that baseline proteomic variation captures substantial, disease-dependent information about incident disease that lies largely beyond the dominant axis of proteomic variation. This information overlaps with clinical risk factors and disease-specific biomarkers but remains substantial after covariate adjustment.

### Proteomic disease variance is broadly distributed across proteins

We sought to quantify the polygenicity of proteomic architectures of each incident disease, defining *P*_50_ as the minimum number of proteins explaining 50% of the full PDV^66^. We estimated *P*_50_ by greedily selecting top proteins ranked by BLUP effects^75^ and estimating the variance they explain in held-out five-fold cross-validation samples, using interpolation to limit the number of computations; simulations show that this estimation procedure produces a robust upper bound (**Methods**; **Supplementary Fig. 7**). We note that *P*_50_ measures localization of disease-associated information rather than the number of causal proteins, which could be much smaller than *P*_50_ (if protein-disease associations are not causal) or much larger than *P*_50_ (if unequal effects and/or correlations between proteins limit the value of *P*_50_).

Across the 125 diseases, the incident-case-weighted mean *P*_50_ estimate was 220±132 (7.5% of the 2,923 measured proteins; ± denotes bootstrap s.e.; **Methods**), with a median of 170±35 proteins and substantial heterogeneity across diseases (**Fig. 4a** and **Supplementary Table 2**); for example, *P*_50_ estimates ranged from 3.6±0.9 for hypothyroidism (whole clinical definition relies directly on circulating TSH levels; see above), to 112±161 for hypertension and 212±93 for type 2 diabetes, to 659±657 for respiratory failure. *P*_50_ was not significantly correlated to the magnitude of PDV (Pearson *r*=0.02, p=0.8; **Supplementary Fig. 7**). Thus, proteomic architectures are often highly polygenic.

**Fig. 4.**
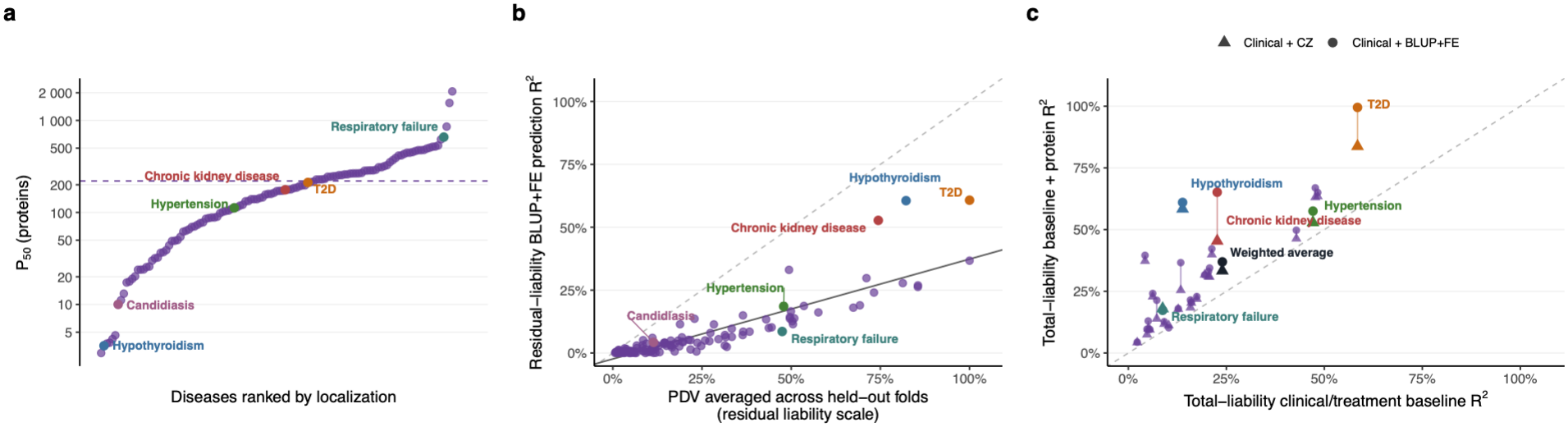
Incident disease information is broadly distributed across proteins and best predicted by full-proteome models. **a,** Diseases ranked by estimated *P*_50_. The dashed line indicates the incident-case-weighted mean across 125 diseases. **b,** Liability-scale BLUP+FE prediction *r*^2^ versus PDV averaged across held-out folds. Both quantities are expressed on the residual liability scale. Estimates are clipped to 0-100% for visualization purposes. 0 diseases had estimates significantly outside the plausible 0-100% range. **c,** Total liability-scale prediction *r²* for clinical predictors alone (x-axis) and after adding published sparse proteomic scores^7^ (triangles) or full-proteome BLUP+FE scores (circles), across 26 matched diseases (**Methods**). Black data points denote incident-case-weighted means. Six reference diseases are labeled directly. Numerical results are reported in **Supplementary Table 2**.

Across the 125 diseases, 41 had the same protein ranked first in all five folds. Many pairs had interpretable links to disease biology or tissue injury (**Supplementary Table 4**). Examples included protein S (PROS1) for venous thrombosis and sclerostin (SOST) for osteoporosis, consistent with human genetic evidence implicating these pathways^76–78^; HAVCR1/KIM-1 for chronic kidney disease, consistent with its established role as a kidney-injury marker and experimental evidence that sustained renal expression promotes fibrosis in mice^79,80^; and NT-proBNP for six cardiac diagnoses, consistent with its role as a marker of cardiac stress^81^. Other associations could reflect secondary treatment, medications prescribed for accompanying conditions, or incompletely captured treatment exposure; examples include associations of CHGA and gastrin with candidiasis, iron-deficiency anaemia and shoulder lesions, which could reflect proton-pump inhibitor use for accompanying gastrointestinal conditions or gastroprotection.

We performed a secondary analysis in which we examined how omitting targeted-medication adjustment affected protein rankings and the apparent concentration of disease-associated information (**Supplementary Fig. 8**). For type 2 diabetes, GDF15 became the unanimous leading protein, compared with ranks 352–803 in the primary analysis, consistent with its established increase following metformin treatment^82^, and baseline metformin use among 195 participants (19% of 1,040 incident cases) whose diabetes was first recorded during follow-up (**Supplementary Table 1**). Correspondingly, *P*_50_ was 56±15 without adjustment versus 212±93 in the primary analysis, suggesting that treatment-associated signals can make an otherwise broadly distributed architecture appear concentrated in relatively few proteins. Hypertension showed a similar, although imprecisely estimated, change in *P*_50_ (51±86 versus 112±161); ACE became its unanimous leader without adjustment, compared with ranks 907–2,600 in the primary analysis, consistent with potential treatment effects among 912 participants (22% of 4,242 incident cases) who used ACE inhibitors at baseline and whose hypertension was first recorded during follow-up (**Supplementary Table 1**). Complementary sensitivity analyses showed that targeted-medication adjustment reduced the GDF15-T2D liability contribution from 12±1.3% to 4.4±0.8% and the ACE–hypertension contribution from 0.6±0.3% to 0.1±0.1%. GDF15 has previously been selected in multi-omic predictors of incident type 2 diabetes^16^ and associated with incident diabetes in large-scale proteomic studies^42^, but its marked attenuation after targeted-medication adjustment here highlights the importance of considering treatment-associated information when interpreting these results. Diseases unanimously led by CHGA or gastrin increased from three to ten without adjustment, consistent with their responses to proton-pump inhibitors^83,84^. Thus, medication-associated information can dominate protein rankings, although these comparisons do not distinguish treatment effects from underlying morbidity.

We performed one additional secondary analysis in which we assessed whether estimates of *P*_50_ could be improved by greedily selecting top proteins ranked by some method other than BLUP (**Supplementary Fig. 9**). We determined that this was not the case.

We conclude that proteomic disease information is often broadly distributed across proteins; however, omitting adjustment for targeted medication use can make this information appear concentrated in a few treatment-responsive proteins, obscuring the broader proteomic architecture.

### Full-proteome predictors improve disease prediction across genetic and ancestry backgrounds

Given recent studies showing that sparse proteomic predictors containing relatively few proteins can attain substantial accuracy in predicting incident disease^7,9,42,85^, we sought to assess whether proteomic architectures are sufficiently polygenic to favor full-proteome predictors. We assessed how much of the PDV could be predicted from protein measurements at baseline using BLUP prediction with fixed effects for proteins of large effect (BLUP+FE)^75,86^, aiming to capture both polygenic and sparse effects, compared to other predictors (**Methods**). We used five-fold cross-validation within the UKB-PPP cohort (as in ref. ^7^), with the caveat that within-cohort prediction accuracy may be inflated due to confounding effects^87^. In protein-only prediction analyses, we used PDV estimates obtained by averaging respective estimates from five held-out folds (fold-wise PDV). Fold-wise and full-sample PDV estimates were highly correlated across diseases (Pearson *r* = 0.93), although can differ substantially for some diseases (**Supplementary Table 5**). Finally, while protein-only prediction accuracy and PDV are reported on the residual liability scale, predictions that include clinical predictors are reported on the total liability scale to quantify their combined predictive value (see *Overview of methods*).

Across 125 diseases, the incident-case-weighted mean liability-scale prediction *r*^2^ (ref. ^68^) was 7.6±0.2%, corresponding to 33±1.0% of the fold-wise weighted mean PDV (calculated as the ratio of the incident-case-weighted means); as expected, the prediction *r*^2^ and fold-wise PDV were highly correlated across diseases (Pearson *r*=0.9, p<10^-12^) (**Fig. 4b** and **Supplementary Table 2**). The gap between prediction *r*^2^ and PDV implies that proteomic architectures are sufficiently polygenic that larger training sample sizes are needed to maximize prediction accuracy (analogous to GWAS-based polygenic risk scores^88^); the prediction recovery ratio (*r*^2^/PDV) was not significantly associated with *P*_50_ (Spearman *ρ*=−0.1, *p*=0.2) but was positively associated with fold-calibrated PDV (Spearman *ρ*=0.4, *p*=2.5×10⁻⁵). For example, for hypothyroidism, a sparse disease (*P*_50_= 3.6±0.9), prediction *r*^2^ was 61±8.2%, close to the (fold-wise) PDV of 82±9.1%. On the other hand, for respiratory failure, a polygenic disease (*P*_50_= 659±657), prediction *r²* was 8.6±2.4%, well below the fold-wise PDV of 48±17%.

We compared BLUP+FE with a published sparse predictor containing up to 20 proteins^7^ (CZ), using the published protein weights (**Methods**). Following ref. ^7^, we incorporated the same clinical predictors (age, age^2^, sex, BMI, smoking, alcohol status and disease-specific targeted-medication indicators) into both models within each training fold (**Methods**). Across 26 matched diseases, the incident-case-weighted mean liability-scale prediction *r*² was 37±0.7% for clinical + BLUP+FE vs. 33±0.6% for clinical + CZ with published weights, compared with 24±0.5% for clinical/treatment predictors alone (**Fig. 4c** and **Supplementary Table 2**). Clinical + BLUP+FE attained higher accuracy than clinical + CZ for 23/26 diseases (9/23 increases and 0/3 decreases were statistically significant at FDR<5%). Adding BLUP+FE or CZ increased weighted mean *r*² by 13±0.4% and 9.4±0.3% vs. clinical, respectively (paired *p*<10^-12^ for the difference in gains); the 13±0.4% increase for BLUP+FE was smaller than the incident-case-weighted mean protein-only liability-scale prediction *r*^2^ (without considering clinical predictors) of 17% for the 26 matched diseases. We additionally evaluated a fixed-effect-only predictor that selected 0–20 top-ranked proteins by inner cross-validation; combined with clinical predictors, it achieved liability-scale prediction *r*² of 31.5±0.6%. Re-estimating weights for the CZ-selected proteins using ridge regression with inner cross-validation yielded 32.5±0.6%, compared with 33.3±0.6% using published weights (paired difference *p*=1.5×10⁻¹¹; **Supplementary Table 2**), potentially reflecting additional uncertainty from estimating individual protein weights. Both approaches remained less accurate than clinical + BLUP+FE, further supporting the advantage of full-proteome prediction over the sparse models evaluated.

We also compared BLUP+FE with conventional BLUP. Across 125 diseases, the incident-case-weighted mean liability-scale *r²* was 7.6±0.2% for BLUP+FE versus 6.8±0.2% for BLUP (**Supplementary Fig. 10** and **Supplementary Table 2**). BLUP+FE attained higher accuracy for 41 diseases and lower accuracy for 72 diseases, with exact ties for the remaining 12; 12/41 increases and 4/72 decreases were significant at FDR<5%.

We further combined BLUP+FE or CZ scores with external PRS for five diseases, using PRS whose discovery GWAS excluded UK Biobank^89–91^ (**Supplementary Fig. 11** and **Supplementary Table 2**). We first evaluated prediction beyond the primary covariates by residualizing both held-out scores and incident disease status for those covariates; the incident-case-weighted mean liability-scale prediction *r²* was 19±1.4% for PRS + BLUP+FE vs. 12±1.0% for PRS + CZ (paired difference, 6.4±1.2%; *p*=4.6×10^-8^), compared with 1.0±0.2% for PRS alone. Thus, full-proteome prediction retained its advantage over sparse prediction and provided information complementary to PRS. Across the same five diseases, adding BLUP+FE or CZ to both clinical/treatment predictors and external PRS increased the incident-case-weighted mean liability-scale prediction *r*² from 42±1.6% to 53±1.7% or 49±1.7%, respectively (paired BLUP+FE vs. CZ difference: 3.6±0.7 %; *p*=4.0×10^-8^).

We assessed transferability across populations by applying White British-trained BLUP+FE predictors to non-British European (*N*=3,852), South Asian (*N*=568) and African (*N*=955) participants, following the population definitions of ref. ^92^ (**Supplementary Fig. 12** and **Supplementary Table 2**). Across 19 diseases with at least 20 incident cases in each population, the incident-case-weighted mean liability-scale *r²* was 11.1±0.5% in White British participants vs. 11.4±1.4%, 10.5±3.0% and 11.3±3.1% in the three target populations, respectively, using identical disease weights and disease-specific White British liability transformations (*p*>0.05 for each difference). These results indicate that the predictors retained disease-associated information across populations.

We performed two secondary analyses (**Supplementary Fig. 10** and **Supplementary Table 2**). First, we repeated the comparison without adjustment for disease-specific medication use. Across the same 26 diseases, the incident-case-weighted mean liability-scale prediction *r*² increased from 18±0.5% for clinical predictors alone to 30±0.7% for CZ and 35±0.8% for BLUP+FE. Second, we assessed how prediction accuracy changed with training sample size by repeating the analyses at 50% and 75% of the original training sample size while retaining the same held-out participants. Across the same 26 diseases, mean total-liability-scale prediction *r*² for clinical + BLUP+FE increased from 34.0±0.7% at 50% of the original training sample size to 35.7±0.7% at 75% and 36.9±0.7% at full training sample size, suggesting that prediction accuracy is not saturated at the available training sample size. Also, doubling the training sample increased mean prediction *r²* by 2.9% for clinical + BLUP+FE, compared with 0.7% for clinical + CZ, suggesting that larger training cohorts may further widen the advantage of full-proteome prediction.

We conclude that full-proteome predictors improve upon sparse proteomic prediction, although sparse predictors can still capture substantial disease information without implying a sparse underlying proteomic architecture. Full-proteome predictors also provide information complementary to polygenic risk scores and retain predictive information across populations.

### Overlap of proteomic disease variance with genetics, disease history, and other modalities

We sought to assess how proteomic disease variance relates to variance associated with other modalities, including common genetic variation (1,189,522 HapMap3 SNPs), baseline disease history (253–289 comorbid diseases, following target-specific exclusions of related diagnoses), metabolomics (168 circulating metabolites, represented by 27 principal components capturing 99% of metabolomic variation), and treatment with any additional medication at baseline (342– 385 indicators, following target-specific exclusions of indicators used to construct the targeted medication covariates) (**Methods** and **Supplementary Table 1**). We restricted all analyses involving more than one modality to the 14,833 participants with metabolomic measurements. We estimated random variance components using a computationally efficient method-of-moments framework^60^. Two modalities—metabolomics and treatment with any additional medication—were modeled as fixed effects.

We first compared protein-associated and common-SNP-associated liability in separate single-modality models (**Fig. 5a** and **Supplementary Table 2**). Across 125 diseases, the incident-case-weighted mean liability-scale variance was 22±0.7% for proteins vs. 15%±8.8% for common SNPs (in 31,082 participants) (we obtained similar common-SNP estimates for prevalent disease, with no significant differences on average or for individual diseases; **Supplementary Fig. 13** and **Supplementary Table 2)**. Protein vs. common SNP estimates were uncorrelated across diseases (Pearson *r*=0.01, *p*=0.9), indicating that diseases with greater common-SNP-associated liability did not systematically have greater protein-associated liability. However, this comparison does not directly establish whether the two modalities capture overlapping disease information.

**Fig. 5.**
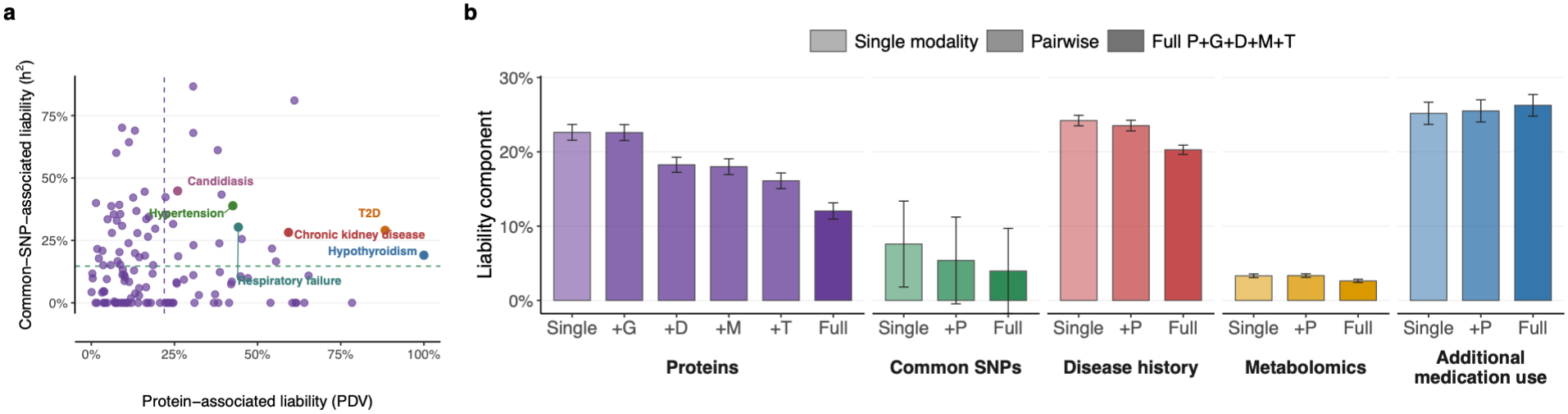
Overlap of proteomic disease variance with genetics, disease history, and other modalities. **a,** Liability associated with common-SNP vs. proteomic information in single-modality models (31,082 participants) across 125 diseases. Dashed vertical and horizontal lines indicate the respective incident-case-weighted means. Six reference diseases are labeled directly. Estimates are clipped to 0–100% for visualization purposes. 0 diseases had estimates significantly outside the plausible 0-100% range. **b,** Incident-case-weighted mean liability components for plasma proteins, common SNPs, baseline disease history, baseline metabolites, and treatment with any additional medication at baseline (14,833 participants) across 125 diseases. We report results for modeling each modality alone (Single), proteins jointly with each other modality (+), and all five modalities jointly (Full). Colors denote modalities and shading denotes model type. Error bars denote jackknife s.e. Numerical results are reported in **Supplementary Table 2**.

We therefore fitted pairwise joint models of proteomics with each of the other four modalities (**Fig. 5b** and **Supplementary Table 2**). Accounting for common SNPs had almost no effect on the incident-case-weighted mean proteomic component, which decreased from 22.62±1.1% in the single-modality model to 22.59±1.1% (in 14,833 participants; paired *p*=0.32), retaining 99.9% of its marginal value. By contrast, the common-SNP component decreased from 7.6±5.8% in the single-modality model to 5.4±5.8% (in 14,833 participants; paired *p*=0.0036), retaining 71% of its marginal value. Accounting for baseline disease history reduced the proteomic component to 18.26±1.0%, retaining 81% of its marginal value, while the disease-history component decreased from 24.21±0.7% to 23.53±0.7%, retaining 97% of its marginal value. Similarly, accounting for 27 metabolomic PCs reduced the proteomic component to 18.00±1.0%, retaining 80% of its marginal value, while the metabolomic component was roughly unchanged at 3.34±0.3% in the joint model vs. 3.31±0.3% in the single-modality model. Finally, accounting for treatment with any additional medication at baseline reduced the proteomic component to 16.10±1.1%, retaining 71% of its marginal value, while the medication component was roughly unchanged at 25.5±1.5% in the joint model vs. 25.2±1.5% in the single-modality model. Thus, common genetic variation accounted for little of the proteomic component, whereas accounting for treatment with any additional medication produced the largest attenuation.

Finally, we jointly modeled all five modalities: proteins, common SNPs, baseline disease history, metabolomics and treatment with any additional medication (**Fig. 5b** and **Supplementary Table 2**). The incident-case-weighted mean proteomic component decreased to 12.0±1.1%, retaining 53% of its marginal value. The corresponding components were 4.0±5.7% for common SNPs, 20.3±0.6% for disease history, 2.6±0.2% for the fixed metabolomic PCs and 26.3±1.5% for treatment with any additional medication. Together, the five modalities accounted for an incident-case-weighted mean of 65±6.0% of the residual liability-scale variance (after adjustment for the primary covariates), implying that most incident disease variance is captured by information available at baseline.

We performed two secondary analyses to assess the robustness of the method-of-moments estimates in cross-modality analyses (**Supplementary Fig. 13** and **Supplementary Table 2**). First, we evaluated estimation accuracy in simulations with multiple variance components. Across single- and two-component simulation settings, estimates closely recovered the generating values, with absolute mean biases of at most 0.13% across 1,000 replicates per setting. Second, we compared single-modality method-of-moments estimates with bivariate REML estimates in the same 14,833 participants across all 125 diseases. We observed very strong concordance for proteins, common SNPs and baseline disease history, with nearly identical incident-case-weighted mean liability-scale estimates. These results support the use of the computationally efficient method-of-moments method in cross-modality analyses.

We conclude that baseline circulating proteins capture a substantial component of prospective disease liability that is only partly captured by the other measured modalities. The proteomic component changed little after accounting for common SNPs alone. Treatment with any additional medication produced the largest attenuation, and just over half of the proteomic component remained after accounting for all four other modalities jointly. Together, the five modalities accounted for approximately two thirds of residual disease liability, suggesting that much of the variation in future disease susceptibility remaining after primary-covariate adjustment is already reflected in measurements available at baseline.

### Proteomic architectures of incident disease persist across time to diagnosis

We sought to assess whether the variance in incident disease liability explained by baseline proteomic variation persists across different values of time to diagnosis. We applied Trivariate REML to prevalent cases, 0–5-year incident cases and 5-10-year incident cases to assess both the relative magnitude and the correlation between the respective proteomic components of incident disease. We note that Trivariate REML produces similar estimates of 0–10-year PDV as Bivariate REML (**Supplementary Fig. 1**), but this quantity can be lower than the arithmetic mean of the 0-5- and 5-10-year PDVs, depending on the covariance between 0-5- and 5-10-year components.

The magnitude of the proteomic disease component was remarkably stable across time to diagnosis. Across 125 diseases, the incident-case-weighted mean PDV was 23.6±1.1% during years 0–5 versus 22.2±1.1% during years 5–10 (**Fig. 6a** and **Supplementary Table 2**); the average difference of −1.4±1.5% was not significant (*p*=0.4), and no disease showed a significant difference at FDR<5%. Across diseases, early and late PDV magnitudes were strongly correlated (incident-case-weighted *r*=0.82), indicating that diseases with greater early PDV generally also had greater late PDV. (We note that this comparison of PDV magnitudes is distinct from the proteomic correlations assessed below.) Thus, the amount of information about incident disease captured by baseline proteomic measurements is maintained over 10 years.

**Fig. 6.**
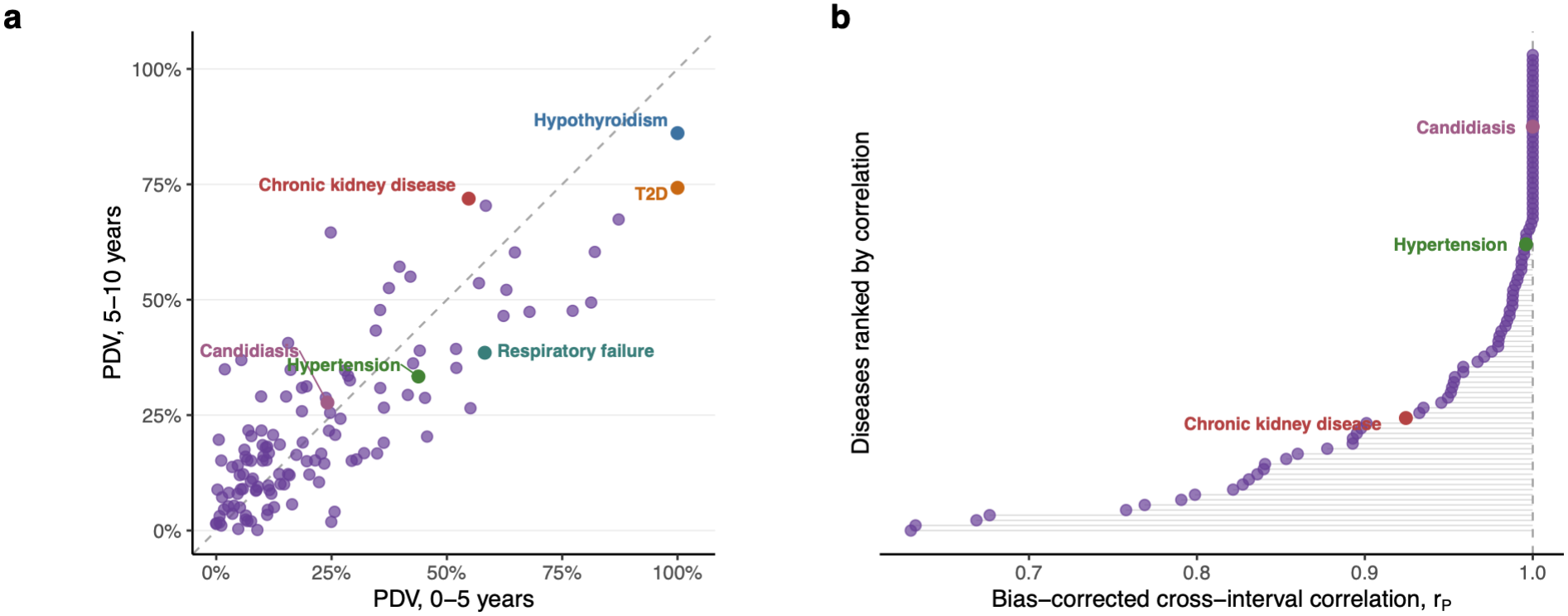
Proteomic architectures of incident disease persist across time to diagnosis. **a,** Liability-scale proteomic disease variance (PDV) for diagnoses recorded 0-5 years vs. 5–10 years after baseline protein measurement, estimated using Trivariate REML across 125 diseases. **b,** Bias-corrected cross-interval proteomic correlations, ranked across the 89 diseases with correlations significantly greater than zero. Horizontal segments connect each estimate to perfect correlation (*r_P_*=1). Six reference diseases are labeled directly. Estimates are clipped to 0–100% in **a** and **b** for visualization purposes. In each case, 0 diseases had estimates significantly outside the plausible 0-100% range. Numerical results are reported in **Supplementary Table 2**.

We next assessed the proteomic correlation between 0-5- and 5-10-year proteomic architectures using Trivariate REML with ascertainment bias correction. We retained 114 diseases in this analysis; the remaining 11 were excluded because the bias correction cannot be applied when PDV estimates lie outside the plausible (0,1) range (10 diseases) or in cases of numerical instability (one disease). The incident-case-weighted mean correlation was 93%±4.5% (**Fig. 6b** and **Supplementary Table 2**), and *r_P_* was significantly different from 1 (FDR<5%) for 0/114 diseases (vs. significantly different from 0 for 89/114 diseases). Thus, best-fit effects of measured proteins associated to incident disease are largely consistent over 10 years.

We next assessed whether prediction accuracy was similarly maintained across incident intervals (**Supplementary Fig. 14** and **Supplementary Table 2**). We trained separate BLUP+FE predictors for incident disease during years 0–5 and 5–10 and evaluated each in held-out participants from its corresponding interval (**Methods**). Across the 114 diseases retained in the proteomic correlation analysis, the incident-case-weighted mean liability-scale *r²* decreased from 6.3% for years 0-5 to 5.6% for years 5-10 (difference = 0.8±0.4%, *p*=0.05), whereas mean PDV was similar (21.7% vs. 21.2%; difference = −0.5±1.7%, *p*=0.8). Thus, prediction accuracy showed a modest, borderline-significant decline despite the largely stable magnitude and architecture of proteomic disease information.

We conclude that prospective proteomic architectures of incident disease persist over 10 years, with only modest amounts of attenuation and/or imperfect correlation across time to diagnosis. This result argues against the hypothesis that proteomic information about incident disease is driven primarily by biological processes emerging shortly before diagnosis, although persistent subclinical disease may also contribute.

## Discussion

### Summary of findings

We characterized four dimensions of proteomic disease architecture across 125 incident diseases. First, baseline plasma proteins captured a substantial fraction of future disease liability—larger than the variance explained by common SNPs—with little information concentrated along the dominant axis of proteomic variation and limited attenuation after accounting for clinical risk factors and disease-specific biomarkers. Second, disease information was broadly distributed across proteins, and full-proteome predictors outperformed published sparse scores, although prediction accuracy at current training sample sizes recovered only a fraction of estimated PDV. Third, circulating proteins captured substantial disease information beyond other measured modalities and classical clinical biomarkers, with roughly half of the proteomic component remaining after joint adjustment for common genetic variation, baseline disease history, metabolites, and medication use. Together, the five modalities accounted for roughly two-thirds of residual liability-scale variance, implying that most incident disease variance is captured by information available at baseline. Fourth, proteomic disease information was similar in magnitude across 0-5 year and 5-10 year incidence intervals, with highly correlated protein-associated architectures across intervals.

### Relationship to previous work

First, we identified major axes of variation in circulating protein levels, consistent with previous studies^12–14,93^; however, we determined that the dominant axis of proteomic variation carried very little information about future disease. Second, previous studies demonstrated that compact protein panels (e.g. containing only 20 proteins) can predict a wide range of diseases^4,7,19,20,94^; however, we determined that disease information is often distributed across hundreds of proteins, even when sparse predictors perform well. Third, previous multi-omic studies demonstrated the predictive value of proteins beyond genetic, clinical and metabolomic measurements^16,23,42,44^, including very recent work using polygenic proteomic predictors^85^; however, our joint variance-component analyses specifically quantified the proteomic disease variance remaining after accounting for other modalities. Fourth, previous studies reported that protein-based predictions tend to be more accurate closer to diagnosis^4,85,95^, whereas we found that PDV remained largely unchanged and proteomic architectures were highly correlated across diagnostic intervals.

### Downstream implications

Our findings suggest several directions for future proteomic studies. First, the discrepancy between the dominant axis of proteomic variation and those capturing disease information highlights the importance of understanding sources of proteomic variation and suggests that methods weighting proteomic axes according to their disease relevance may improve proteomic disease prediction. Second, the substantial gap between PDV and prediction *r²*, together with the broad localization of PDV across proteins, suggests that larger training cohorts and methods that better capture distributed proteomic effects could substantially improve disease prediction. Third, the proteomic information remaining after accounting for genetic variation, disease history, metabolites, medication use and classical clinical biomarkers, such as HbA1c for type 2 diabetes and eGFR for chronic kidney disease, raises the question of which biological and physiological processes are captured by circulating proteins but not adequately represented by these other measurements. Characterizing this non-redundant component may provide new insights into disease susceptibility and state beyond established clinical measurements. Fourth, the persistence of proteomic disease information over a decade challenges the view that circulating proteins primarily act as biomarkers of ongoing or emerging disease processes, suggesting that they may also capture more persistent dimensions of disease susceptibility. Future longitudinal studies could distinguish persistent susceptibility from long-standing subclinical disease and determine when disease-associated proteomic signals first emerge.

### Limitations of the study

Our study has several methodological limitations. First, PDV quantifies disease-associated proteomic variance without distinguishing causal protein effects from associations tagging environmental exposures, subclinical disease or other physiological processes. Nevertheless, this does not affect its interpretation as a measure of the information about future disease carried by baseline circulating protein levels, which is precisely the quantity we sought to characterize. Second, *P*_50_ is an empirical measure of localization rather than an estimate of the number of proteins with non-zero biological effects, as correlated proteins can recover overlapping information and localization depends on the ranking procedure, training sample size and measured protein panel. Nevertheless, *P*_50_ directly addresses the practical question of how many prioritized proteins are required to recover a defined fraction of the full proteomic component, and the broad localization we observed was robust to alternative ranking procedures. Third, attenuation in the joint modality analyses measures statistical overlap rather than causal mediation or independence, and the remaining proteomic component may still capture genetic, environmental or disease-related information not represented by the other measured modalities. Nevertheless, the retention of roughly half of estimated PDV after joint adjustment identifies a substantial non-redundant component whose biological and physiological origins warrant further investigation. Fourth, our temporal analyses characterized changes in the association between baseline proteins and disease across diagnostic intervals, rather than changes in protein concentrations over time. Nevertheless, this distinction allowed us to establish the persistence of disease-associated information in a single proteomic measurement, providing a foundation for future longitudinal studies of how these signals evolve. Fifth, we did not quantify enrichment of PDV in annotated gene sets, as correlations between proteins, overlapping pathway annotations and uneven assay coverage complicate the attribution of disease-associated information to specific pathways. Future work could address these challenges using joint variance-component models that account for overlapping annotations and assess enrichment relative to the proteins measured by the assay. Sixth, we did not assess whether PDV was concentrated in proteins enriched in specific tissues, leaving the tissue-specific contributions to proteomic disease information unexplored. Future analyses could use tissue expression profiles to annotate circulating proteins and test whether proteins enriched in particular organs explain a disproportionate share of PDV for diseases affecting those organs^5,96^.

Our study also has several data limitations. First, the Olink panel measured only 2,923 proteins, potentially limiting the magnitude and localization of estimated PDV; all results in this study must be viewed as a function of the specific set of proteins analyzed. It is likely that larger protein panels will capture additional information, as PDV was not saturated with increasing protein panel size (**Supplementary Fig. 6**). Nevertheless, the measured proteins already captured substantial disease-associated variance. Second, technical measurement noise may limit the disease information captured by a single protein measurement^15,97^. Indeed, preliminary analyses using a method that estimates and accounts for protein-specific technical measurement noise increased mean PDV from 22% to 27% (ref. ^98^; X. Jiang, unpublished data), suggesting that improved characterization of existing measurements can capture additional disease information. Third, our primary analyses were restricted to White British UK Biobank participants, who represent a relatively healthy population, and PDV magnitude and architecture may therefore differ across populations or clinical settings. Nevertheless, the consistency of the main findings across a broad range of diseases and the retention of proteomic predictive information across diverse ancestry groups support the broader relevance of our findings. Fourth, three-character ICD-10 definitions combine heterogeneous disease subtypes, potentially obscuring differences in their proteomic architectures. Nevertheless, these standardized definitions enabled systematic comparisons across a broad range of incident diseases and will facilitate comparisons with other biobanks using the same ICD classification. Fifth, a single baseline proteomic measurement cannot capture within-person molecular trajectories. Nevertheless, the fixed baseline measurement allowed us to assess how proteomic associations vary with time to diagnosis independently of changes in measured protein levels. Sixth, incident disease was defined by the first recorded diagnosis rather than biological onset, and some participants received disease-associated medications before diagnosis, potentially indicating previously existing disease or treatment for other conditions. Nevertheless, we accounted for selected targeted medication indicators at baseline, which reduces the contribution of proteomic differences associated with recorded treatment. Seventh, our full-proteome predictors were evaluated only within UK Biobank using five-fold cross-validation, and their generalizability to independent cohorts and proteomic platforms remains untested. Nevertheless, recent work has demonstrated substantial transferability of UK Biobank-trained proteomic predictors to FinnGen and All of Us, including across Olink platforms^99^, supporting the potential generalizability of our findings. Despite these limitations, our findings establish how much prospective disease information the measured plasma proteome captures, how broadly it is distributed across proteins, how much remains beyond other baseline measurements, and how consistently it persists across a decade, providing a foundation for improving proteomic risk prediction.

## Methods

### Study population and baseline measurements

We analyzed baseline plasma proteomic measurements from the UK Biobank Pharma Proteomics Project^3^ together with linked disease, genotype and participant-characteristic data. Starting from 53,070 participants with protein measurements, we required a recorded protein-measurement date, complete primary-analysis covariates and classification as White British in UK Biobank Data-Field 22006, leaving 43,619 participants. We removed one participant from related pairs with estimated kinship greater than 0.0442, leaving 42,590 participants; excluded participants with more than 10% missing raw protein measurements, leaving 33,140 participants; required imputed genotype data, leaving 33,102 participants; and excluded participants with a recorded death within 10 years after protein measurement. The resulting common primary-analysis cohort comprised 31,082 participants. Analyses requiring additional measurements used the corresponding subsets described below.

The proteomic panel comprised 2,923 Olink protein measurements. Following ref. ^3^, each protein was rank-based inverse-normal transformed across participants, missing transformed values were replaced by the protein-specific mean, and values were centered and scaled to unit variance. Covariate adjustment was performed within each downstream model (see below).

### Disease definitions and incident intervals

Disease outcomes were defined using three-character ICD-10 codes in UK Biobank First Occurrence records (Category 1712). Follow-up was measured from the protein-measurement date using the earliest recorded occurrence of each target disease. Events recorded on or before 183 days after protein measurement were classified as disease present at baseline, reducing the inclusion of delayed records of already existing disease among incident cases.

For each disease, we constructed nested cumulative disease indicators at baseline, 5 years and 10 years, denoted *C*_0_, *C*_5_ and *C*_10_. The contrasts *C*_5_ − *C*_0_, *C*_10_ − *C*_5_ and *C*_10_ − *C*_0_ therefore represented incident disease in the early, late and full incident intervals. The labels “0–5 years”, “5–10 years” and “0–10 years” refer to these contrasts, whose incident events begin after the baseline washout period of 183 days. We selected diseases with at least 400 incident cases during the 0–10-year interval in the initial unfiltered cohort; subsequent participant exclusions reduced incident-case counts to as few as 82 in the final analysis cohort. Across all 7,750 disease pairs, Jaccard overlap, i.e. the number of shared cases divided by the number with either disease, was below 50%, considering either incident cases alone (median 1.6%; maximum 28.6%) or prevalent and incident cases combined (median 3.4%; maximum 47.9%) (**Supplementary Table 1**).

The primary cumulative analyses retained participants with disease at baseline because their baseline status contributes information to the joint covariance of the cumulative phenotypes. Yet, baseline cases do not contribute to the incident contrasts themselves. Analyses explicitly based on a disease-free risk set, including sensitivity analyses, excluded participants with the target disease at baseline.

### Covariate selection

We used associations with recorded 0–10-year incident disease to select non-medication covariates and disease-specific medication covariates. For each candidate non-medication covariate, we tested its association with each of the 125 outcomes conditional on the other candidate covariates. We tested categorical variables jointly and centered age squared conditional on linear age. For each term, we multiplied the smallest disease-specific *p* value by the number of eligible disease tests, capped the result at one, and applied BY false discovery rate (FDR) correction across terms. Terms passing FDR <5% were retained for all diseases. The shared design included an intercept, age at protein measurement, centered age squared, body-mass index (BMI), sex, smoking status, alcohol-drinking status and the first five principal components of blood-cell measurements. Baseline leukocyte telomere length was evaluated but did not pass the screen.

For each disease, we identified common treatments from clinical guidelines (https://www.nice.org.uk/guidance/conditions-and-diseases), matched them to baseline UK Biobank medication indicators (Data-Field 20003, Data-Coding 4), and reviewed the indications and formulations. Disease-specific guideline sources and medication mappings are provided in **Supplementary Table 1**. Candidate treatments included metformin for type 2 diabetes, levothyroxine for hypothyroidism and ophthalmic prostaglandin analogues for glaucoma. Age-related cataract and inguinal hernia had no routine targeted medication, so no medication indicator was tested for those outcomes. Indicators were further considered eligible for testing if they had at least 20 baseline users, at least five observed incident cases among both users and nonusers and nonzero residual variation. We tested each eligible indicator against its target disease using a logistic score test adjusted for the shared covariates and applied BY correction across eligible medication–disease pairs. Indicators with FDR <5% were selected for the covariate design only for the disease or diseases for which they passed. We used the resulting design to residualize protein measurements and observed disease phenotypes and to calibrate the liability-scale transformation (see below).

### Proteomic similarity and proteomic disease variance

For participant *n*, let ***P****_n_* denote the vector of standardized baseline protein measurements (residualized for fixed-effect covariates ***C****_n_*), ***β****_P_* denote their best-fit effects on disease liability, ***C****_n_* denote the vector of fixed-effect covariates, ***a*** denote the corresponding fixed effects and *ε_n_* the residual liability. For a given interval, the liability model is

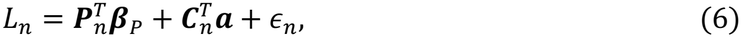

where ***C****_n_* includes age, age², BMI, sex, smoking and alcohol status, blood-cell principal components and disease-specific indicators of treatment with targeted medications at baseline. where *ε_n_* denotes residual liability. Disease occurs when liability exceeds a disease-specific threshold *T*. Let Σ*_P_* denote the covariance matrix of the measured proteins. Proteomic disease variance (PDV) is defined as

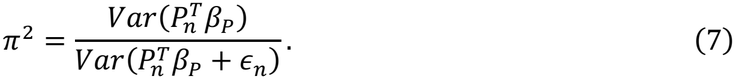

Equivalently,

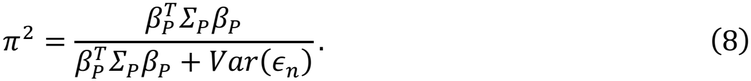

Because all variance components are estimated conditional on the fixed effects, the fixed-effect contribution is excluded from this variance decomposition. Thus, PDV represents the proportion of residual liability variance associated with variation in the measured baseline proteome after accounting for the fixed-effect covariates. For an interval *I*, we denote the best-fit effects and PDV by ***β****_P_*_,*I*_ and π^2^_I_. The covariance between proteomic liability components in intervals *I* and *J* is *Ω_P_*_,*IJ*_ = β^T^_P,I_∑_P_β_P,J_, and their correlation is this covariance divided by the geometric mean of the corresponding component variances. We use ℎ^2^, *δ*^2^, *μ*^2^ and *τ*^2^ for analogous liability proportions associated with common genetic variation, baseline disease history, metabolomic variation and treatment for any additional medication. We note that an individual’s latent liability may, in principle, exceed the disease threshold *T* in interval *I* but fall below it in a later interval *J*. However, once an individual is diagnosed with the disease, they are treated as a case for all subsequent intervals.

Let *P* denote the *N* × *M* participant-by-protein matrix, where *M* = 2,923. The corresponding protein similarity matrix is *K_P_* = *PP^T^/_M_*. For REML estimation, protein features were projected orthogonally to the fixed-effect design. If *C* denotes the participant-by-covariate design matrix, the residualizing projection matrix is *M_C_* = *I* − *C*(*C^T^C*)^-1^*C^T^*. The projected full-proteome kernel was normalized to have unit average diagonal in the residual space, equivalently trace *N* − *q*, where *q* = *rank*(*C*). Because the protein kernel has rank at most *M*, substantially smaller than *N*, we evaluated the REML likelihood in the non-zero proteomic eigenspace together with its orthogonal residual space rather than repeatedly decomposing a dense *N* × *N* covariance matrix for each disease^62^.

### Estimation of PDV using REML approaches

#### Bivariate REML

Our primary estimator of 0–10-year PDV jointly modeled cumulative disease status at baseline and 10 years, *Y* = (*C*_0_, *C*_10_). Let *S_P_* and *S_E_* denote the 2 × 2 protein-associated and residual covariance matrices across these two phenotypes. In the fixed-effect-adjusted space, the covariance model was

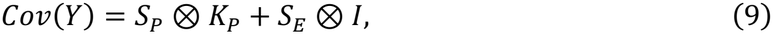

where ⊗ denotes the Kronecker product. We allowed *S_P_* to be an arbitrary symmetric matrix rather than constraining the protein-associated covariance component itself to be positive semidefinite. This permits negative finite-sample component estimates and PDV estimates outside the nominal range from zero to one, avoiding truncation at the parameter boundary. We required the residual covariance matrix *S_E_* and the total fitted observation covariance to remain positive definite.

A positive-semidefinite component fit was used as one numerical initialization, followed by unrestricted optimization from multiple zero, positive and negative component starts. The canonical implementation used scaled L-BFGS-B optimization with up to 4,000 iterations and a local perturbation fallback when the reference initialization terminated at a boundary.

For the 0–10-year incident contrast, *c* = (−1 1), the observed-scale protein-associated variance was *v_P_*_,0–10_ = *c^T^S_P_c*, and the corresponding residual variance was *v_E_*_,0–10_ = *c^T^S_E_c*. Observed-scale PDV was therefore

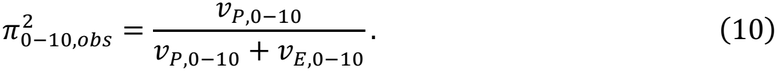

This estimator uses the two cumulative phenotypes jointly: the variance of *C*_10_ − *C*_0_ is inferred from the two cumulative variances and their covariance. It therefore differs from fitting incidence as a single binary phenotype after excluding participants with disease at baseline.

Observed-scale estimates were transformed to the liability scale using the disease- and interval-specific fixed-effect-aware calibration described below:

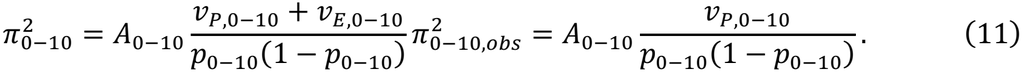

We refer to this estimator as *Bivariate REML*.

#### Trivariate REML

For temporal analyses, we jointly modeled cumulative disease status at baseline, 5 years and 10 years. Computationally, the model was parameterized in the incident-coordinate basis *C*_5_ − *C*_0_, *C*_10_ − *C*_5_, and *C*_0_. These correspond to early incident disease, late incident disease and baseline disease status.

Let *S^(3)^_P_* and *S^(3)^_E_* denote the 3 × 3 protein-associated and residual covariance matrices in this basis. As in the bivariate model, the protein covariance matrix was allowed to be arbitrary symmetric, whereas the residual covariance and total fitted observation covariance were required to remain positive definite.

The observed-scale protein-associated variances for the early and late intervals were obtained directly from the first two diagonal elements of *S^(3)^_P_*. The corresponding residual variances were obtained from *S^(3)^_E_*. The two interval-specific PDVs were

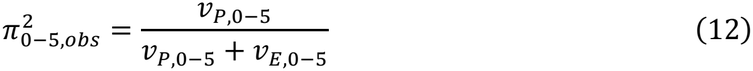

and

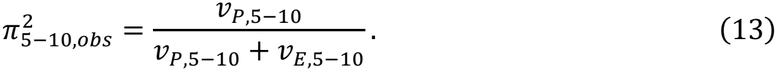

Each was converted to the liability scale using its own interval-specific multiplier:

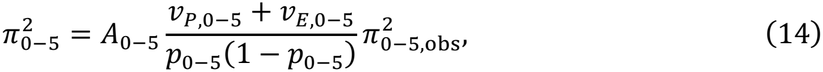

and

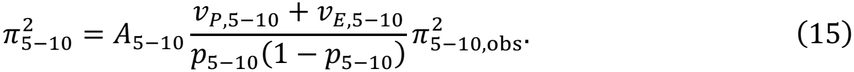

The full 0–10-year protein-associated variance was obtained by summing the early and late components and their covariance:

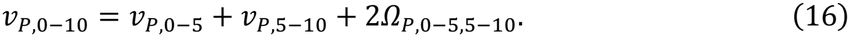

The analogous expression was used for the residual variance. This provides a trivariate estimator of the same full 0–10-year contrast, *C*_10_ − *C*_0_, targeted by *Bivariate REML*.

The uncorrected cross-interval proteomic correlation is

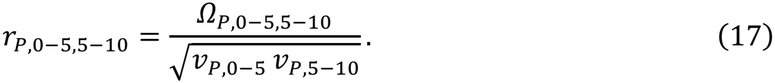

Because diagnosis during years 5–10 requires remaining disease-free during years 0–5, direct normalization of the fitted covariance produces ascertainment bias in the empirical correlation. We therefore used a one-step bias-corrected estimator^100^, validated in simulation.

#### Ascertainment bias correction for cross-interval proteomic correlation

A participant can become a late case only if they remain disease-free through the early interval. Increasing early liability can therefore lower the probability of being classified as a late case, even with late liability held fixed. The fitted protein covariance between the observed diagnosis categories thus reflects both the underlying protein-associated liabilities and the rules that determine when a participant can enter each category.

We modeled this relationship using an auxiliary Gaussian liability model. Let ℎ = (ℎ_0_, ℎ*_E_*, ℎ*_L_*) denote the liability-scale protein variance proportions obtained from the trivariate covariance parameters for baseline, early and late components, respectively. The auxiliary model assumed that the baseline and early protein components were perfectly correlated, that each had correlation *r* with the late component, and that residual liabilities were independent. The protein and residual covariance matrices were

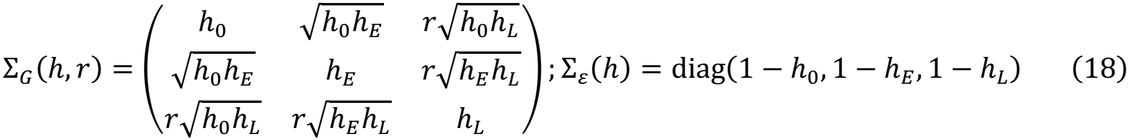

This auxiliary calculation required 0 < ℎ_j_ < 1 for all *j*.

We used separate probit models with the primary fixed-effect covariates to estimate diagnosis probabilities at baseline, during years 0–5 among participants disease-free at baseline, and during years 5–10 among participants disease-free at year 5. For a candidate *r*, we calibrated the Gaussian thresholds to these probabilities. We then calculated a matrix *A*(ℎ, *r*) whose entry *A*_j*k*_ is the average change in the probability of diagnosis in category *j* per unit shift in liability at stage (baseline, early or late) *k*. For example, *A_L_*_,*E*_ is negative because increasing early liability moves some potential late cases into the early category.

To first order, this matrix maps underlying protein-associated liabilities to protein-associated variation in the observed diagnosis categories. If *S_P_*_,obs_(*θ*) is the fitted observed-scale protein covariance in baseline, early and late order, we reverse the mapping by calculating

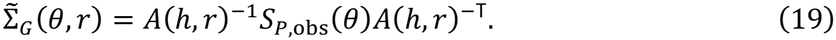

We then extract the early–late correlation from Σ̃*_G_*(*θ*, *r*). Because *A*(ℎ, *r*) itself depends on *r*, we start from the fitted observed-scale correlation and repeat the calculation using the updated correlation until it stabilizes. We denote the resulting correlation by *F*(*θ*).

We evaluated *F* at the positive-semidefinite trivariate fit *θ̂*_0_. We then used one unrestricted Fisher-scoring step to approximate the change in the corrected correlation away from this constrained starting point. Let *U* and *I* be the likelihood score and expected Fisher information, respectively, evaluated at *θ̂*_0_. The final estimator was

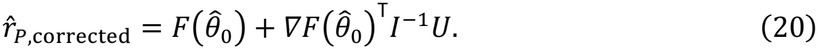

We evaluated the directional derivative numerically by recalculating the full correction at small perturbations of *θ̂*_0_ along the Fisher-scoring direction *I*^-1^*U*. Thus, the derivative accounts for changes in both the fitted covariance and the ascertainment mapping. The conditional analytical variance was approximated by *∇F*(*θ̂*_0_)^T^*I*^-1^*∇F*(*θ̂*_0_). The final correlation estimate could fall outside [-1,1]. We reported interval-specific PDVs from the unbounded trivariate fit and refer to the correlation estimator as *Trivariate REML with ascertainment bias correction*.

#### Univariate REML excluding prevalent cases

As a sensitivity analysis and simulation comparator, we fitted a conventional univariate REML model after excluding participants with the target disease at baseline. Among the remaining disease-free participants, the phenotype was the binary 0–10-year incident indicator *C*_10_ − *C*_0_. The same fixed-effect covariates and full-proteome kernel were used. The protein variance component was estimated without imposing a non-negativity constraint. Observed-scale PDV was calculated as

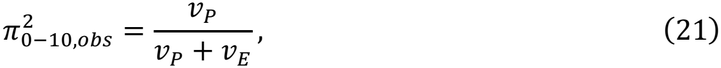

where *v_P_* and *v_E_* denote the fitted protein-associated and residual variances in the disease-free risk set.

For the empirical sensitivity analysis, this estimate was transformed using the same full-cohort 0–10-year liability multiplier as the corresponding *Bivariate REML* analysis, so that the comparison primarily reflected the change in estimator and risk-set restriction rather than a different liability-scale target.

Unlike Bivariate and Trivariate REML, this analysis conditions on being disease-free at baseline. As shown in our simulations, that restriction can induce dependence between protein-associated and residual liability among the retained participants and consequently bias the estimated incident-disease variance component.

### Fixed-effect covariate-aware observed-to-liability scale transformation

We transformed observed-scale variance proportions to the residual liability scale using a fixed-effect covariate-aware, disease- and interval-specific extension of the standard binary-trait liability transformation^61^. The primary transformation accounted for the same fixed-effect covariates included in the REML model. Clinical-inclusive prediction was instead expressed on the total liability scale using the marginal interval transformation described below.

For participant *n*, let *a_n_* denote age at protein measurement and *Z_n_* the remaining baseline covariates, excluding the age terms and intercept. At follow-up time *t*, we modeled the fixed-effect contribution to latent liability as

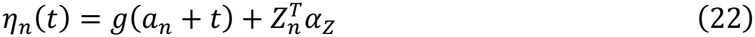

where *g* is defined as

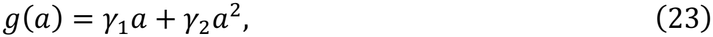

with *γ*_1_ and *γ*_2_ disease-specific age-effect coefficients, and *α*_Z_ denotes the effects of the non-age covariates, which were held at their baseline values throughout follow-up. We constrained *g* to increase over the observed range of attained ages, from the youngest baseline age to the oldest age at year 10. Under the liability-threshold model, disease is present when latent liability exceeds a disease-specific threshold *T*. We therefore defined the threshold distance for participant *n* at follow-up time *t* as

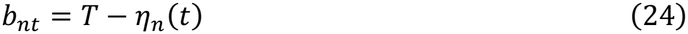

Assuming a standard-normal residual liability, the probability that participant *n* remains disease-free at time *t* is Φ(*b_nt_*), where Φ denotes the standard-normal cumulative distribution function.

Using nominal follow-up boundaries at 0, 5 and 10 years, the model therefore assigns probabilities to four mutually exclusive observed disease-status categories:

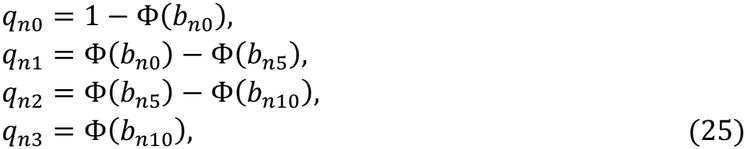

corresponding respectively to disease present at baseline, first occurrence during years 0–5, first occurrence during years 5–10, and remaining disease-free through year 10.

These four probabilities define the likelihood of the observed disease histories. Specifically, letting *J_n_* ∈ {0,1,2,3} denote the observed category for participant *n*, the log-likelihood is

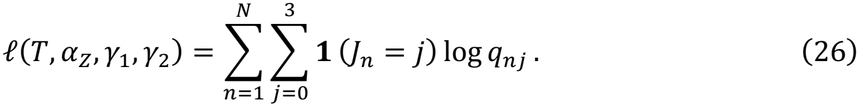

We estimated the disease-specific threshold *T* and fixed-effect parameters by maximizing this log-likelihood across participants, subject to the monotonicity constraint on *g*.

For interval *I* = (*s*, *e*], we calculated the model-implied marginal incidence probability

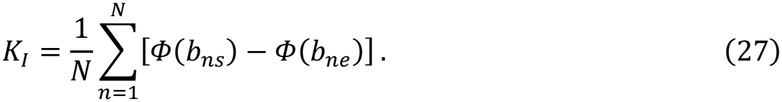

To quantify how a change in latent liability affects the probability of incident disease, we considered a small additive shift *δ* in liability, corresponding to a reduction of *δ* in each participant’s threshold distance. We defined *D_I_* as the derivative of the mean interval incidence probability with respect to *δ*, evaluated at *δ* = 0:

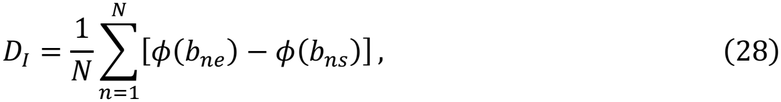

where *φ* is the standard-normal density. Thus, *D_I_* quantifies the sensitivity of the marginal incidence probability *K_I_* to a small additive shift in latent liability. Under a first-order approximation, an additive liability effect *δ* produces a change in marginal incidence probability of approximately *D_I_δ*. Consequently, observed-scale variance attributable to such effects is proportional to *D_I_*^2^, motivating the inverse-square dependence on *D_I_* in the liability transformation (see below).

Let *Y_I_* denote the binary incident phenotype for interval *I*. The REML model adjusts observed disease phenotypes and proteomic measurements for the specified fixed-effect covariates.

Separately, the threshold calibration estimates their effects on latent liability; the coefficients of the two models are not assumed to be equal. Because the two models use the same covariate design, the observed-scale variance entering the conversion is the variance remaining after adjustment for these covariates. If *C* denotes the participant-by-covariate design matrix,

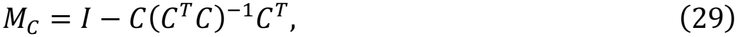

and the residual observed-scale variance is

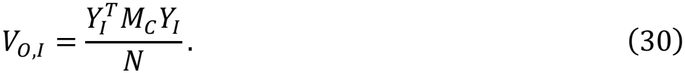

We defined the base transformation factor for observed-scale variance proportions as

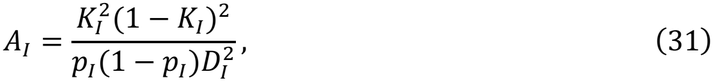

where *p_I_* is the observed fraction of participants with an incident event in interval *I*. As in the conventional liability transformation, this conversion relies on a first-order approximation and is therefore expected to be most accurate for sufficiently small additive liability effects. Let *v_P_*_,*I*_ and *v_E_*_,*I*_ denote the fitted observed-scale protein-associated and residual variances, respectively, estimated by REML after adjustment for the fixed-effect covariates. The liability-scale PDV was then defined as

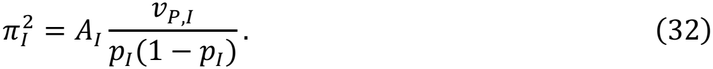

Equivalently, because observed-scale PDV is 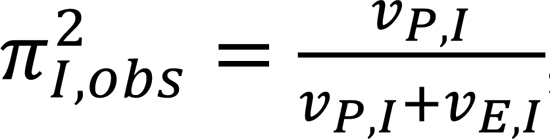,

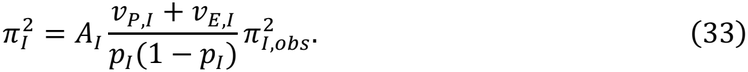

Thus, conversion accounts for the fitted observed-scale variance after covariate adjustment rather than treating it as the unadjusted binary variance *p_I_*(1 − *p_I_*).

Thus, for covariate-adjusted protein-only scores, prediction accuracy on the residual liability scale was defined as

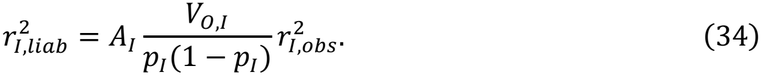

Disease-level conditional REML standard errors treated the liability multiplier as fixed. In participant-jackknife analyses, the complete calibration and multiplier were re-estimated after each deletion.

We additionally evaluated two alternative transformations while leaving the fixed-effect covariates in the REML model unchanged. The age-only transformation included age in the liability calibration but omitted the remaining fixed effects. The fixed-effect-unaware transformation ignored the fixed-effect contributions in the liability calibration and used the corresponding marginal disease frequencies.

### Simulation framework

We simulated 30,000 individuals with known protein-associated liability components and applied the estimation procedures used in the empirical analyses. The simulated protein measurements and baseline ages were held fixed across phenotype replicates.

### Simulation validation of PDV

#### Step 1: Generate correlated protein measurements

We simulated 1,000 proteins organized into 25 equally sized modules. For each individual, we independently drew one standard-normal factor for each module and one standard-normal residual for each protein. The value of a protein was generated as the sum of its shared module factor and protein-specific residual, weighted so that proteins within the same module had population correlation 0.30, whereas proteins from different modules were uncorrelated.

#### Step 2: Standardize proteins and construct the protein similarity matrix

Each simulated protein was centered and scaled to unit variance across individuals. Baseline age was drawn from a normal distribution with mean 55 years and standard deviation 7.5 years and truncated to 40– 75 years. The simulation fixed-effect design contained an intercept and standardized age. Proteins were residualized with respect to these fixed effects, and the protein similarity matrix *K_P_* was constructed from the residualized protein matrix. *K_P_* was rescaled to have unit average diagonal. Its non-zero eigendecomposition was computed once and reused across replicates.

#### Step 3: Generate protein-associated and residual liability

For each replicate, we generated an individual-level protein-associated liability component *G_P_* directly from *K_P_*, such that its covariance across individuals was proportional to protein similarity. An independent normally distributed residual liability component *ε* was generated for the same individuals. Their variance coefficients were set to *π*^2^ and 1 − *π*^2^, respectively, so that the generating PDV was exactly the prespecified value *π*^2^. The threshold was calibrated to the designated baseline prevalence. Generating PDVs were 0, 5%, 20% and 50%, crossed with baseline prevalence 2%, 5% and 10% and age coefficients 0.03 and 0.05, giving 24 dense settings. Two additional settings used 20% PDV, baseline prevalence 5%, age coefficient 0.04 and exactly 50 or 200 proteins with nonzero normal effects. Proteins were selected without replacement, other coefficients were zero and the resulting score was rescaled to the intended protein variance. Each setting had 100 replicates.

#### Step 4: Generate incident disease phenotypes

The age-independent liability of each individual is defined as the sum of *G_P_* and *ε*. A linear age effect was then added, and disease occurred when the resulting liability crossed a common disease threshold. The threshold was calibrated to produce a prespecified average baseline disease frequency. Because the same *G_P_* and *ε* were retained over follow-up, increasing age determined whether and when an individual crossed the threshold. We recorded cumulative disease status at baseline, 5 years and 10 years, yielding the same *C*_0_, *C*_5_ and *C*_10_ phenotypes used in the empirical analysis.

#### Step 5: Re-estimate the liability calibration from the simulated disease data

The generating disease threshold and age-effect coefficient were not supplied to the estimator. Instead, after generating *C*_0_, *C*_5_ and *C*_10_, we re-estimated the disease threshold and age effect from the four observed disease categories: disease at baseline, first disease during years 0–5, first disease during years 5–10, or no disease by 10 years. These fitted parameters were then used to calculate the age-dependent observed-to-liability transformation exactly as in the empirical analysis.

#### Step 6: Estimate 0–10-year PDV using cumulative REML

We estimated PDV using both a Bivariate REML model of baseline and 10-year disease status and Trivariate REML model of baseline, 5-year and 10-year status. Both models targeted the same 0–10-year incident contrast. For assessment of estimator bias, protein component covariances were fitted using the unconstrained implementation so that finite-sample estimates were not truncated at the positive-semidefinite boundary. The resulting observed-scale variance proportions were transformed using the re-estimated age-dependent multiplier and compared with the known generating PDV.

#### Step 7: Evaluate conditioning on baseline disease status

To reproduce the conventional risk-set analysis, we also fitted univariate REML to 0–10-year incidence after excluding individuals with disease at baseline. Because *G_P_* and *ε* were generated independently before disease ascertainment, we calculated their correlation before and after restricting to individuals disease-free at baseline. This allowed us to quantify the dependence induced solely by risk-set conditioning.

### Simulation validation of cross-interval correlation

#### Step 1: Use the same simulated protein measurements and protein similarity matrix

We used the same synthetic protein matrix, fixed-effect adjustment and normalized protein similarity matrix described above.

#### Step 2: Generate protein-associated components for the 0–5- and 5–10-year intervals

For each replicate, we generated two individual-level protein-associated components, one corresponding to disease occurring during years 0–5 and the other to disease occurring during years 5–10. Their marginal variances were specified in advance, together with a generating cross-interval correlation *r_P_*. The primary simulations used protein-associated variances of 0.20 in both intervals and generating *r_P_* values of 0, 0.50, 0.80, 0.95, 0.99 and 1.

#### Step 3: Generate residual components for the two intervals

We generated early and late residual components independently of the protein components, with variances completing each age-independent liability to unit variance and cross-interval correlation 0.25. Baseline liability shared the early protein component but had an independently generated residual.

#### Step 4: Generate interval-specific outcomes

We added a linear age effect with coefficient 0.04, using baseline age for prevalent disease and interval midpoints for early and late disease. Thresholds produced 5% baseline prevalence, 5% early incidence among baseline disease-free individuals and 5% late incidence among those remaining disease-free. These mutually exclusive categories were converted to cumulative disease statuses.

#### *Step 5:* Estimate cross-interval correlation

We fitted Trivariate REML and compared direct normalization of the fitted early–late protein covariance with the ascertainment-bias-corrected estimator described above. The correction used fitted disease probabilities and covariance components, without access to simulated liabilities or generating parameters.

#### *Step 6:* Assess additional settings

Additional simulations examined lower PDV, unequal early and late PDV, and lower incidence. These used PDVs of 5% in both intervals, PDVs of 20% and 10%, or conditional incidence of 1% in both intervals, respectively; baseline prevalence remained 5%.

### Main parameter configuration for simulations

| **Parameter** | **Values** |
|---|---|
| Individuals | 30,000 |
| Proteins | 1,000 |
| Protein modules | 25 |
| Within-module correlation | 0.30 |
| Early protein variance | 0.20 |
| Late protein variance | 0.20 |
| Generating *r<sub>P</sub>* | 0, 0.50, 0.80, 0.95, 1 |
| Residual cross-interval correlation | 0.25 |
| Unequal-variance settings | 0.05 vs 0.40; 0.40 vs 0.05 |
| *r<sub>P</sub>* for unequal-variance settings | 0.50, 0.80, 0.95 |
| Replicates per setting | 100 |

#### Protein principal components and their disease information

We calculated PPC loadings from the sample covariance of the 31,082-participant standardized, unresidualized protein matrix. The fraction of proteomic variance explained by a PPC was its eigenvalue divided by the sum of all eigenvalues.

To attribute disease information to PPC1–PPC10, we fitted a separate descriptive model of *C₀* and *C₁₀.* The ten PPC scores entered as fixed effects and the remaining protein directions formed a random remainder kernel.

Across diseases, the disease-information fraction for an axis or set of axes was the ratio of its incident-case-weighted mean liability contribution to the incident-case-weighted mean total PDV.

#### Measured and genetic correlates of proteomic axes

We related PPC1–PPC10 to seven blocks: demographics/lifestyle, genetic ancestry, sampling context, blood-cell measurements, serum biomarkers, prevalent disease and laboratory factors (Supplementary Fig. 3). Block contributions were decreases in ordinary model *r²* after removing each block from the joint model, using common complete cases. Individual-variable associations were assessed using partial *r²*.

Disease-history indicators in this analysis used first occurrence on or before the protein-measurement date, and required prevalence of at least 1% in the reference cohort.

We estimated common-SNP heritability of each PPC with GCTA REML^56^ and the supplied HapMap3^69^ relationship matrix. These models adjusted for age, age squared, body-mass index, numerical protein-measurement date, sex, smoking, alcohol, 20 genetic PCs and five blood-cell PCs.

For PPC GWAS, we applied PLINK 2 (www.cog-genomics.org/plink/2.0/)^101^ additive linear regression to the supplied autosomal HapMap3^69^ genotype files. Genome-wide significance was *p* < 5 × 10⁻⁸. Significant variants were grouped within chromosome when successive significant variants were separated by no more than 500 kb, with the lowest-*p* variant designated the lead.

We ranked PPC1 proteins by squared loading and selected the smallest ranked set reaching half the total squared loading, including ties at the cutoff. We mapped protein identifiers to UniProt^102^ and compared six overlapping annotation categories: cytoplasmic, nuclear, secreted or extracellular, membrane, signal peptide and transmembrane feature. Two-sided Fisher exact tests were BH-corrected across categories. Lead-variant gene and pQTL annotations were obtained from Open Targets^103^.

#### PDV sensitivity to estimator and protein panel size

We compared Bivariate REML PDV with a positive-semidefinite bivariate fit. We also fitted an unbounded univariate kernel model to incidence after excluding prevalent cases. For comparability with the existing sensitivity target, this estimate used the full-cohort incident-contrast liability multiplier.

For measured-panel sensitivity, we generated five independent random protein orders. The first 1,500, 2,000 and 2,500 proteins in each order formed nested panels. We used Bivariate REML.

#### Proteomic localization

We defined *P₅₀* as the minimum number of independently prioritized proteins required to recover half the full-panel protein-associated component. We used a phenotype-independent five-fold participant assignment. Each participant was evaluated once. In each outer fold, we fitted Bivariate REML in the other four folds, obtained protein-effect coefficients by best linear unbiased prediction (BLUP) for *C₁₀ − C₀* and ranked proteins by their absolute coefficient. Ranking was performed within each training set.

In the held-out fold, we refitted Bivariate REML for top-ranked panels of 5, 10, 20, 30, 50, 75, 100, 150, 200, 300, 400, 500, 750, 1,000, 1,500, 2,000 and 2,500 proteins, alongside the full panel. Features and outcomes were adjusted for the default covariates within the relevant subset. For localization, a top-*K* kernel was divided by *K* and its fitted incident protein variance coefficient was used consistently with the held-out full-panel coefficient.

At each panel size, we divided the mean held-out protein variance estimate across the five folds by the mean held-out full-panel estimate. This ratio of averages used a common denominator across panel sizes. We fitted an increasing isotonic curve^104^ with weights equal to the inverse variance of each fold-mean estimate.

We estimated *P₅₀* by linear interpolation between neighboring curve points spanning 0.5. Consequently, *P₅₀* could fall below the smallest tested nonempty panel. Conditional uncertainty used 1,000 shared resamples of the five held-out folds, recomputing the isotonic curve and P₅₀ while holding the original full-panel calibration denominator, rankings and fitted variance components fixed.

### Localization simulations and alternative rankings

Localization simulations reused the 30,000-participant + 1,000-protein geometry. We randomly selected 20, 200 or 1,000 proteins, assigned independent normal coefficients and rescaled the covariate-adjusted protein score to variance 0.05 or 0.20. Independent residual liability completed the age-independent liability variance to one. We generated cumulative binary outcomes as above, using an age coefficient of 0.04 and baseline prevalence of 5%. Each of the six settings contained 100 replicates. We applied the empirical localization procedure, including training-set BLUP ranking, held-out Bivariate REML, isotonic regression and interpolation, using panel sizes below 1,000 and the full-panel anchor.

For comparison, we constructed a greedy oracle benchmark using the known generating protein score and full-cohort covariate-adjusted protein covariance. Starting with no proteins, we successively selected the protein providing the largest additional explained score variance conditional on previously selected proteins. The oracle threshold was the first selected count explaining at least half the generating score variance. We compared this threshold, the number of generating nonzero coefficients and empirical *P₅₀*, and recorded how often empirical *P₅₀* equaled or exceeded the oracle threshold.

As a secondary analysis, we compared BLUP with global elastic-net^105^ ranking using the same outer-fold evaluation framework. We compared *P₅₀* and, secondarily, trapezoidal area under the recovery curve against the fraction of proteins included, restricting comparisons to diseases completed by all compared methods.

### Cross-fitted proteomic prediction

We evaluated full-panel BLUP and a predictor combining selected proteins as fixed effects with the remaining proteome as a random component (BLUP+FE). Prediction used the same five outer folds and cumulative disease statuses C₀ and C₁₀ as localization. Candidate numbers of fixed-effect proteins were 0, 1, 2, 5 and 10.

Within each outer training set, the four remaining fold labels defined inner cross-validation folds. We recalculated rankings within each inner training set, pooled inner held-out predictions and selected the number of fixed-effect proteins maximizing covariate-adjusted prediction *r²*, breaking ties in favor of fewer proteins. We then repeated ranking and model fitting using the entire outer training set and predicted the untouched outer fold.

Selected proteins entered the fixed-effect design. The remaining proteins were residualized for covariates and selected proteins, and their kernel retained the full-panel denominator. We fitted the model using Bivariate REML. Held-out scores combined fixed and random protein contributions. BLUP corresponded to selecting no fixed-effect proteins.

We pooled outer-fold predictions and residualized both prediction scores and C₁₀−C₀ for the default covariates in the evaluation cohort. Observed-scale prediction *r²* was their squared Pearson correlation and was converted to the liability scale using the covariate-aware transformation.

### Published sparse scores

We reconstructed the Carrasco-Zanini^7^ (CZ) scores using published protein weights and disease–protein mappings. Published weights were applied unchanged. Scores were aligned to the same participants, incident phenotype, covariates and liability transformation used for BLUP+FE.

The comparison included 31 scores mapping to 26 diseases. Where multiple scores mapped to one disease, we selected the score with the highest observed prediction *r²* in the evaluation data.

### Prediction incorporating clinical and treatment covariates

Across the 26 CZ-matched diseases, we fitted the clinical baseline in each outer training fold by regressing observed 0–10-year incident disease status on the clinical predictors. We also regressed the BLUP+FE score on those predictors in the same training fold. In the held-out fold, we subtracted the part of the protein score predicted by the clinical variables and added the remainder directly to the clinical prediction. For CZ, we fitted the published protein score and the clinical predictors jointly in each training fold, then applied the fitted model to the held-out fold.

We pooled held-out predictions and calculated total prediction *r²* as the squared Pearson correlation with incident disease status, without further covariate residualization. We converted this quantity to the total liability scale using the same disease-specific marginal interval transformation for all three models, based on disease frequencies at baseline and by year 10 and the observed incident-case fraction. Unlike the covariate-adjusted transformation, this conversion does not condition on the clinical predictors whose predictive contribution is being evaluated. We calculated absolute gains over the clinical baseline and averaged estimates across diseases using incident-case counts as weights.

We estimated standard errors using the 50 shared participant-jackknife deletions, holding fitted scores and selected medication indicators fixed. Within each deletion, we recomputed the correlations, liability multipliers, incident-case weights and paired differences. We used two-sided Wald tests and applied BH correction across the 26 disease-level BLUP+FE versus CZ comparisons.

### Prediction incorporating published polygenic risk scores

We combined proteomic risk scores (PrRS) with published polygenic risk scores (PRS) for hypertension (I10), angina (I20), heart failure (I50), chronic obstructive pulmonary disease (J44) and gout (M10). We used five prespecified PGS Catalog scores: PGS003013 for hypertension^89^, PGS001780 for coronary heart disease as a proxy for angina^90^, and PGS001790, PGS001788 and PGS001789 for heart failure, chronic obstructive pulmonary disease and gout, respectively^91^.

These scores used discovery GWAS excluding UK Biobank and were selected independently of prediction performance in our cohort.

We obtained harmonized GRCh37 scoring files, aligned effect alleles to the available autosomal imputed HapMap3 variants, excluded ambiguous or discordant matches, and calculated weighted allele-dosage sums using PLINK 2. Published variant weights were retained unchanged, and scores were standardized.

We evaluated PRS alone and in combination with BLUP+FE or CZ using the same five outer folds as the primary prediction analyses. For PRS + PrRS, we estimated the PRS and protein score coefficients by linear regression within each outer training set, adjusting for the primary covariates. We used inner cross-validation to generate BLUP+FE scores for these training participants. We pooled predictions from the held-out folds, residualized both the combined score and incident disease status for the primary covariates, and converted their squared Pearson correlation using the covariate-aware liability transformation.

For the clinical-inclusive analysis, we fitted clinical predictors and PRS within each outer training fold. We fitted CZ jointly with these terms. For BLUP+FE, we first subtracted the inner cross-validated protein score from the training outcomes, fitted the clinical and PRS terms to those residual outcomes, and added the held-out BLUP+FE score directly to the resulting prediction. We calculated total *r*² from pooled held-out predictions and observed incident disease status and applied the marginal 0–10-year interval liability transformation to all clinical-inclusive models. Standard errors were obtained from 1,000 shared participant-bootstrap resamples, holding the fitted scores and liability multipliers fixed.

### Cross-population transferability of proteomic risk scores

We evaluated White British–trained predictors in additional populations defined following ref.^92^. White British participants were identified by UK Biobank Data-Field 22006=1. Non-British Europeans comprised participants reporting White ethnicity outside this genetic cluster (Data-Field 21000 codes 1, 1001, 1002 or 1003); South Asians comprised participants reporting Indian, Pakistani or Bangladeshi ethnicity (3001–3003); and Africans comprised participants reporting Black ethnicity (4 or 4001–4003). These definitions combine self-reported ethnicity with the White British genetic-cluster assignment and do not constitute equivalent genetically inferred ancestry assignments.

We applied the primary covariate, protein-missingness, genotype-availability and recorded-death exclusions, removed close relatives using the same kinship threshold, and excluded target participants related to the White British training cohort. Final sample sizes were 31,082 White British, 3,852 non-British European, 568 South Asian and 955 African participants. Target BLUP+FE predictions averaged the scores from the five outer-training models. White British predictions were the original out-of-fold scores.

We evaluated the same 0–10-year incident phenotypes, requiring at least 20 incident cases, 20 non-incident participants and 100 participants per population. Nineteen diseases met these requirements in all four populations; eight also belonged to the 26-disease CZ comparison.

Accuracy was squared correlation after refitting the primary covariate adjustments separately within each population.

### Cross-modality variance components

We compared marginal proteomic disease variance and common-SNP heritability across 125 diseases in the full cohort using separate unbounded bivariate REML models. In the subset with complete metabolomic data (*N* = 14,833), we fitted 10 models across the same diseases using weighted covariance moments^60^. These comprised five single-modality models, four pairwise models combining proteins with each other modality, and one joint model including all five modalities.

Proteins, common SNPs and baseline disease history were represented by similarity matrices. We constructed disease-history kernels from standardized ICD-10 indicators recorded through 183 days after protein measurement, retaining diagnoses present in at least 50 participants and excluding the target disease and diagnoses sharing its parent Phecode group. We modeled metabolomics and additional baseline medication use as fixed-effect blocks. The metabolomic block comprised the first 27 principal components of 168 technically corrected Nightingale biomarkers, capturing 99% of covariate-adjusted metabolomic variation. The medication block excluded indicators used to construct the targeted medication covariates and overlapping aggregate indicators. In the full model, we projected the metabolomic block off the medication block before estimating their contributions.

We projected each similarity matrix off the disease-specific covariates (see above) and normalized it to unit mean diagonal in the residual space. We jointly modeled baseline status and the 0–10-year incident contrast, fitting an unrestricted symmetric two-by-two covariance matrix for each random component (see above). Working covariance weights estimated from single-modality fits were used in the joint models. We accounted for kernel scaling when extracting incident-contrast variances and corrected fixed-block contributions for finite-sample noise. We converted all observed-scale contributions directly to the liability scale using the same disease-specific factor (see above) within the matched cohort.

We summarized retention as the ratio of incident-case-weighted mean components from joint and single-modality models, using the same diseases and weights. For uncertainty, we recomputed the weighted means and retention ratios within shared participant-jackknife deletions (see above). We assessed estimator performance in simulations with known protein and SNP components and by comparing single-modality estimates with bivariate REML in the matched cohort (**Supplementary Fig. 13**).

### Analyses of 0-5 year and 5-10 year intervals to diagnosis

We applied Trivariate REML, as described above, to estimate PDV during years 0–5 and 5–10 using interval-specific liability transformations. We also compared Bivariate and Trivariate REML estimates of the same full 0–10-year incident contrast.

Disease-specific interval PDVs, late-minus-early differences and bias-corrected proteomic correlations used participant-jackknife standard errors. We performed two-sided Wald tests of PDV differences against zero and correlations against zero and one, applying Benjamini–Hochberg correction separately for each family of tests. Incident-case-weighted means and paired differences used the same shared participant deletions, with common 0–10-year incident-case weights across intervals.

For temporal prediction, we constructed early- and late-targeted BLUP+FE scores using the same five-fold nested cross-validation framework. Training models jointly included baseline, early and late disease phenotypes; protein prioritization and model selection targeted the relevant incident interval. Held-out scores were evaluated against early or late incidence using covariate-adjusted squared correlations and the corresponding liability transformations. Participant-jackknife comparisons held fitted scores fixed while recalculating covariate adjustment, liability calibration and incident-case weights.

To examine disease-level heterogeneity, we divided diseases according to whether full-sample PDV decreased or increased between intervals. Within each group, recovery was calculated as the ratio of weighted mean prediction *r²* to weighted mean PDV, using weights proportional to 0–10-year incident-case counts multiplied by the absolute PDV change. For each predictor, we calculated recovery separately for early and late evaluation and averaged these two summaries. Sensitivity to disease composition was assessed by deleting each disease in turn and recomputing the summaries, including relative prediction decline calculated from the ratio of weighted mean late to early *r²*.

### Statistical reporting and reproducibility

Unless otherwise specified, across-disease means were weighted by 0–10-year incident-case counts in the relevant analysis cohort. Matched comparisons used the same diseases and weights. Recovery, retention and relative-change summaries were calculated as ratios of weighted means, using identical disease sets and weights in the numerator and denominator. Pearson correlations across diseases were unweighted unless otherwise specified.

We used shared participant-jackknife deletions or bootstrap resamples as specified for each analysis. Participant-jackknife analyses used 50 fixed groups within each analysis cohort. We deleted the same group across diseases and compared models, retaining the selected covariates and refitting variance-component models unless otherwise specified. We recomputed incident-case weights and aggregate statistics within each resample, including ratios of weighted means. Paired contrasts were calculated within the same resample to preserve covariance between estimates. Tests were two-sided unless otherwise specified. We controlled the false discovery rate at 5% within each specified testing family using Benjamini–Hochberg (BH) correction, with Benjamini–Yekutieli (BY) correction used for covariate selection as described above.

Analyses used R 4.4.2, custom spectral REML routines, GCTA, PLINK 2 and analysis-specific packages, including glmnet and ukbnmr where applicable. Reproduction requires the source protein, covariate, First Occurrence and genotype inputs. Code and data access are described in the availability sections.

## Code Availability

Analysis and figure-generation code is available at https://github.com/kernerg/ProteinDisease. Reproduction requires access to restricted UK Biobank data.

## Data Availability

All data produced in the present work are contained in the manuscript or available online at https://github.com/kernerg/ProteinDisease

## Acknowledgements

We thank members of the Price and Daly laboratories for helpful discussions and data sharing, and the UK Biobank participants for making this research possible. This research was supported by NIH grants R01 HG006399, U01 HG012009, R01 MH101244, R01 MH115676 and R37 MH107649.

## References

1. Lehallier, B. et al. Undulating changes in human plasma proteome profiles across the lifespan. Nat. Med. 25, 1843–1850 (2019).

2. Williams, S. A. et al. Plasma protein patterns as comprehensive indicators of health. Nat. Med. 25, 1851–1857 (2019).

3. Sun, B. B. Plasma proteomic associations with genetics and health in the UK Biobank. Nature 622, 329–338 (2023).

4. You, J. et al. Plasma proteomic profiles predict individual future health risk. Nat. Commun. 14, 7817 (2023).

5. Oh, H. S.-H. Organ aging signatures in the plasma proteome track health and disease. Nature 624, 164–172 (2023).

6. Helgason, H. et al. Evaluation of Large-Scale Proteomics for Prediction of Cardiovascular Events. JAMA 330, 725–735 (2023).

7. Carrasco-Zanini, J. et al. Proteomic signatures improve risk prediction for common and rare diseases. Nat. Med. 30, 2489–2498 (2024).

8. Argentieri, M. A., Xiao, S., Bennett, D., & others. Proteomic aging clock predicts mortality and risk of common age-related diseases in diverse populations. Nat. Med. 30, 2450–2460 (2024).

9. Deng, Y.-T. et al. Atlas of the plasma proteome in health and disease in 53,026 adults. Cell 188, 253–271.e7 (2025).

10. Wray, N. R., Yang, J., Goddard, M. E. & Visscher, P. M. The Genetic Interpretation of Area under the ROC Curve in Genomic Profiling. PLoS Genet. 6, e1000864 (2010).

11. Weissbrod, O., Geiger, D. & Rosset, S. Multikernel linear mixed models for complex phenotype prediction. Genome Res. 26, 969–979 (2016).

12. Zhang, F. et al. OSCA: a tool for omic-data-based complex trait analysis. Genome Biol. 20, 107 (2019).

13. Emilsson, V. et al. Co-regulatory networks of human serum proteins link genetics to disease. Science 361, 769– 773 (2018).

14. Geyer, P. E., et al. Plasma Proteome Profiling to detect and avoid sample-related biases in biomarker studies. EMBO Mol. Med. 11, e10427 (2019).

15. Eldjarn, G. H. et al. Large-scale plasma proteomics comparisons through genetics and disease associations. Nature 622, 348–358 (2023).

16. Carrasco-Zanini, J. et al. Multi-omic prediction of incident type 2 diabetes. Diabetologia 67, 102–112 (2024).

17. Pietzner, M. et al. Machine learning-guided deconvolution of plasma protein levels. Mol. Syst. Biol. 21, 1822– 1844 (2025).

18. Pietzner, M. et al. Nanoparticle-enriched mass spectrometry proteomics in British South Asians identifies links between genetic variants, plasma protein levels and disease risk. Nat. Genet. 58, 1866–1876 (2026).

19. Ganz, P. et al. Development and Validation of a Protein-Based Risk Score for Cardiovascular Outcomes Among Patients With Stable Coronary Heart Disease. JAMA 315, 2532–2541 (2016).

20. Williams, S. A., Ostroff, R., Hinterberg, M. A., & others. A proteomic surrogate for cardiovascular outcomes that is sensitive to multiple mechanisms of change in risk. Sci. Transl. Med. (2022) doi:10.1126/scitranslmed.abj9625.

21. Mazidi, M., Wright, N., Yao, P., & others. Risk prediction of ischemic heart disease using plasma proteomics, conventional risk factors and polygenic scores in Chinese and European adults. Eur. J. Epidemiol. 39, 1229– 1240 (2024).

22. Garg, M. et al. Disease prediction with multi-omics and biomarkers empowers case–control genetic discoveries in the UK Biobank. Nat. Genet. 56, 1821–1831 (2024).

23. Du, J. et al. Multi-omics integration predicts the incidence of 17 diseases in the UK Biobank. Nat. Commun. 17, 6271 (2026).

24. Bueno Álvez, M. A human pan-disease blood atlas of the circulating proteome. Science 390, eadx2678 (2025).

25. Sun, B. B. et al. Genomic atlas of the human plasma proteome. Nature 558, 73–79 (2018).

26. Romanov, N. et al. Disentangling Genetic and Environmental Effects on the Proteotypes of Individuals. Cell 177, 1308–1318.e10 (2019).

27. Corlin, L. & others. Proteomic Signatures of Lifestyle Risk Factors for Cardiovascular Disease: A Cross-Sectional Analysis of the Plasma Proteome in the Framingham Heart Study. J. Am. Heart Assoc. 10, e018020 (2021).

28. Ferkingstad, E. et al. Large-scale integration of the plasma proteome with genetics and disease. Nat. Genet. 53, 1712–1721 (2021).

29. Hillary, R. F. et al. Systematic discovery of gene-environment interactions underlying the human plasma proteome in UK Biobank. Nat. Commun. 15, 7346 (2024).

30. Dordevic, N. & others. Extensive modulation of the circulating blood proteome by hormonal contraceptive use across two population studies. Commun. Med. 5, 131 (2025).

31. Ritchie, S. C. & others. Integrative analysis of the plasma proteome and polygenic risk of cardiometabolic diseases. Nat. Metab. (2021) doi:10.1038/s42255-021-00478-5.

32. Pietzner, M. Mapping the proteo-genomic convergence of human diseases. Science 374, eabj1541 (2021).

33. Xu, Y., Ritchie, S. C., Liang, Y., & others. An atlas of genetic scores to predict multi-omic traits. Nature 616, 123–131 (2023).

34. Wittich, H. et al. Transcriptome-wide association study of the plasma proteome reveals cis and trans regulatory mechanisms underlying complex traits. Am. J. Hum. Genet. 111, 445–455 (2024).

35. Loesch, D. P. et al. Identification of plasma proteomic markers underlying polygenic risk of type 2 diabetes and related comorbidities. Nat. Commun. 16, 2124 (2025).

36. Dutta, D. et al. Polygenic risk scores and plasma proteomics identify cancer-related proteins and trans-regulated protein networks. Cell Genomics 6, 101322 (2026).

37. Ma, Q., Cai, Y., He, C., Li, Y., & others. Genetic profiling of the circulating proteome in common diseases suggests causal proteins and improves risk prediction. Nat. Commun. (2026) doi:10.1038/s41467-025-67238-x.

38. Maretty, L. et al. Proteomic changes upon treatment with semaglutide in individuals with obesity. Nat. Med. 31, 267–277 (2025).

39. Kachuri, L., Hoffmann, T. J., Jiang, Y., & others. Genetically adjusted PSA levels for prostate cancer screening. Nat. Med. 29, 1412–1423 (2023).

40. Fusco, D. et al. Removing genetic effects on plasma proteins enhances their utility as disease biomarkers. (2025) doi:10.1101/2025.10.14.25337894.

41. Tsuo, K. et al. Proteomic prediction of disease largely reflects environmental risk exposure. (2025) doi:10.1101/2025.08.27.25334571.

42. Gadd, D. A. et al. Blood protein assessment of leading incident diseases and mortality in the UK Biobank. Nat. Aging 4, 939–948 (2024).

43. Woerner, J. et al. Plasma protein-based and polygenic risk scores serve complementary roles in predicting inflammatory bowel disease. Pac. Symp. Biocomput. 30, 522–534 (2025).

44. Luo, Y. et al. AI-based multiomics profiling reveals complementary omics contributions to personalized prediction of cardiovascular disease. Nat. Commun. 17, 2269 (2026).

45. Lindbohm, J. V., Mars, N., Walker, K. A., & others. Plasma proteins, cognitive decline, and 20-year risk of dementia in the Whitehall II and Atherosclerosis Risk in Communities studies. Alzheimers Dement. 18, 612–624 (2022).

46. Papier, K., Atkins, J. R., Tong, T. Y. N., & others. Identifying proteomic risk factors for cancer using prospective and exome analyses of 1463 circulating proteins and risk of 19 cancers in the UK Biobank. Nat. Commun. 15, 4010 (2024).

47. Guo, Y., You, J., Zhang, Y., & others. Plasma proteomic profiles predict future dementia in healthy adults. *Nat*. Aging 4, 247–260 (2024).

48. Yarmolinsky, J. et al. Population-scale plasma proteomics reveals pre-diagnostic biomarkers and shared pathways of cancer risk across 25 cancers. (2026) doi:10.64898/2026.09.22.26363676.

49. Falconer, D. S. The inheritance of liability to diseases with variable age of onset, with particular reference to diabetes mellitus. Ann. Hum. Genet. 31, 1–20 (1967).

50. Zaitlen, N. et al. Informed Conditioning on Clinical Covariates Increases Power in Case-Control Association Studies. PLoS Genet. 8, e1003032 (2012).

51. Jiang, X., Holmes, C. & McVean, G. The impact of age on genetic risk for common diseases. PLOS Genet. 17, e1009723 (2021).

52. Jiang, X. et al. Exposure accumulation drives age-dependent disease architectures and polygenic risk scores. medRxiv (2025) doi:10.1101/2025.08.29.25334745.

53. Bulik-Sullivan, B. & others. An atlas of genetic correlations across human diseases and traits. Nat. Genet. 47, 1236–1241 (2015).

54. Schizophrenia Working Group of the Psychiatric Genomics Consortium et al. LD Score regression distinguishes confounding from polygenicity in genome-wide association studies. Nat. Genet. 47, 291–295 (2015).

55. Zhao, Y. et al. Pleiotropic shared heritability quantifies the shared genetic variance of common diseases. Nat. Genet. 58, 1248–1257 (2026).

56. Yang, J. et al. Common SNPs explain a large proportion of the heritability for human height. Nat. Genet. 42, 565–569 (2010).

57. Liu, H. et al. Predicting COVID-19 hospitalisation and common disease risk from comorbid diagnoses in 13 million individuals. medRxiv (2026) doi:10.64898/2026.08.27.26361302.

58. Ritchie, S. C. et al. Combined clinical, metabolomic, and polygenic scores for cardiovascular risk prediction. Eur. Heart J. 47, 1861–1873 (2025).

59. Kiiskinen, T. et al. Genetic predictors of lifelong medication-use patterns in cardiometabolic diseases. Nat. Med. 29, 209–218 (2023).

60. Pazokitoroudi, A. et al. A scalable and robust variance components method reveals insights into the architecture of gene-environment interactions underlying complex traits. Am. J. Hum. Genet. 111, 1462–1480 (2024).

61. Lee, S. H., Wray, N. R., Goddard, M. E. & Visscher, P. M. Estimating Missing Heritability for Disease from Genome-wide Association Studies. Am. J. Hum. Genet. 88, 294–305 (2011).

62. Lippert, C. et al. FaST linear mixed models for genome-wide association studies. Nat. Methods 8, 833–835 (2011).

63. Zhang, Y., Qi, G., Park, J.-H. & Chatterjee, N. Estimation of complex effect-size distributions using summary-level statistics from genome-wide association studies across 32 complex traits. Nat. Genet. 50, 1318–1326 (2018).

64. O’Connor, L. J. et al. Extreme Polygenicity of Complex Traits Is Explained by Negative Selection. Am. J. Hum. Genet. 105, 456–476 (2019).

65. O’Connor, L. J. The distribution of common-variant effect sizes. Nat. Genet. 53, 1243–1249 (2021).

66. Weissbrod, O. et al. Functionally informed fine-mapping and polygenic localization of complex trait heritability. Nat. Genet. 52, 1355–1363 (2020).

67. Vilhjálmsson, B. J. et al. Modeling Linkage Disequilibrium Increases Accuracy of Polygenic Risk Scores. Am. J. Hum. Genet. 97, 576–592 (2015).

68. Lee, S. H., Goddard, M. E., Wray, N. R. & Visscher, P. M. A Better Coefficient of Determination for Genetic Profile Analysis. Genet. Epidemiol. 36, 214–224 (2012).

69. Altshuler, D. M. et al. Integrating common and rare genetic variation in diverse human populations. Nature 467, 52–58 (2010).

70. Shuey, M. M. et al. Next-generation phenotyping: introducing phecodeX for enhanced discovery research in medical phenomics. Bioinformatics 39, btad655 (2023).

71. Garber, J. R. et al. Clinical Practice Guidelines for Hypothyroidism in Adults: Cosponsored by the American Association of Clinical Endocrinologists and the American Thyroid Association. Thyroid 22, 1200–1235 (2012).

72. Choquet, H. et al. A multiethnic genome-wide association study of primary open-angle glaucoma identifies novel risk loci. Nat. Commun. 9, 2278 (2018).

73. Nalls, M. A. et al. Identification of novel risk loci, causal insights, and heritable risk for Parkinson’s disease: a meta-analysis of genome-wide association studies. Lancet Neurol. 18, 1091–1102 (2019).

74. Durvasula, A. & Price, A. L. Distinct explanations underlie gene-environment interactions in the UK Biobank. Am. J. Hum. Genet. 112, 644–658 (2025).

75. de los Campos, G., Gianola, D. & Allison, D. B. Predicting genetic predisposition in humans: the promise of whole-genome markers. Nat. Rev. Genet. 11, 880–886 (2010).

76. He, X.-Y. et al. Genetic associations of protein-coding variants in venous thromboembolism. Nat. Commun. 15, 2819 (2024).

77. Brunkow, M. E. et al. Bone dysplasia sclerosteosis results from loss of the SOST gene product, a novel cystine knot-containing protein. Am. J. Hum. Genet. 68, 577–589 (2001).

78. Estrada, K. et al. Genome-wide meta-analysis identifies 56 bone mineral density loci and reveals 14 loci associated with risk of fracture. Nat. Genet. 44, 491–501 (2012).

79. Humphreys, B. D. et al. Chronic epithelial kidney injury molecule-1 expression causes murine kidney fibrosis. J. Clin. Invest. 123, 4023–4035 (2013).

80. Sabbisetti, V. S. et al. Blood kidney injury molecule-1 is a biomarker of acute and chronic kidney injury and predicts progression to ESRD in type I diabetes. J. Am. Soc. Nephrol. JASN 25, 2177–2186 (2014).

81. Patton, K. K. et al. N-terminal pro-B-type natriuretic peptide is a major predictor of the development of atrial fibrillation: the Cardiovascular Health Study. Circulation 120, 1768–1774 (2009).

82. Coll, A. P. et al. GDF15 mediates the effects of metformin on body weight and energy balance. Nature 578, 444– 448 (2020).

83. Pregun, I. et al. Effect of proton-pump inhibitor therapy on serum chromogranin a level. Digestion 84, 22–28 (2011).

84. Mosli, H. H., Dennis, A., Kocha, W., Asher, L. J. & Van Uum, S. H. M. Effect of short-term proton pump inhibitor treatment and its discontinuation on chromogranin A in healthy subjects. J. Clin. Endocrinol. Metab. 97, E1731–1735 (2012).

85. Woerner, J. et al. Large-scale evaluation of proteomic and polygenic risk scores reveals complementary contributions to incident disease prediction. (2025) doi:10.1101/2025.07.10.25331242.

86. Golan, D. & Rosset, S. Effective Genetic-Risk Prediction Using Mixed Models. Am. J. Hum. Genet. 95, 383–393 (2014).

87. Wray, N. R. et al. Pitfalls of predicting complex traits from SNPs. Nat. Rev. Genet. 14, 507–515 (2013).

88. Zeng, J. & Visscher, P. M. Harnessing functional annotation to improve the accuracy and transferability of polygenic scores. Nat. Rev. Genet. 26, 805–806 (2025).

89. Ma, Y., Patil, S., Zhou, X., Mukherjee, B. & Fritsche, L. G. ExPRSweb: An online repository with polygenic risk scores for common health-related exposures. Am. J. Hum. Genet. 109, 1742–1760 (2022).

90. Tamlander, M., Mars, N., Pirinen, M., Widén, E. & Ripatti, S. Integration of questionnaire-based risk factors improves polygenic risk scores for human coronary heart disease and type 2 diabetes. *Commun*. Biol. 5, 158 (2022).

91. Wang, Y. et al. Global Biobank analyses provide lessons for developing polygenic risk scores across diverse cohorts. Cell Genomics 3, (2023).

92. Hujoel, M. L. A., Loh, P.-R., Neale, B. M. & Price, A. L. Incorporating family history of disease improves polygenic risk scores in diverse populations. Cell Genomics 2, (2022).

93. Carrasco-Zanini, J. & others. Mapping biological influences on the human plasma proteome beyond the genome. Nat. Metab. 6, 2010–2023 (2024).

94. Carrasco-Zanini, J. et al. Proteomic prediction of diverse incident diseases: a machine learning-guided biomarker discovery study using data from a prospective cohort study. *Lancet Digit*. Health 6, e470–e479 (2024).

95. Smith, A., Elliott, P., Mayr, M., Dehghan, A. & Tzoulaki, I. Proteomic risk scores for predicting common diseases using linear and neural network models in the UK biobank. Sci. Rep. 15, 20520 (2025).

96. Pu, F. et al. Atlas of genetic architecture and exploratory temporal interaction networks of plasma protein-based organ and system aging. Nat. Commun. 17, 10666 (2026).

97. Haslam, D. E. et al. Stability and reproducibility of proteomic profiles in epidemiological studies: comparing the Olink and SOMAscan platforms. PROTEOMICS 22, 2100170 (2022).

98. Jiang, X. et al. Distinguishing environmental variance from measurement noise in plasma protein levels prioritizes proteins relevant to biology and disease. in (The American Society of Human Genetics, Montréal, Québec, Canada, 2026).

99. Parsa, S. J. et al. Generalizability of proteomic risk prediction across biobanks reveals dependence on phenotype definitions. 2026.10.01.26364038 Preprint at 10.64898/2026.10.01.26364038 (2026).

100. van der Vaart, A. W. Asymptotic Statistics. (Cambridge University Press, 1998). doi:10.1017/CBO9780511802256.

101. Chang, C. C. et al. Second-generation PLINK: rising to the challenge of larger and richer datasets. GigaScience 4, s13742–015-0047–8 (2015).

102. The UniProt Consortium. UniProt: the Universal Protein Knowledgebase in 2025. Nucleic Acids Res. 53, D609–D617 (2025).

103. Buniello, A. et al. Open Targets Platform: facilitating therapeutic hypotheses building in drug discovery. Nucleic Acids Res. 53, D1467–D1475 (2025).

104. de Leeuw, J., Hornik, K. & Mair, P. Isotone Optimization in R: Pool-Adjacent-Violators Algorithm (PAVA) and Active Set Methods. J. Stat. Softw. 32, 1–24 (2010).

105. Zou, H. & Hastie, T. Regularization and Variable Selection Via the Elastic Net. J. R. Stat. Soc. Ser. B Stat. Methodol. 67, 301–320 (2005).

