## Supplemental Figures for "The architecture of plasma proteomic information about future disease"

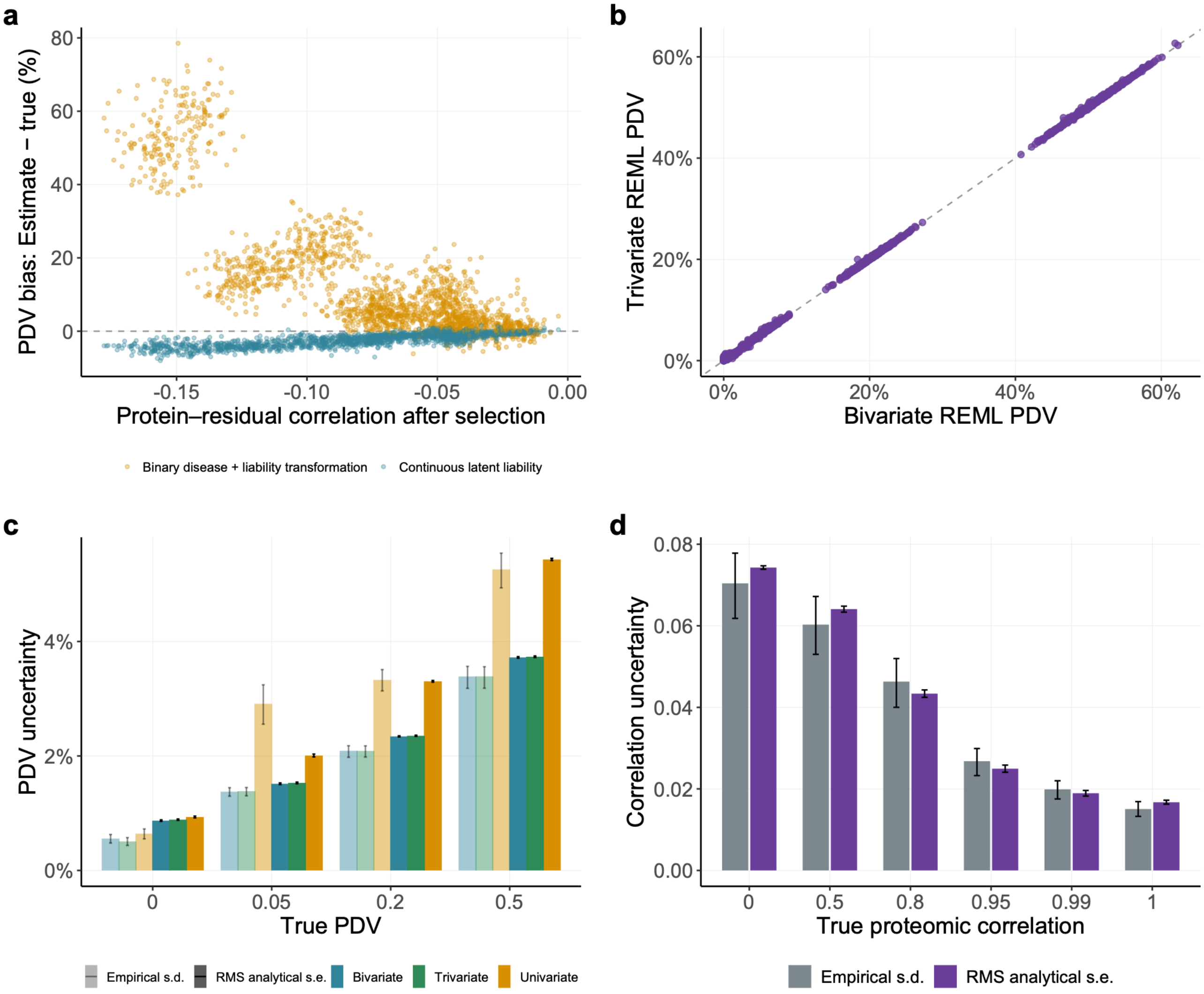



**Supplementary Figure 1 | Simulation diagnostics for proteomic disease variance and cross-interval correlation**

**a,** Bias (estimate − true) in PDV after excluding prevalent cases in Univariate REML, plotted against the induced correlation between protein-associated and residual liabilities among baseline-disease-free individuals. Simulations comprised 18 settings varying true PDV, baseline prevalence and the age effect, with 100 replicates per setting (**Methods**). Points show analyses of binary incident phenotypes followed by liability conversion (yellow) or continuous latent liability directly (teal).

**b,** Bivariate and trivariate REML estimates of 0–10-year PDV from 2,400 simulated datasets: 100 replicates for each of 24 settings varying true PDV, baseline prevalence and the age effect (**Methods**).

**c,** Empirical standard deviation of PDV estimates and root-mean-square (RMS) analytical REML standard error, stratified by true PDV and estimator. Simulations comprised 26 settings with 100 replicates each: six settings each at PDV = 0%, 5% and 50%, and eight at 20%, including two additional settings with sparse protein effects (**Methods**).

**d,** Empirical standard deviation and RMS analytical standard error for the ascertainment-bias-corrected proteomic correlation estimator, using 100 replicates at each true correlation of 0, 0.5, 0.8, 0.95, 0.99 and 1 (600 datasets) (**Methods**). Analytical standard errors condition on fitted probability calibration and liability scales.

Error bars in **c–d** show 95% Monte Carlo intervals for the displayed uncertainty measures.

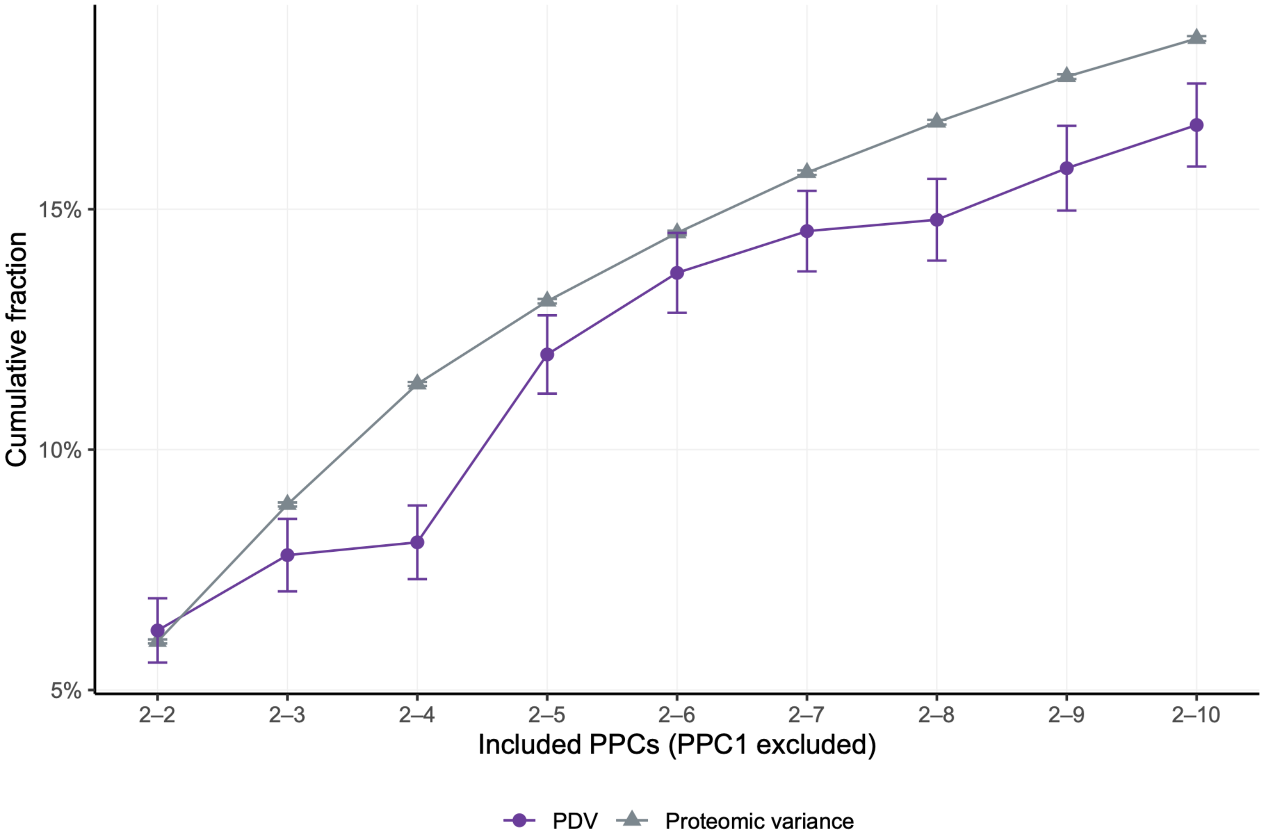


**Supplementary Figure 2 | Cumulative contributions of proteomic axes after excluding PPC1**

Cumulative fractions of total proteomic variance and incident-case-weighted mean PDV explained by PPC2 through PPC10, excluding PPC1 from the numerators but retaining the original full-proteome denominators. Error bars indicate ±1 participant-jackknife s.e.

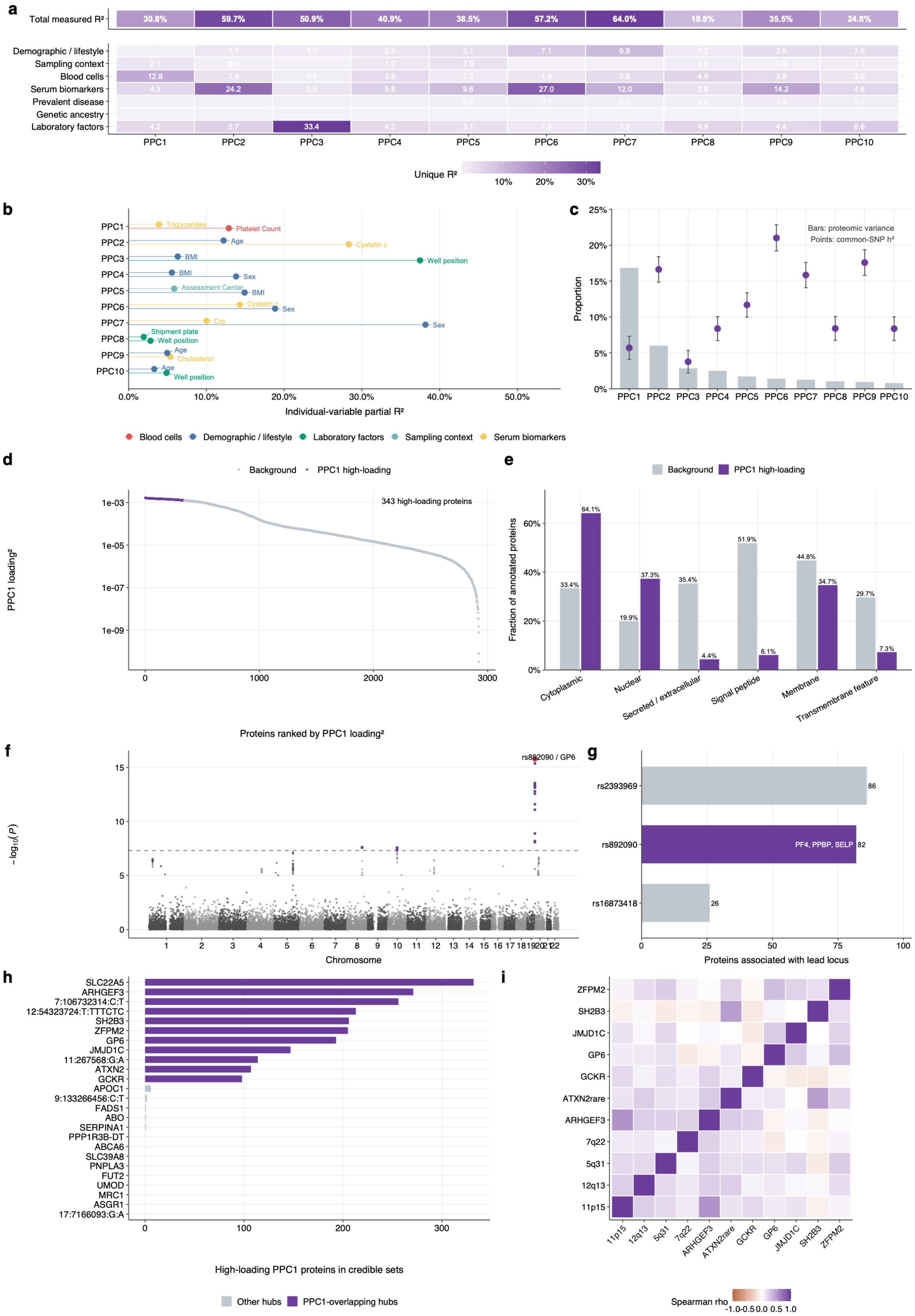

a
Total measured $R^2$ 30.8% 59.7% 50.9% 40.9% 38.5% 57.2% 64.0% 18.8% 35.5% 24.8%
Demographic / lifestyle 1.7 1.3 2.3 3.1 7.1 9.8 1.2 3.6 3.6
Sampling context 2.1 0.4 1.7 2.6 0.9 0.6 1.1
Blood cells 12.8 2.8 0.8 3.8 1.3 1.9 3.8 4.9 3.8 2.0
Serum biomarkers 4.3 24.2 2.5 5.8 9.6 27.0 12.0 2.8 14.2 4.8
Prevalent disease 0.6 0.7 0.5 0.6 1.2 0.7
Genetic ancestry
Laboratory factors 4.2 5.7 33.4 4.2 3.1 1.8 1.9 4.9 4.4 6.6
PPC1 PPC2 PPC3 PPC4 PPC5 PPC6 PPC7 PPC8 PPC9 PPC10
Unique $R^2$ 10% 20% 30%
b
PPC1 Triglycerides Platelet Count
PPC2 Age Cystatin c
PPC3 BMI Well position
PPC4 BMI Sex
PPC5 Assessment Center BMI
PPC6 Cystatin c Sex
PPC7 Crp Sex
PPC8 Shipment plate Well position
PPC9 Age Cholesterol
PPC10 Age Well position
0.0% 10.0% 20.0% 30.0% 40.0% 50.0%
Individual-variable partial $R^2$
Blood cells
Demographic / lifestyle
Laboratory factors
Sampling context
Serum biomarkers
c
Proportion
25% 20% 15% 10% 5% 0%
Bars: proteomic variance
Points: common-SNP $h^2$
PPC1 PPC2 PPC3 PPC4 PPC5 PPC6 PPC7 PPC8 PPC9 PPC10
d
Background
PPC1 high-loading
343 high-loading proteins
PPC1 $loading^2$
1e-03 1e-05 1e-07 1e-09
0 1000 2000 3000
Proteins ranked by PPC1 $loading^2$
e
Background
PPC1 high-loading
Fraction of annotated proteins
60% 40% 20% 0%
Cytoplasmic 33.4% 64.1%
Nuclear 19.9% 37.3%
Secreted / extracellular 35.4% 4.4%
Signal peptide 51.9% 6.1%
Membrane 44.8% 34.7%
Transmembrane feature 29.7% 7.3%
f
$-\log_{10}(P)$
15 10 5 0
rs892090 / GP6
1 2 3 4 5 6 7 8 9 10 11 12 13 14 15 16 17 18 19 20 21 22
Chromosome
g
rs2393969 86
rs892090 PF4, PPBP, SELP 82
rs16873418 26
0 25 50 75 100
Proteins associated with lead locus
h
SLC22A5
ARHGEF3
7:106732314:C:T
12:54323724:T:TTTCTC
SH2B3
ZFPM2
GP6
JMJD1C
11:267568:G:A
ATXN2
GCKR
APOC1
9:133266456:C:T
FADS1
ABO
SERPINA1
PPP1R3B-DT
ABCA6
SLC39A8
PNPLA3
FUT2
UMOD
MRC1
ASGR1
17:7166093:G:A
0 100 200 300
High-loading PPC1 proteins in credible sets
Other hubs
PPC1-overlapping hubs
i
ZFPM2
SH2B3
JMJD1C
GP6
GCKR
ATXN2rare
ARHGEF3
7q22
5q31
12q13
11p15
11p15 12q13 5q31 7q22 ARHGEF3 ATXN2rare GCKR GP6 JMJD1C SH2B3 ZFPM2
Spearman rho
-1.0 -0.5 0.0 0.5 1.0

### Supplementary Figure 3 | Measured and genetic correlates of the leading proteomic axes

**a,** Total variance explained in PPC1–PPC10 by seven covariate blocks and each block’s unique contribution (heatmap), defined as the decrease in ordinary model $r^2$ when that block is removed. Blocks comprise demographics/lifestyle (age, sex, BMI, smoking and alcohol status); sampling context (assessment centre, year, weekday and seasonal sine/cosine terms); blood cells (22 measures of blood-cell counts, haemoglobin, haematocrit, red-cell and platelet indices, and reticulocyte measures); serum biomarkers (16 measures: alkaline phosphatase, ALT, AST, GGT, apolipoprotein B, cholesterol, LDL, triglycerides, urea, creatinine, cystatin C, CRP, HbA1c, IGF1, bilirubin and urate); prevalent disease (151 baseline ICD-10 disease indicators); genetic ancestry (20 genetic principal components); and laboratory factors (shipment plate and batch, well position, four panel-specific processing dates, and collection-to-first/last-assay intervals).

**b,** The two strongest individual measured correlates of each PPC, ranked by partial $r^2$. Variables outside the demographic/lifestyle and ancestry blocks are tested conditional on those two blocks.

**c,** Common-SNP heritability of each PPC (points; ±1.96 analytical standard errors), alongside its fraction of total measured proteomic variance (bars).

**d,** Squared PPC1 loadings across all 2,923 proteins, ordered from largest to smallest. The 343 high-loading proteins are highlighted.

**e,** Fractions of high-loading and background proteins with the indicated subcellular or secretion-related annotations. Annotation categories can overlap.

**f,** PPC1 genome-wide association results. The dashed line marks $p=5\times10^{-8}$; rs892090 near *GP6* is highlighted.

**g,** Numbers of distinct pQTL target genes linked to PPC1 lead loci.

**h,** Overlap of the 343 high-loading proteins, accounting for half of PPC1’s total squared loading, with 25 hub signals identified from published UKB-PPP pQTL credible sets (Sun et al., 2023). Each representative hub variant belongs to credible sets for more than 100 proteins.

**i,** Pairwise Spearman correlations of the 11 hubs’ protein-effect profiles after removing their PPC1-aligned components.

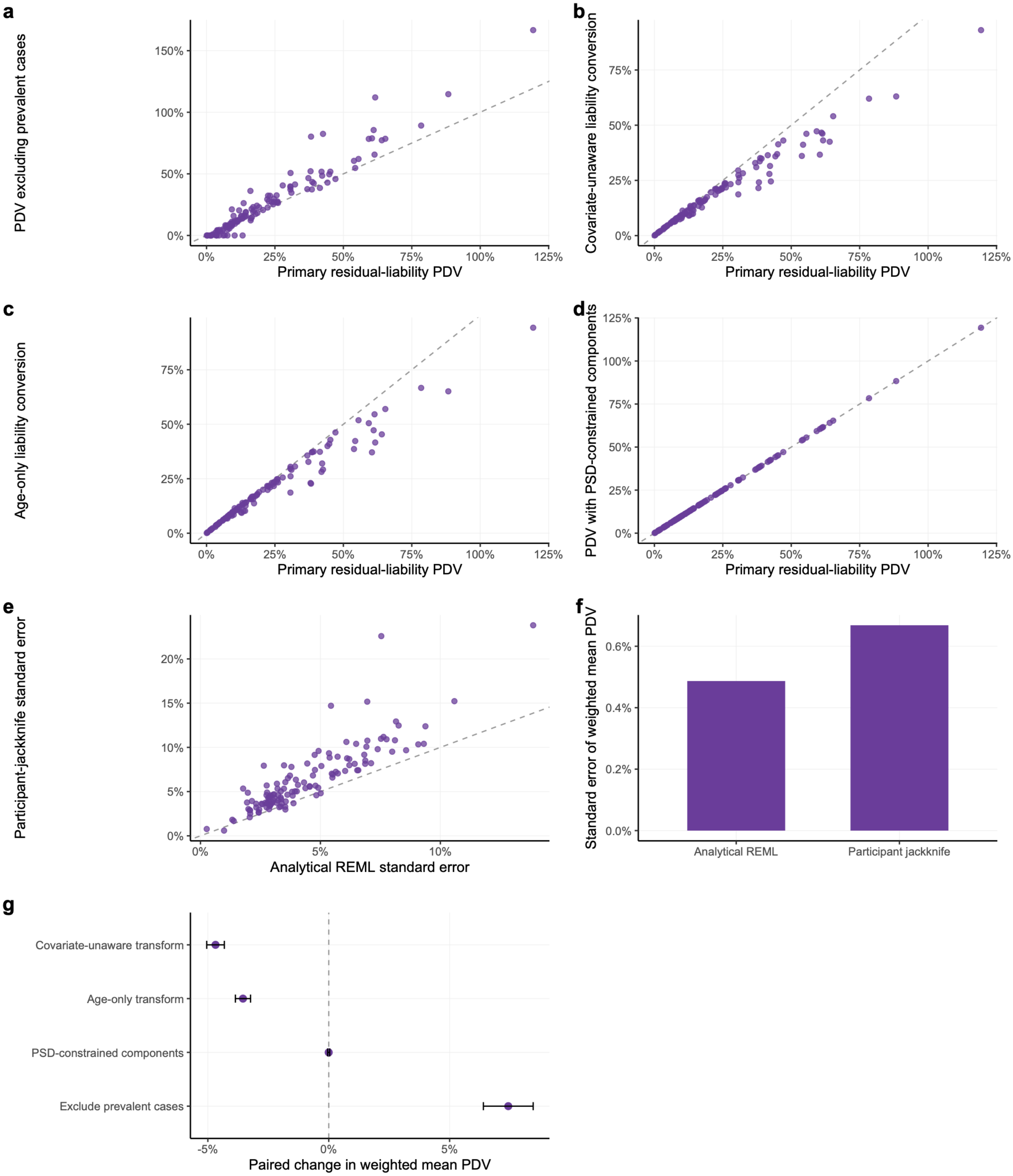


**Supplementary Figure 4 | Robustness of PDV estimation to modeling and inference choices**

**a–d,** Disease-level residual-liability PDV under the primary design (Bivariate REML) versus analyses excluding prevalent cases (Univariate REML excluding prevalent cases) (a), using a covariate-unaware liability transformation (b), using an age-only liability transformation (c), or constraining fitted covariance components to be positive semidefinite (d). In **b–c**, the REML model retains the primary fixed-effect covariates; only the observed-to-liability conversion changes.

**e,** Analytical REML versus participant-jackknife standard errors for individual diseases.

**f,** Standard errors of the incident-case-weighted mean PDV. The analytical calculation assumes independence across diseases; the participant jackknife retains their dependence.

**g,** Paired changes in incident-case-weighted mean PDV relative to the primary model for the four alternatives in **a–d**. Points show differences; error bars show $\pm 1.96$ paired participant-jackknife standard errors.

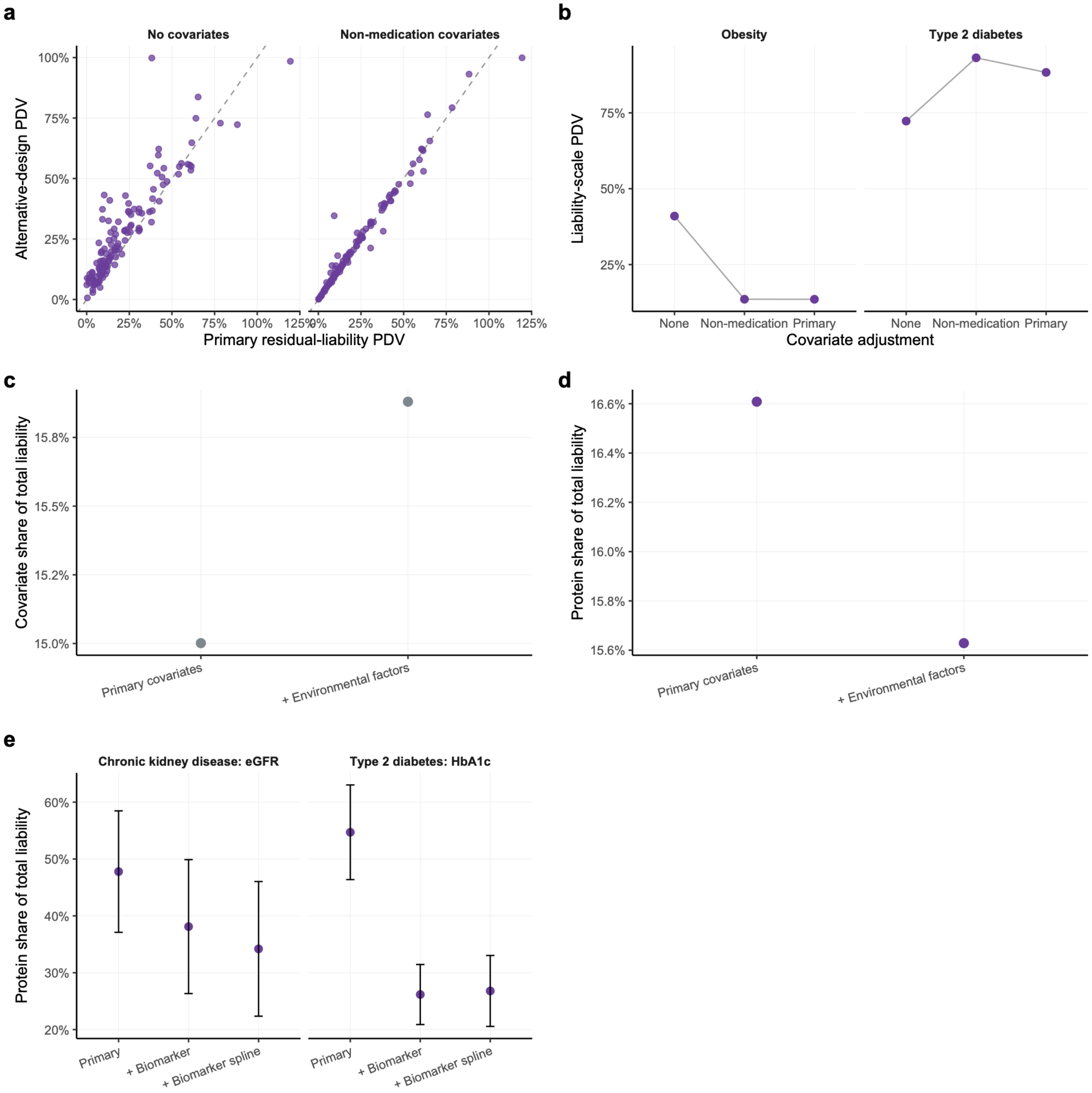


**Supplementary Figure 5 | Clinical and environmental information associated with proteomic disease variance**

**a,** Primary (Bivariate REML) PDV estimates versus estimates obtained without covariate adjustment or with non-medication covariates only, across all 125 diseases. The primary model retains the primary fixed-effect covariates. Each PDV is relative to its own residual liability variance; the no-covariate design is relative to total liability.

**b,** PDV for obesity and type 2 diabetes under no adjustment, non-medication adjustment and the primary design including disease-specific targeted medications.

**c–d,** Incident-case-weighted contributions of covariates (c) and proteins (d) to total liability before and after adding nine extra environmental/lifestyle variables, covering physical activity, deprivation, television viewing, napping, sleeplessness, wheat avoidance, dietary patterns, alcohol frequency and air pollution. Both conditions use the same 122 diseases, excluding three with threshold-model separation, and the same disease weights. The primary design already includes smoking and alcohol-drinking status; the additional alcohol term measures frequency.

**e,** Protein-associated total-liability components before and after additional adjustment for baseline HbA1c in type 2 diabetes (N=29,729) or creatinine-based eGFR in chronic kidney disease (N=29,645). Linear and three-degree-of-freedom natural-spline specifications are shown. Identical complete-case participants are retained across designs within each disease. Both protein measurements and phenotypes are adjusted, and liability calibration is refitted. Error bars show ±1.96 participant-jackknife standard errors.

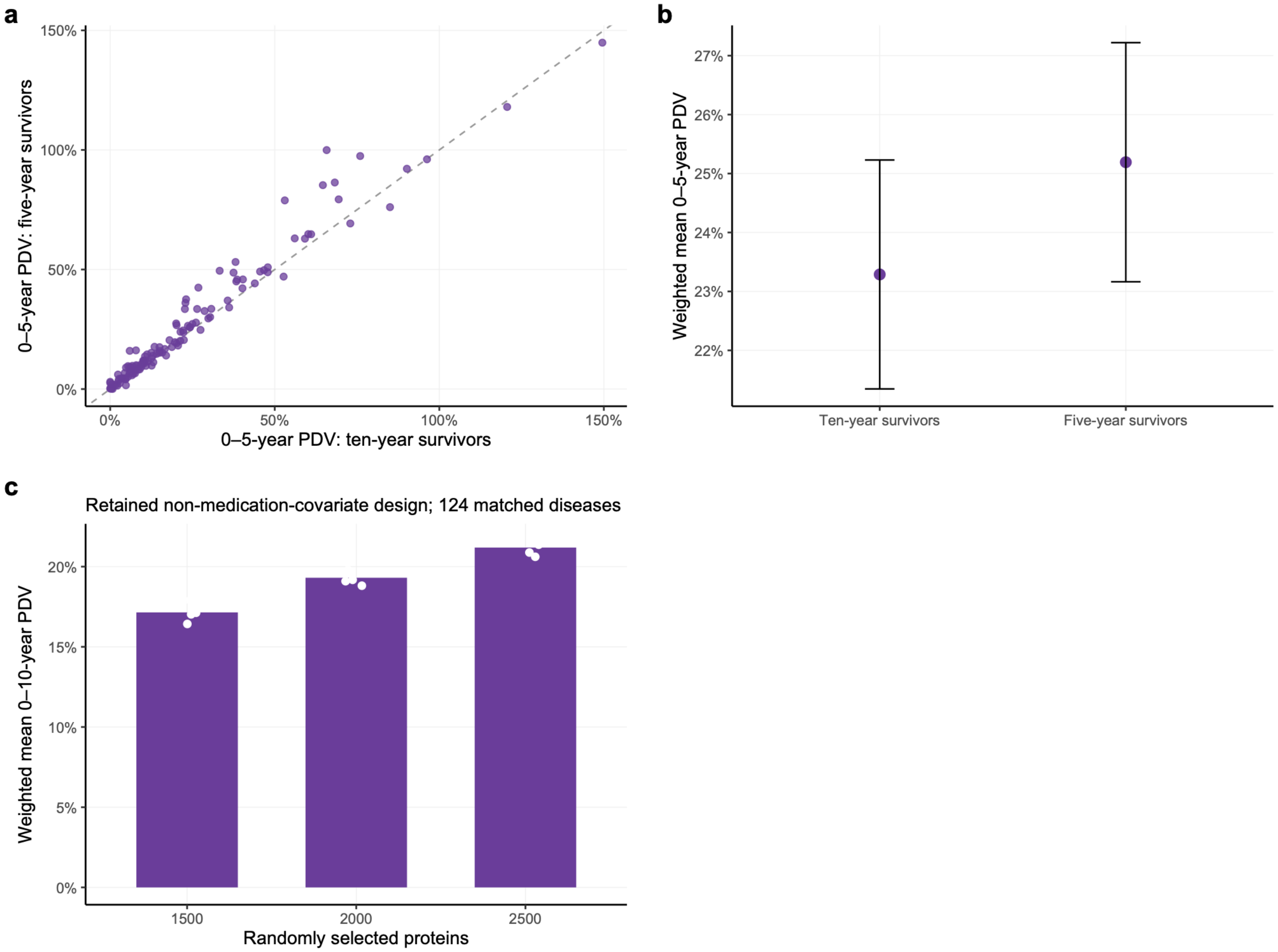


**Supplementary Figure 6 | Sensitivity of PDV to survival requirements and protein coverage**

**a,** Disease-specific 0–5-year PDV among 31,082 participants surviving ten years versus 32,360 surviving at least five years, including 1,278 who died during years 5–10. Both cohorts are analyzed using the same bivariate 0-5y-interval estimator, covariate definitions and calibration procedure.

**b,** Incident-case-weighted mean 0–5-year PDV in the two cohorts. Error bars show ±1.96 participant-jackknife standard errors.

**c,** PDV from five random panels at each of 1,500, 2,000 and 2,500 proteins. White points show panel-specific incident-case-weighted means; bars show their average.

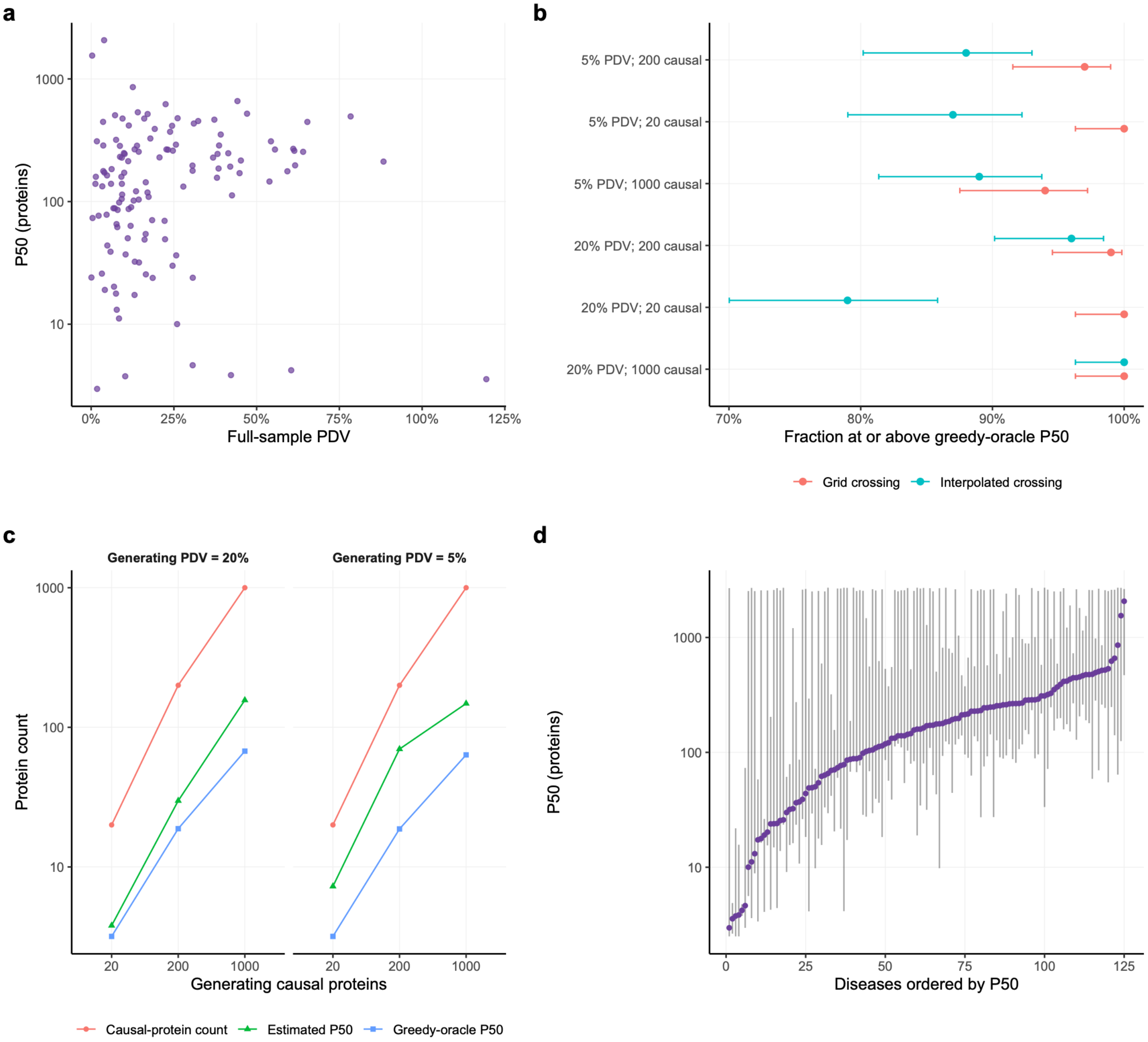


**Supplementary Figure 7 | Validation and uncertainty of proteomic localization estimates**

**a,** Full-sample PDV versus $P_{50}$ across 125 diseases. The $P_{50}$ axis is logarithmic.

**b,** Fractions of 100 simulation replicates per setting in which the grid-crossing or interpolated estimate is at least as large as the greedy-oracle $P_{50}$. The oracle uses the generating true effects to prioritize proteins. Error bars show 95% binomial intervals.

**c,** Generating true causal-protein counts and estimated or oracle localization counts, stratified by generating PDV. The logarithmic axis highlights the distinction between the number of causal proteins and the number needed to recover a given fraction of the proteomic component.

**d,** $P_{50}$ estimates for the 125 diseases ordered by their point estimates. Lines show 95% percentile intervals from 1,000 shared held-out-fold bootstrap resamples, conditional on the fitted rankings, models and calibrations.

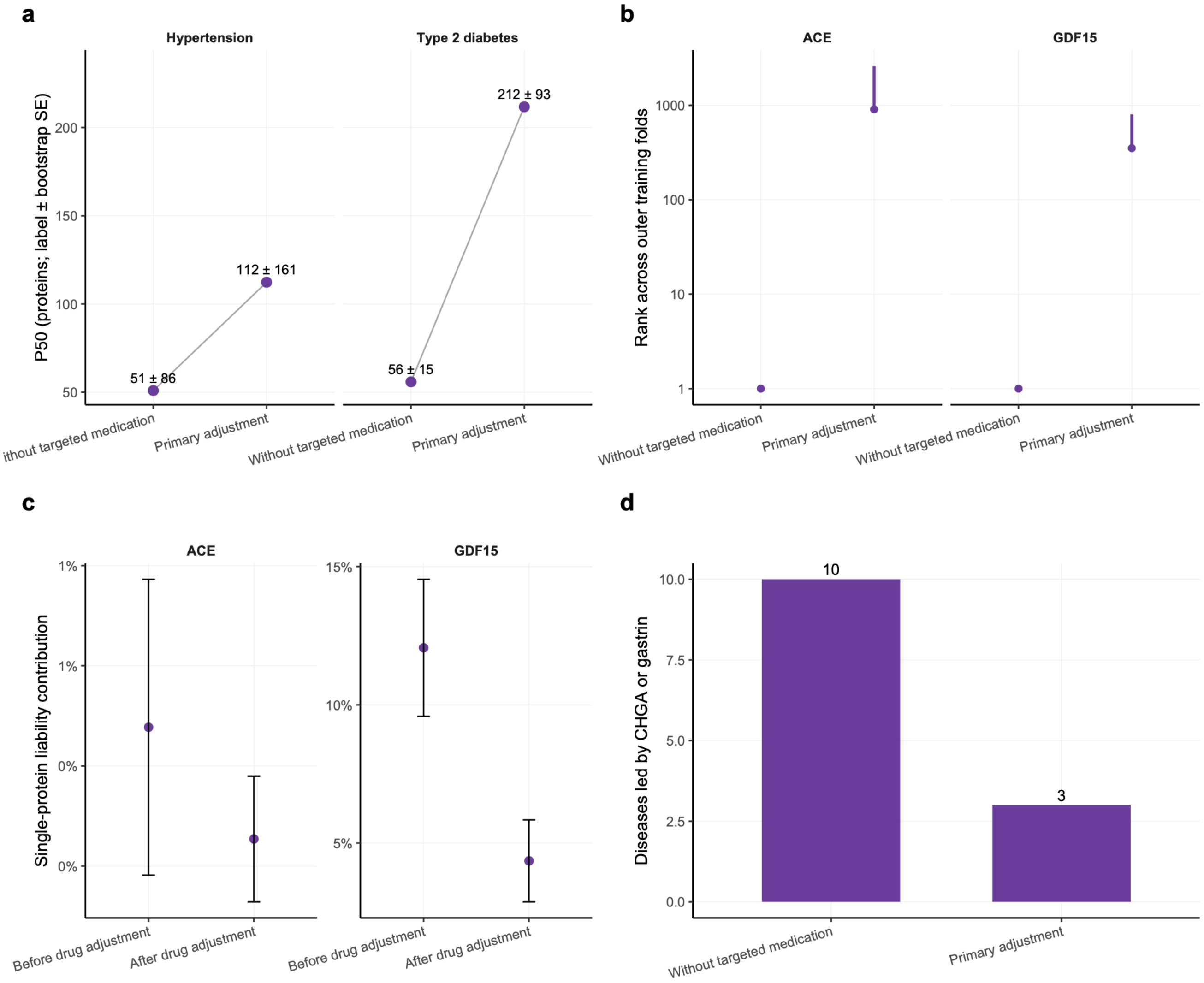



**Supplementary Figure 8 | Effects of medication adjustment on protein rankings and localization**

**a,** $P_{50}$ estimates for hypertension and type 2 diabetes before targeted-medication adjustment. Labels show the point estimate ± its reported held-out-fold bootstrap standard error.

**b,** Ranks of ACE for hypertension and of GDF15 for type 2 diabetes across the five outer training folds. Each is ranked first in all folds without targeted-medication adjustment; lines span the minimum to maximum ranks under the primary design. The rank axis is logarithmic.

**c,** Fitted single-protein liability contributions before and after adjustment for metformin (GDF15/type 2 diabetes) or ACE-inhibitor exposure (ACE/hypertension). This retained individual-drug sensitivity uses its original covariates and liability normalization and is distinct from the pooled targeted-medication design in panels a and b. Error bars show ±1.96 participant-jackknife standard errors.

**d,** Numbers of diseases for which CHGA or gastrin is the leading protein in all five folds, before targeted-medication adjustment and under the primary design.

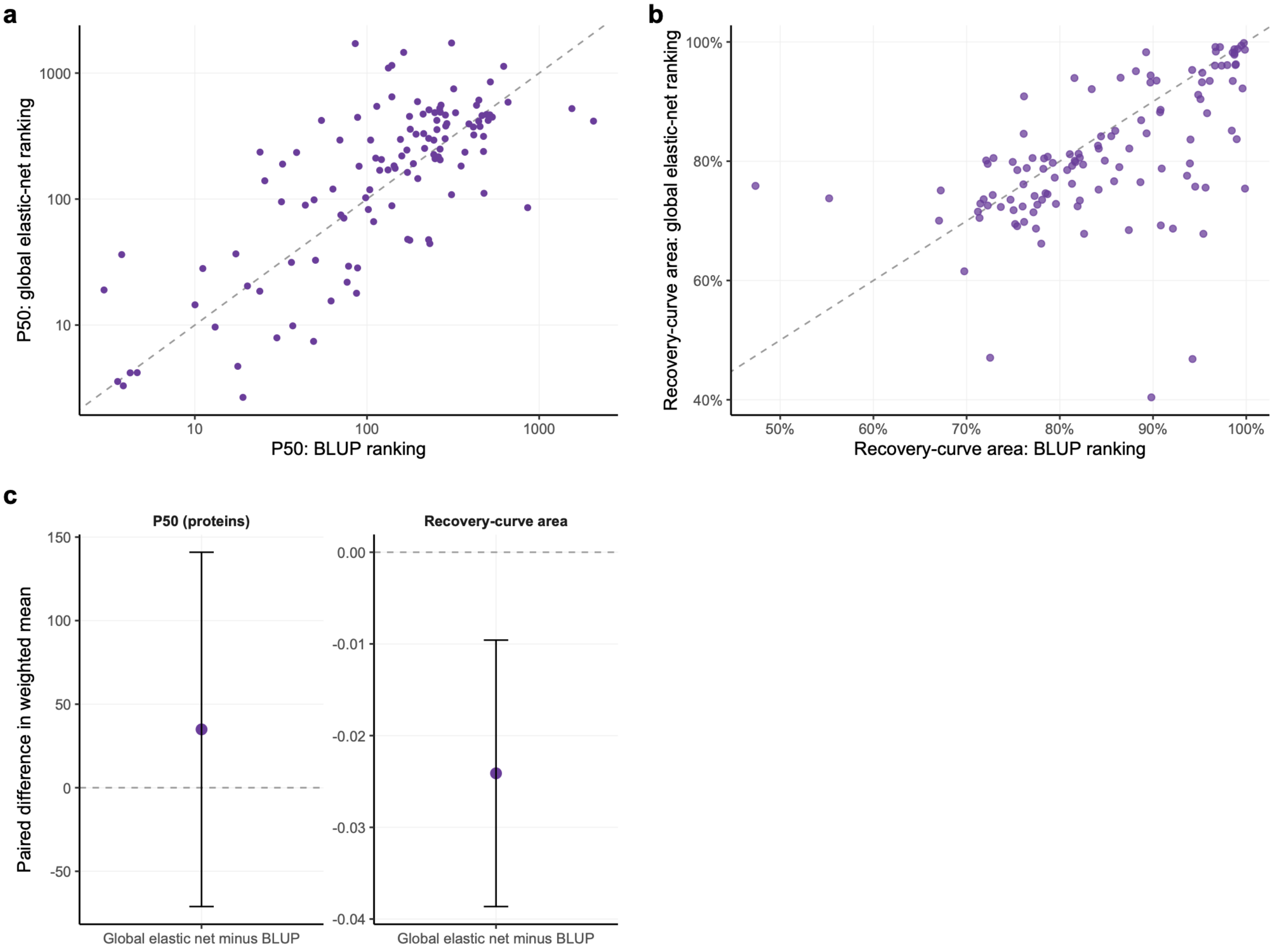


**Supplementary Figure 9 | Localization using BLUP and global elastic-net protein rankings**

**a,** $P_{50}$ obtained using BLUP versus global elastic-net rankings. Both axes are logarithmic.

**b,** Area under the localization recovery curve, integrated over the fraction of measured proteins included, for the two ranking methods. This is the area under a proteomic-recovery curve, not a disease-prediction ROC AUC.

**c,** Global elastic net minus BLUP differences in incident-case-weighted mean $P_{50}$ and recovery-curve area. Error bars show ±1.96 bootstrap standard errors. The same five held-out folds are resampled jointly across methods and diseases in 1,000 conditional bootstrap draws. Rankings, held-out fits and calibration denominators remain fixed.

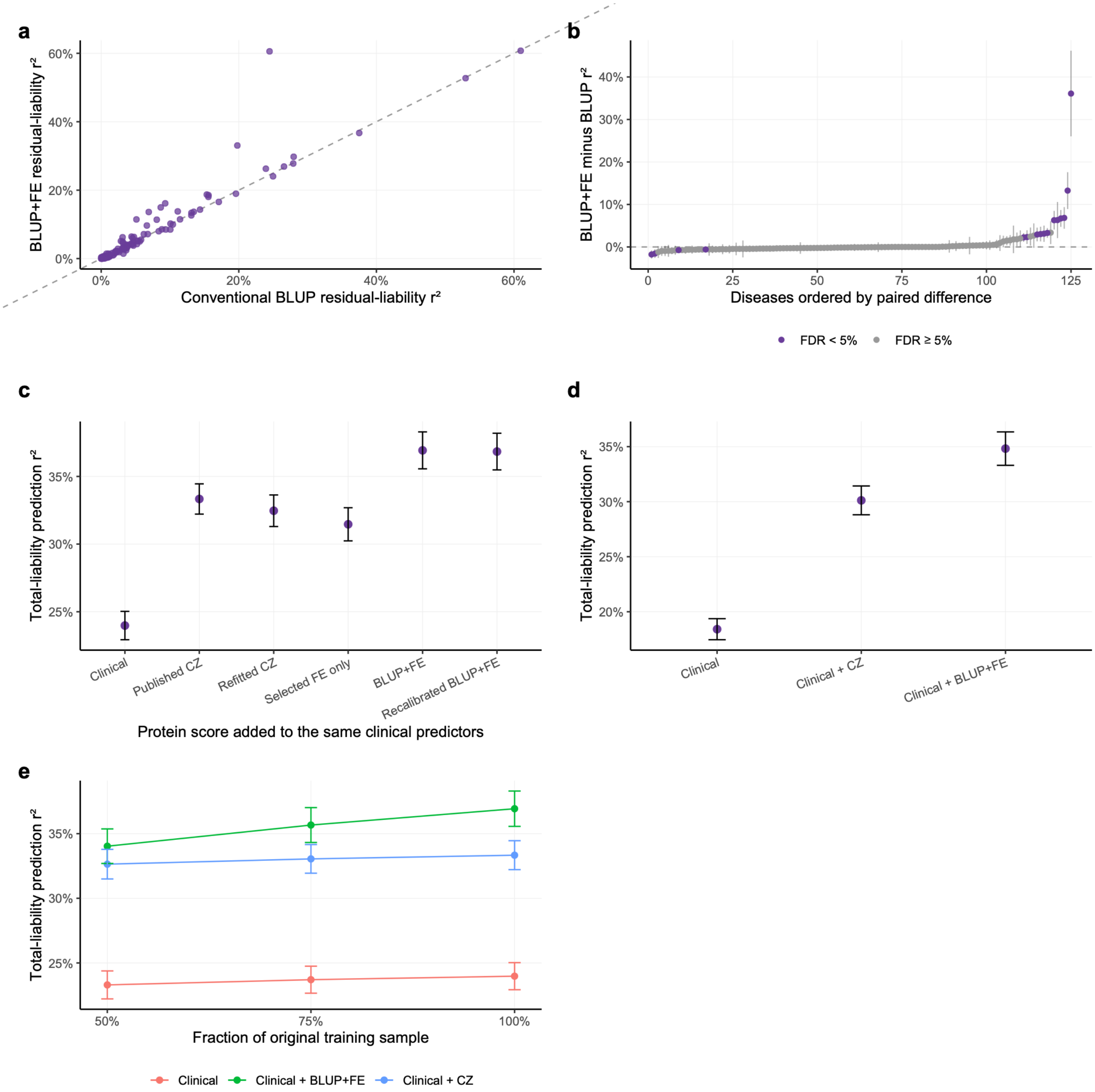


**Supplementary Figure 10 | Prediction sensitivities and comparisons with sparse protein models**

**a,** Protein-only residual-liability prediction $r^2$ for conventional BLUP versus BLUP+FE across 125 diseases.

**b,** Paired BLUP+FE minus BLUP differences, ordered by the point difference. Lines show ±1.96 participant-jackknife standard errors; colors indicate whether the disease-level comparison passes Benjamini–Hochberg FDR<5% across 125 tests.

**c,** Total-liability prediction $r^2$ across the same 26 CZ-matched diseases for clinical predictors alone and after adding published CZ scores, refitted CZ protein sets, independently selected fixed-effect-only protein models, BLUP+FE or recalibrated BLUP+FE. CZ weights are refitted by ridge regression with inner cross-validation; the fixed-effect-only model selects 0, 1, 2, 5, 10 or 20 proteins by inner cross-validation. All models retain the same outer evaluation folds and clinical design. Error bars show ±1.96 participant-jackknife standard errors, conditional on fitted predictors.

**d,** Clinical, clinical+CZ and clinical+BLUP+FE prediction in the medication-free sensitivity. Error bars show ±1.96 participant-jackknife standard errors.

**e,** Prediction at 50%, 75% and 100% of the original outer-training size, with identical held-out participants and the same 26 diseases. Error bars show ±1.96 participant-jackknife standard errors.

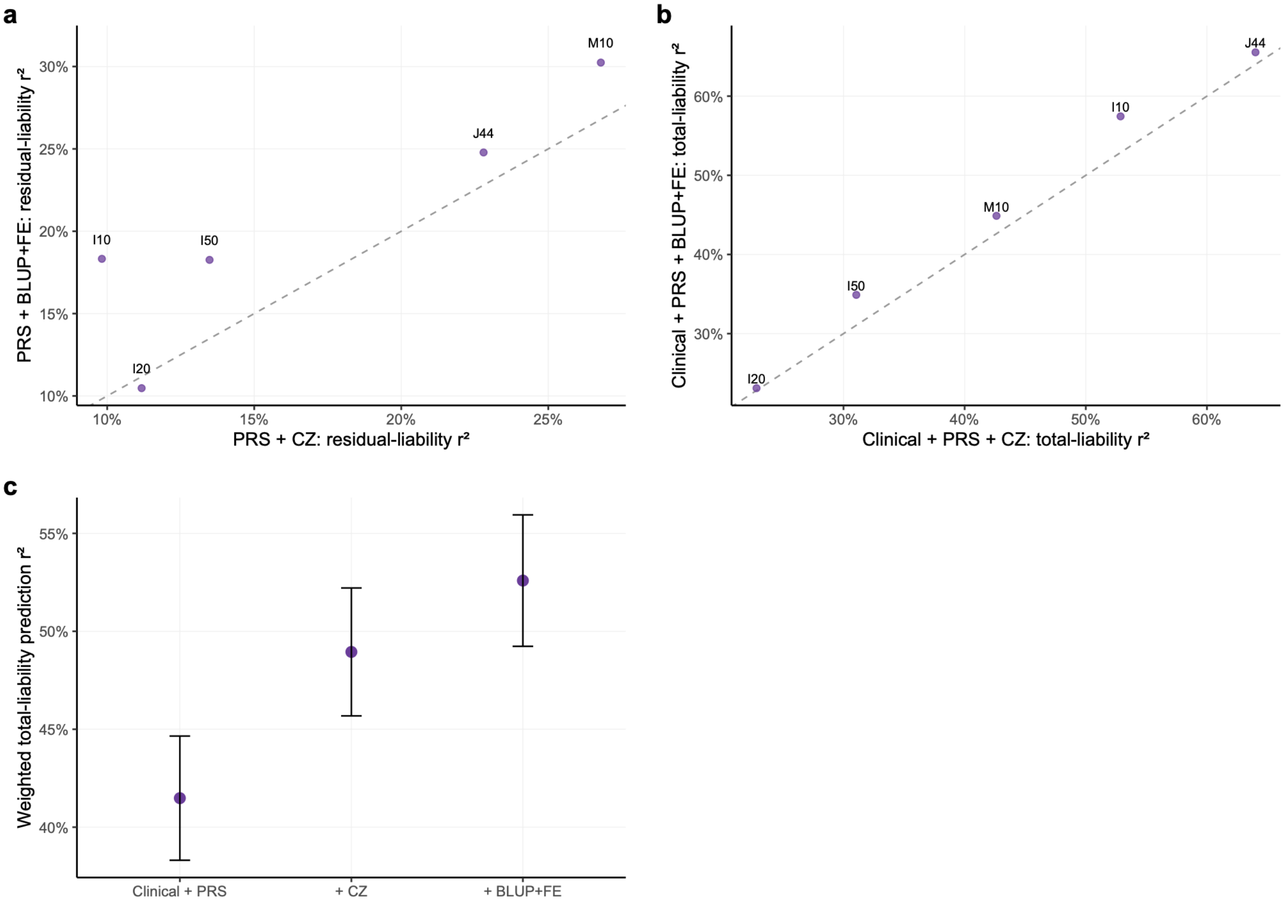


**Supplementary Figure 11 | Combining proteomic predictors with external polygenic risk scores**

**a,** Liability-scale accuracy of PRS+BLUP+FE versus PRS+CZ after adjusting scores and phenotypes for the primary covariates, reported on the residual liability scale.

**b,** Accuracy after combining clinical predictors, PRS and either protein score, reported on the total liability scale using the marginal 0–10-year interval transformation. Each point in **a–b** represents one of hypertension (I10), angina (I20), heart failure (I50), chronic obstructive pulmonary disease (J44) or gout (M10).

**c,** Incident-case-weighted mean total-liability prediction $r^2$ for clinical+PRS alone and after adding CZ or BLUP+FE across these five diseases. Error bars show ±1.96 standard errors from 1,000 shared participant-bootstrap resamples. Incident-case weights and paired comparisons are recomputed within resamples, while fitted scores and liability multipliers remain fixed.

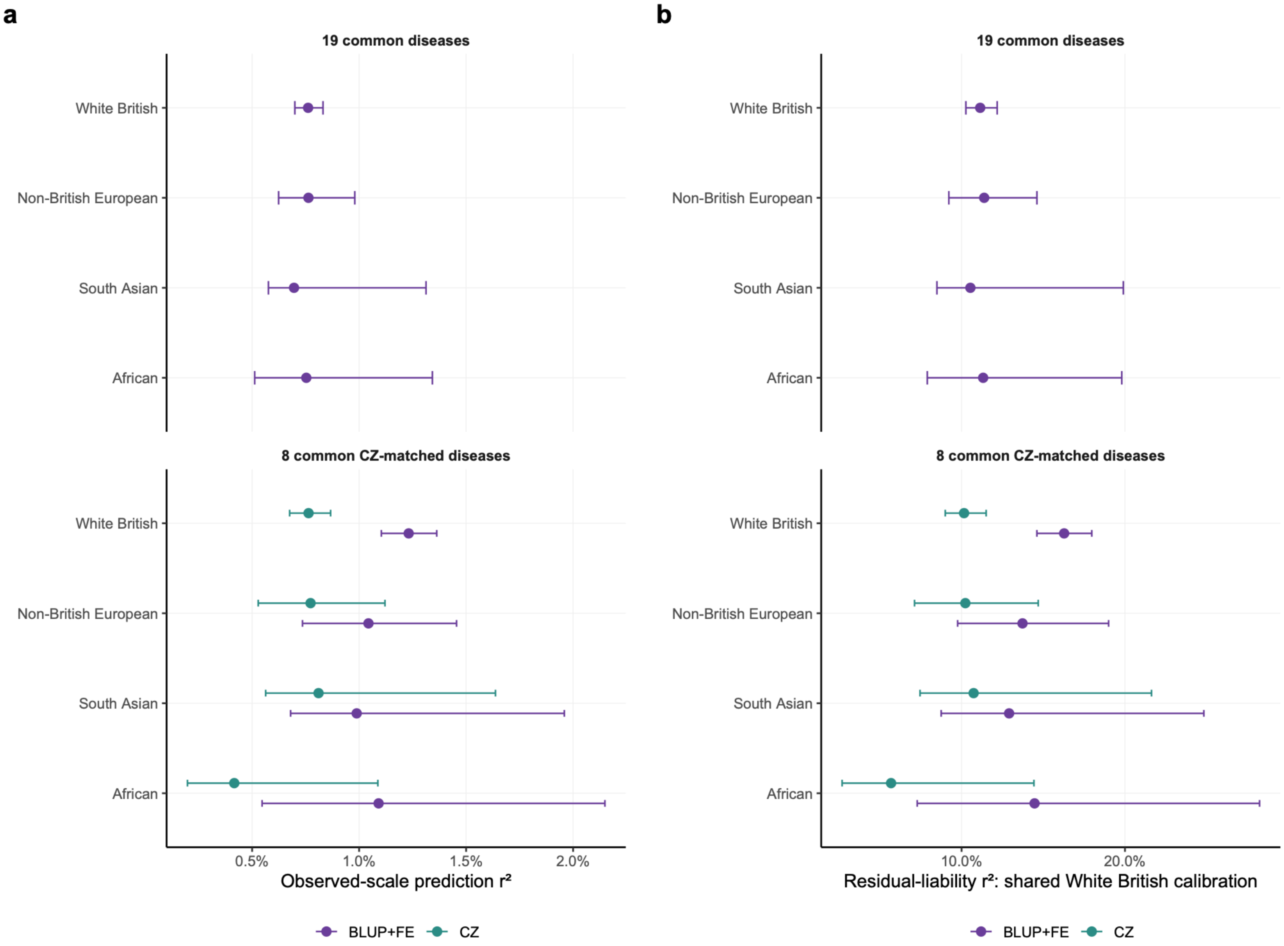


**Supplementary Figure 12 | Transportability of proteomic scores across populations**

**a–b,** Incident-case-weighted prediction $r^2$ on the observed scale (a) and residual liability scale under a shared White British calibration (b). White British-trained BLUP+FE scores are evaluated without retraining in non-British European (N=3,852), South Asian (N=568) and African (N=955) participants and compared with White British out-of-fold predictions (N=31,082). Target BLUP+FE predictions average the five outer-training models.

Within each panel, the upper comparison uses 19 diseases meeting eligibility criteria in all four populations; the lower comparison evaluates BLUP+FE and published CZ scores across the eight eligible common CZ-matched diseases. Eligibility requires at least 20 incident cases, 20 nonincident participants and 100 participants in each population. All populations share the same disease set and disease-specific White British incident-case weights within a comparison.

Error bars are 95% percentile intervals from 1,000 participant-bootstrap draws within each population, shared across diseases and scores. Covariate adjustment is refitted within draws; fitted protein models, disease sets, weights and the complete disease-specific White British liability multiplier remain fixed. The multiplier is applied before averaging and is not re-estimated in the target populations.

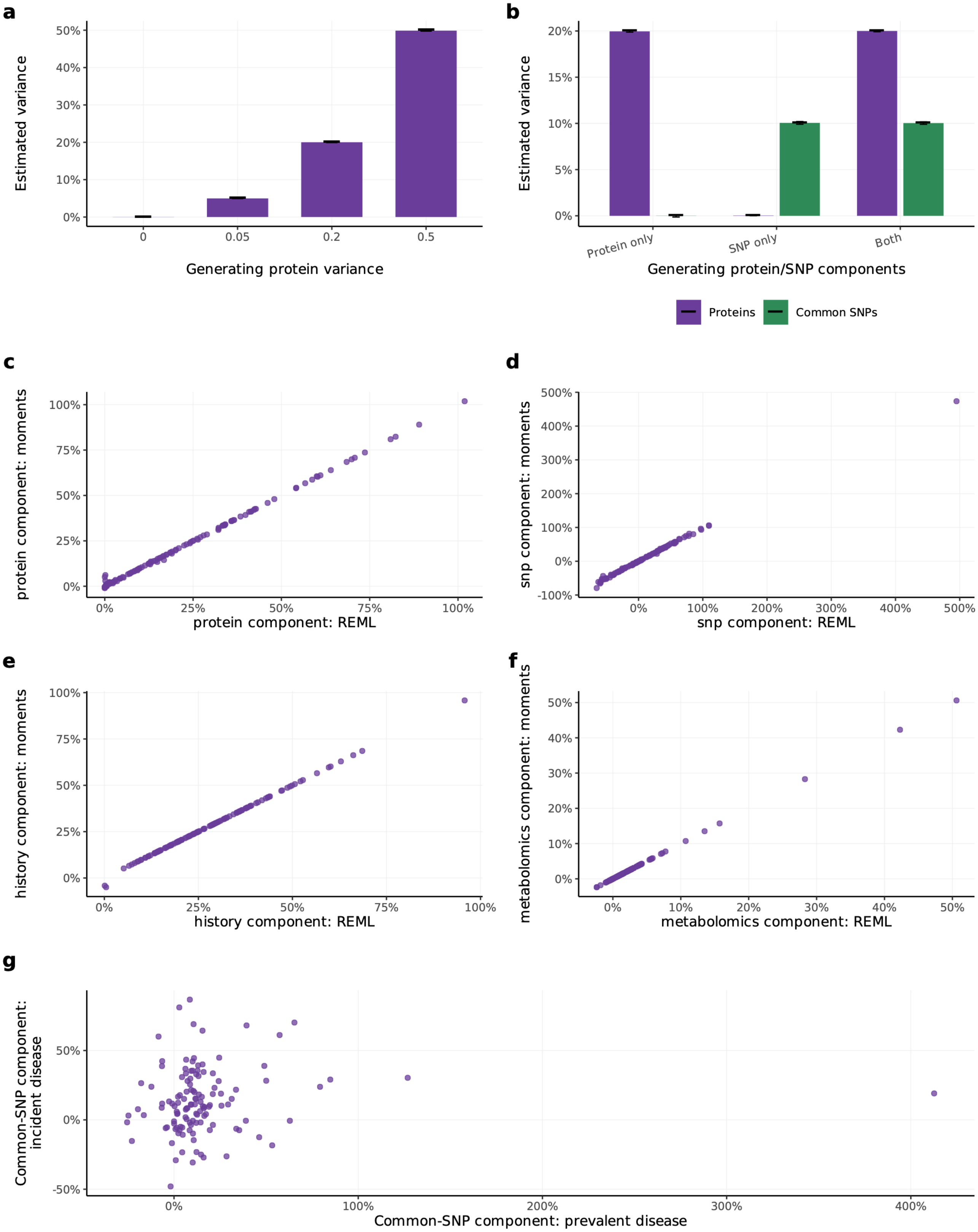


**Supplementary Figure 13 | Validation of method-of-moment variance-component estimation**

**a,** Mean protein-component estimates in Gaussian simulations with generating values 0%, 5%, 20% and 50%.

**b,** Mean protein and common-SNP components in Gaussian two-component simulations. Each setting has 1,000 replicates. Black horizontal marks in **a–b** indicate true values; error bars show ±1.96 Monte Carlo standard errors of the means.

**c–e,** Single-modality covariance-moment versus bivariate REML estimates for proteins (c), common SNPs (d) and baseline disease history (e), across 125 diseases in a matched 14,833-participant cohort.

**f,** Variance associated with 27 metabolomic PCs, evaluated by the two implementations in the same retained cohort. Both implementations use identical fixed-PC coefficients and noise correction, so agreement is expected by construction.

**g,** Common-SNP-associated liability estimates for prevalent versus 0–10-year incident disease across 125 diseases in 31,082 participants. The raw Pearson correlation was $r=0.109$ ($p=0.23$).

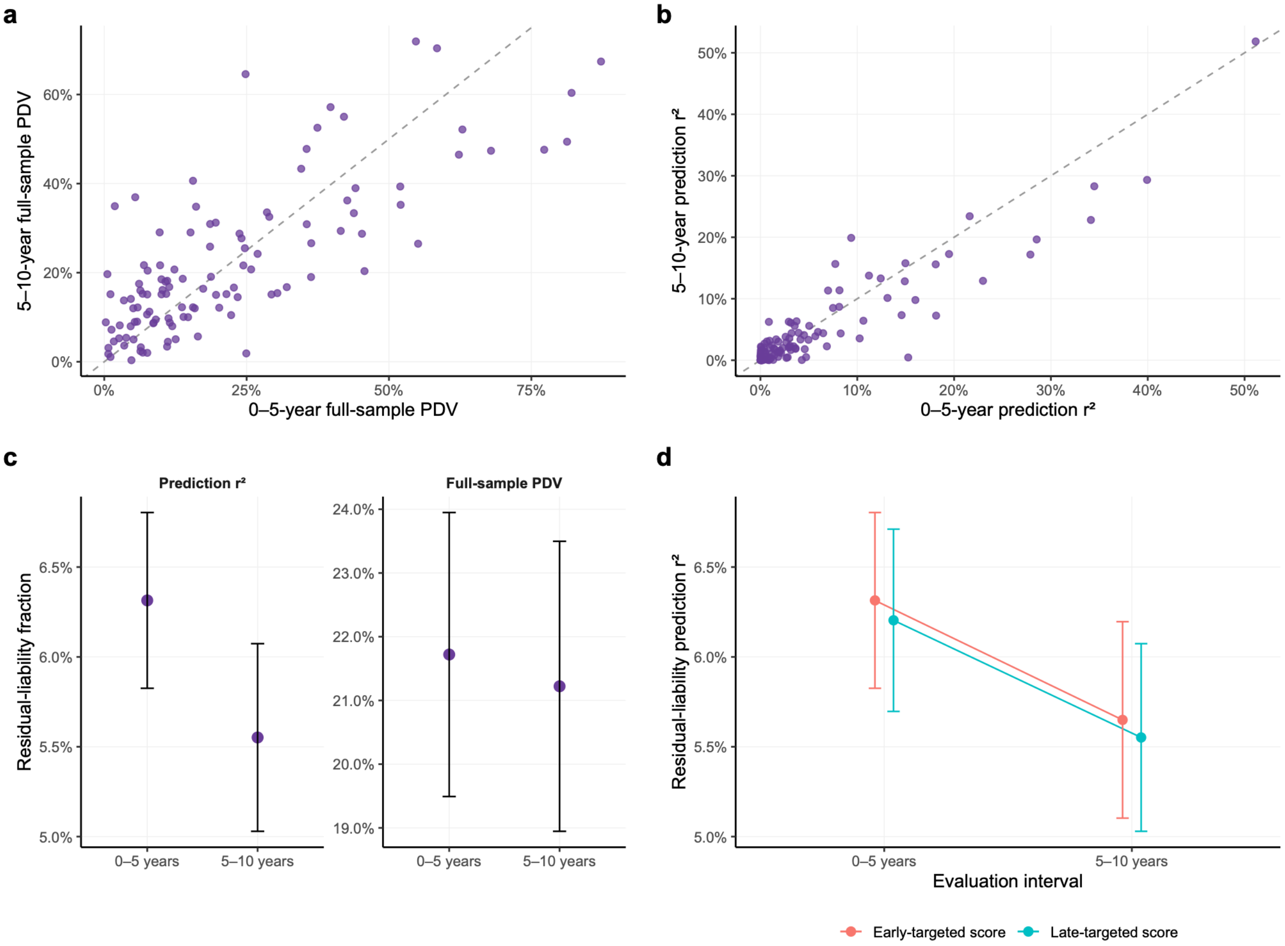


**Supplementary Figure 14 | Prediction and proteomic disease variance across incident intervals**

**a–b,** Disease-level full-sample PDV (a) and out-of-fold BLUP+FE prediction $r^2$ (b) during years 0–5 versus 5–10. The same 114 diseases with valid ascertainment-bias-corrected proteomic correlations are included.

**c,** Incident-case-weighted means of prediction $r^2$ and full-sample PDV in each interval. Both intervals use the same disease set and 0–10-year incident-case weights.

**d,** Cross-interval evaluation of early-targeted and late-targeted BLUP+FE scores against both early and late incident outcomes. Both target-specific scores derive from joint trivariate training models of baseline, early and late disease status, with interval-specific ranking and model selection.

Error bars in **c–d** show ±1.96 participant-jackknife standard errors.
